# Association between high-dose remifentanil exposure and aminotransferase elevation after left hepatic lobe retraction: a retrospective cohort, multicenter database, and hemodynamic modeling study

**DOI:** 10.64898/2026.12.09.26370100

**Authors:** Yutong Shi, Yang Wang, Guiping Xu

## Abstract

**Background:** Mild aminotransferase elevation follows left hepatic lobe retraction, yet injury severity diverges sharply across comparable, normotensive operations. We examined whether lean-body-weight (LBW) remifentanil exposure accounts for pronounced elevation (>80 U/L) and tested a regional arterial steal mechanism.

**Methods:** We analyzed 12,504 noncardiac surgical patients with baseline aminotransferases ≤80 U/L. The cohort comprised 1,506 upper-abdominal operations involving left-lobe retraction, 3,130 cholecystectomies, and 7,868 non-upper-abdominal operations. Multivariable logistic regression jointly evaluated six intraoperative exposures alongside LBW-rate dose-response, vial-interval, and overlap-weighting analyses. Five external databases (MOVER, VitalDB, INSPIRE, SICdb, HiRID), human liver atlases, Mendelian randomization, unbound pharmacokinetics, and pulsatile computational fluid dynamics (CFD) modeling were integrated.

**Results:** Within 72 h, 75.5% exceeded 40 U/L, while 506/1,506 (33.6%) developed elevation >80 U/L. Remifentanil was the sole anesthetic associated with >80 U/L (adjusted odds ratio [aOR] 2.29 per natural-log mg, *P* = 0.0001). Each 0.1 μg/kg/min LBW increase raised elevation odds (aOR 1.15, *P* = 0.0060), unlike comparators (*P*_interaction_ = 0.017). Local medians (0.362 μg/kg/min) nearly doubled US and Korean values. Elevation >80 U/L accompanied higher 7-day intensive care unit (ICU) admission (74.9% vs. 62.1%, aOR 1.82, *P* = 0.0003). Arterial smooth muscle expressed *CACNA1C* and *ADRA1A* with negligible *OPRM1*. In CFD models, remifentanil reduced compressed left hepatic flow by 19.9%-29.6%. Norepinephrine raised mean arterial pressure yet reduced left flow by 23.1%-45.7%.

**Conclusions:** High LBW remifentanil exposure was associated with pronounced aminotransferase elevation and higher ICU admission, warranting LBW-guided dosing trials.

## Introduction

Mild postoperative aminotransferase elevation is a well-recognized physiological response to mechanical liver retraction during upper-abdominal surgery [1,2]. Rigid retraction of the left lateral hepatic lobe compresses parenchymal microvasculature during proximal gastric and gastroesophageal exposure. Carbon dioxide pneumoperitoneum simultaneously reduces portal venous inflow and impairs hepatic microcirculation [3,4]. Consequently, modest postoperative rises in alanine aminotransferase (ALT) or aspartate aminotransferase (AST) above 40 U/L are widely regarded as routine, self-limiting surgical sequelae.

In routine perioperative practice, however, postoperative enzyme trajectories vary far more widely than mechanical retraction alone would predict. Across upper-abdominal operations involving left-lobe retraction, particularly in patients with obesity or metabolic steatotic liver disease, most patients follow the expected benign course with transient rises remaining within twice the upper reference limit (≤80 U/L). Yet a distinct subset of hemodynamically stable patients undergoing identical procedures of comparable duration still progresses to pronounced hepatocellular injury exceeding twice the upper reference limit (>80 U/L) or even >200 U/L. This progression occurs even in patients maintaining intraoperative mean arterial pressure (MAP) at or above 65 mmHg without vasopressor support, and often prompts closer postoperative intensive care unit (ICU) surveillance. Mechanical retraction alone therefore does not explain why comparable surgical insults remain self-limiting in most patients yet escalate into clinically consequential hepatocellular injury in others.

This unexplained interindividual severity divergence prompted us to investigate whether modifiable intraoperative anesthetic and hemodynamic exposures amplify hepatic vulnerability. Longer operations simultaneously extend mechanical retraction duration and increase cumulative anesthetic doses. Isolating modifiable perioperative drivers therefore required evaluating major intraoperative anesthetic agents and hemodynamic variables jointly while adjusting for surgical duration, procedure category, and baseline ALT. Remifentanil is widely used as a cornerstone analgesic during upper-abdominal surgery because nonspecific blood and tissue esterases hydrolyze it independently of liver function [5]. In patients with obesity, however, total-body-weight dosing habits can silently escalate lean-body-weight (LBW) exposure [6–8]. Remifentanil also lowers systemic vascular resistance and inhibits L-type calcium currents in human arterial smooth muscle [9–12]. Under dual hepatic inflow governed by the hepatic arterial buffer response (HABR) [13], focal left-lobe compression constrains local vasodilatory reserve. Prophylactic norepinephrine can restore systemic arterial pressure while decreasing hepatic arterial blood flow [14].

We designed a three-part translational investigation. First, we jointly evaluated modifiable intraoperative exposures and quantified the association between LBW-normalized remifentanil exposure and pronounced aminotransferase elevation (>80 U/L) in upper-abdominal operations involving left-lobe retraction. We benchmarked this cohort against laparoscopic cholecystectomy, non-upper-abdominal surgery, and five international public databases. Second, we localized candidate vascular drug targets in human liver single-cell, spatial, steatosis, and reperfusion transcriptomic atlases alongside germline cis-expression Mendelian randomization. Third, we integrated unbound human pharmacokinetics with calibrated pulsatile computational fluid dynamics (CFD) modeling. This model tested whether systemic vasodilation and norepinephrine pressor support reduce flow in a compressed left hepatic artery.

## Materials and Methods

### Study design, cohort assembly, and endpoints

This retrospective cohort study analyzed de-identified perioperative records from January 2021 through September 2026. Data originated from the People’s Hospital of Xinjiang Uygur Autonomous Region, a tertiary referral hospital in Urumqi, China. The Medical Ethics Committee of the People’s Hospital of Xinjiang Uygur Autonomous Region approved this retrospective analysis of de-identified clinical records and waived written informed consent. Reporting adhered to the Declaration of Helsinki and the Strengthening the Reporting of Observational Studies in Epidemiology (STROBE) guideline [15].

We retained one index general anesthetic per patient, prioritizing intubated non-endoscopic procedures and earliest start time (Supplementary Table S1). This selection produced 30,183 unique patients. Excluding cardiac (*n* = 1,060) and hepatopancreatobiliary operations (*n* = 834) left 28,289 patients. We then excluded patients lacking a 72-h postoperative liver enzyme measurement (*n* = 13,912) or a preoperative ALT (*n* = 833). We also removed patients with missing covariates (*n* = 19) or cumulative remifentanil of 0 mg or above 15 mg (*n* = 90). Finally, we excluded 931 patients whose baseline ALT or measured AST exceeded 80 U/L. The analytic cohort comprised 12,504 patients (Supplementary Table S1). These included 1,506 upper-abdominal operations involving left-lobe retraction (695 sleeve gastrectomies, 558 laparoscopic gastrectomies, 66 open gastrectomies, and 187 laparoscopic hiatal repairs), 3,130 laparoscopic cholecystectomies, and 7,868 non-upper-abdominal operations.

Baseline aminotransferases were drawn from the latest test within 30 days before anesthesia. The primary endpoint was pronounced new-onset ALT or AST elevation above 80 U/L within 72 h after anesthesia ended. This threshold distinguished clinically significant hepatocellular injury (>2 times the upper reference limit) from expected mild retraction transaminitis. Secondary enzyme endpoints included postoperative ALT or AST above 40 U/L, isolated ALT above 80 U/L, and any value above 200 U/L. Clinical outcomes included postoperative and total hospital stay, 7-day postoperative ICU admission, and ICU duration among admitted patients. At our hospital, 7-day ICU admission includes protocolized overnight high-acuity monitoring for severe obesity and major upper-abdominal operations.

### Exposure quantification and statistical analysis

Cumulative intraoperative drug doses were summed from 60 min before anesthesia start through anesthesia end. We harmonized anesthesia medication records and intraoperative orders, combining 1-mg and 2-mg remifentanil ampoules. Remifentanil was analyzed as cumulative milligrams and as an infusion rate normalized to Janmahasatian LBW (μg/kg/min LBW) [16]. Rates used documented administration start-to-stop timestamps excluding pre-induction monitoring and were available in 1,499 of 1,506 operations with left-lobe retraction.

Primary logistic regression models adjusted for six prespecified baseline and operative covariates. These covariates were age, sex, body mass index (BMI), surgical duration, ln(1 + preoperative ALT), and procedure category. To identify modifiable intraoperative exposures behind injury heterogeneity, we entered six exposures simultaneously into one multivariable model (*n* = 1,484, 498 events). These exposures were remifentanil, propofol, ciprofol, sevoflurane, intraoperative norepinephrine use, and minimum MAP. Drug doses were natural-log transformed (ln[mg] for remifentanil and ln[1 + dose] for co-administered agents) to match log-linear concentration-effect scaling. We compared log_2_ against linear scaling by Akaike information criterion (AIC) and fitted LBW-rate restricted cubic splines at the 10th, 50th, and 90th percentiles.

Sensitivity analyses probed charting error, confounding, and procedural specificity (Supplementary Tables S2 and S3, Supplementary Fig. S1). For exact whole-vial multiples across 1-mg and 2-mg ampoules, we built feasible dose intervals from dual-source records, ampoule size, and recorded infusion rates. Exact decimal-charted doses remained unchanged, and we refitted primary models at interval midpoints and across 500-draw probabilistic bias analyses. We applied overlap propensity-score weighting across all six covariates [17] and computed common-outcome E-values using the square-root risk-ratio approximation [18]. We also evaluated clinician prescribing preference across 64 anesthetists (Supplementary Table S2, Supplementary Fig. S1) and fitted negative-control models in cholecystectomy and non-upper-abdominal surgery. Postoperative outcomes were compared with Mann-Whitney U tests, Fisher exact tests, logistic regression, and HC3-robust linear regression in Python 3.12.13 and R 4.5.3.

### External perioperative and intensive care databases

Five public databases were analyzed separately on their native exposure scales (Supplementary Tables S4 and S8). The Medical Informatics Operating Room Vitals and Events Repository (MOVER) supplied patient-clustered infusion rates [19]. VitalDB supplied cumulative doses and 1-Hz infusion waveforms [20]. INSPIRE supplied target-controlled infusion (TCI) settings after removing cases overlapping VitalDB [21]. The Salzburg Intensive Care database (SICdb) supplied continuous ICU remifentanil infusions [22]. In cleaned High Time-Resolution ICU Dataset (HiRID) records [23], we compared remifentanil-only against fentanyl-only infusions after removing invalid entries and charting outliers. HiRID models adjusted for age, sex, baseline ALT, norepinephrine dose, hypotension burden, infusion duration, and lactate. External surgical datasets retained some patients with elevated baseline enzymes.

### Human liver transcriptomics and Mendelian randomization

We analyzed donor-level raw counts from two human liver atlases (Supplementary Table S6). The Healthy Human Liver Cell Atlas (HLiCA, Human Cell Atlas Liver Bionetwork and CZ CELLxGENE public release) provided 346,176 cells and nuclei across 108 healthy donors. Visium spatial sections (GSE192741) provided 4,333 spots across four donors [24]. Donor lineages required at least 20 cells, and percentages represent medians across eligible donors. Candidate vascular targets were *OPRM1*, *CACNA1C*, *ADRA1A*, *KLF2*, *NOS3*, *ENTPD1*, *NT5E*, and *ADA*, encoding the μ-opioid receptor, L-type calcium channel, α_1A_-adrenoceptor, and endothelial adenosine regulators. Steatosis and allograft reperfusion cohorts (GSE126848, GSE289173, and GSE151648) used donor-level edgeR quasi-likelihood models [25–27]. Thirty germline cis-expression Mendelian randomization analyses paired GTEx v8 and OneK1K instruments with ALT, nonalcoholic fatty liver disease, and acute kidney injury (Supplementary Table S6).

### Target-informed pharmacokinetics and hepatic arterial CFD modeling

Human vascular target localization guided our pharmacokinetic and arterial hemodynamic simulations (Supplementary Tables S5, S7, and S9). Using the Eleveld remifentanil pharmacokinetic model (2017) with an unbound fraction of 0.30 [5,8], we estimated free concentrations for local median and 90th-percentile regimens. These estimates were compared directly against published human mesenteric arterial smooth-muscle Ca_V_1.2 patch-clamp inhibition measurements [11].

We coupled a pulsatile three-dimensional CFD bifurcation model to a closed-loop lumped circulatory network. The geometry represented an idealized planar 90-degree hepatic arterial Y-junction (proper 2.93 mm, left hepatic artery [LHA] 2.35 mm, right hepatic artery [RHA] 2.92 mm). A graphics processing unit lattice Boltzmann solver (D3Q19, regularized collision, Bouzidi walls, Smagorinsky constant 0.14) resolved branch flows. Focal left-branch luminal area loss *S* represented retraction, while left-lobe reserve *r* from 0 to 1 governed remaining distal dilation capacity. Baseline flows anchored human measurements [14], HABR gain matched human portal occlusion [28], and the lumped circuit matched SimVascular svZeroDSolver v3.2 within 0.301% [29].

In a rigid vessel segment, resistance *R* follows the Hagen-Poiseuille relation, parallel LHA and RHA branches share one driving pressure, and fractional resistance reduction *d* scales vessel diameter as follows:

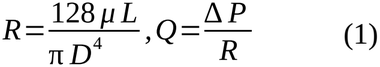

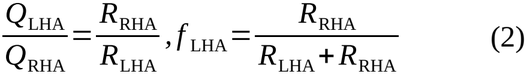

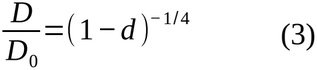

Here, *μ* is blood viscosity, *L* is vessel length, *D* is diameter, *Q* is flow, and *f*_LHA_ is the left-branch flow fraction. Resistance drops of 10%, 20%, and 30% correspond to diameter increases of 2.7%, 5.7%, and 9.3%, spanning published human arterial vasodilation data [9,10]. Across reserve states, we compared systemic and right-lobe vasodilation plus norepinephrine against controls matched for cardiac output and MAP by systemic resistance alone. Analytical Poiseuille error was 0.53%, and the finest-grid convergence index across 3,038,108 nodes was 0.17%. On held-out T3 validation, the coupled model matched live human norepinephrine hepatic arterial flow within 1.4% (259.1 vs. 255.6 mL/min assuming 1.8 m^2^ body surface area, Supplementary Tables S7 and S9) [14].

## Results

### Injury severity heterogeneity and joint intraoperative exposure evaluation

Of 30,183 index surgical records, 12,504 met all eligibility criteria (Supplementary Table S1). These included 1,506 upper-abdominal operations involving left-lobe retraction: 695 sleeve gastrectomies, 558 laparoscopic gastrectomies, 66 open gastrectomies, and 187 laparoscopic hiatal repairs. Before baseline exclusion, postoperative liver enzyme tests were obtained in 1,656 of 1,919 remifentanil-exposed operations with left-lobe retraction (86.3%). Among the 1,506 analytic patients, 1,137 (75.5%) exceeded 40 U/L, including 852 of 1,213 (70.2%) with baseline values ≤40 U/L. Pronounced new-onset elevation above 80 U/L developed in 506 patients (33.6%), and 97 (6.4%) exceeded 200 U/L. Minimum MAP fell below 65 mmHg in 554 of 1,484 measured patients. However, among 506 normotensive patients maintaining minimum MAP ≥65 mmHg without norepinephrine support, 140 (27.7%) still developed pronounced elevation above 80 U/L (Supplementary Table S3).

In the joint multivariable exposure model, remifentanil was the sole anesthetic associated with pronounced elevation (Fig. 1). This model adjusted for surgical duration and procedure category across 1,484 patients (498 events). Each natural-log milligram increase in remifentanil carried an adjusted odds ratio (aOR) of 2.29 (95% confidence interval [CI] 1.50-3.50, *P* = 0.0001). The natural-log LBW-rate scale showed a concordant association (aOR 1.92, 95% CI 1.27-2.89, *P* = 0.0020). Propofol showed no association (aOR 1.03, 95% CI 0.96-1.09). Ciprofol, sevoflurane, and binary norepinephrine use were also null (all *P* > 0.36). Higher minimum MAP was modestly protective (aOR 0.987 per mmHg, 95% CI 0.976-0.997, *P* = 0.015). Among 1,255 propofol-exposed patients (≥200 mg), crude risk differences above versus at or below stratum medians rose monotonically across surgical-duration quartiles for remifentanil LBW rate, from 4.4 to 13.5 percentage points (Fig. 2b, Supplementary Table S3). Cumulative remifentanil differences ranged from 3.0 to 17.9 percentage points, whereas propofol differences ranged from −9.4 to 4.9 percentage points. The remifentanil-by-norepinephrine interaction was imprecise (*P* = 0.237).

**Fig. 1.**
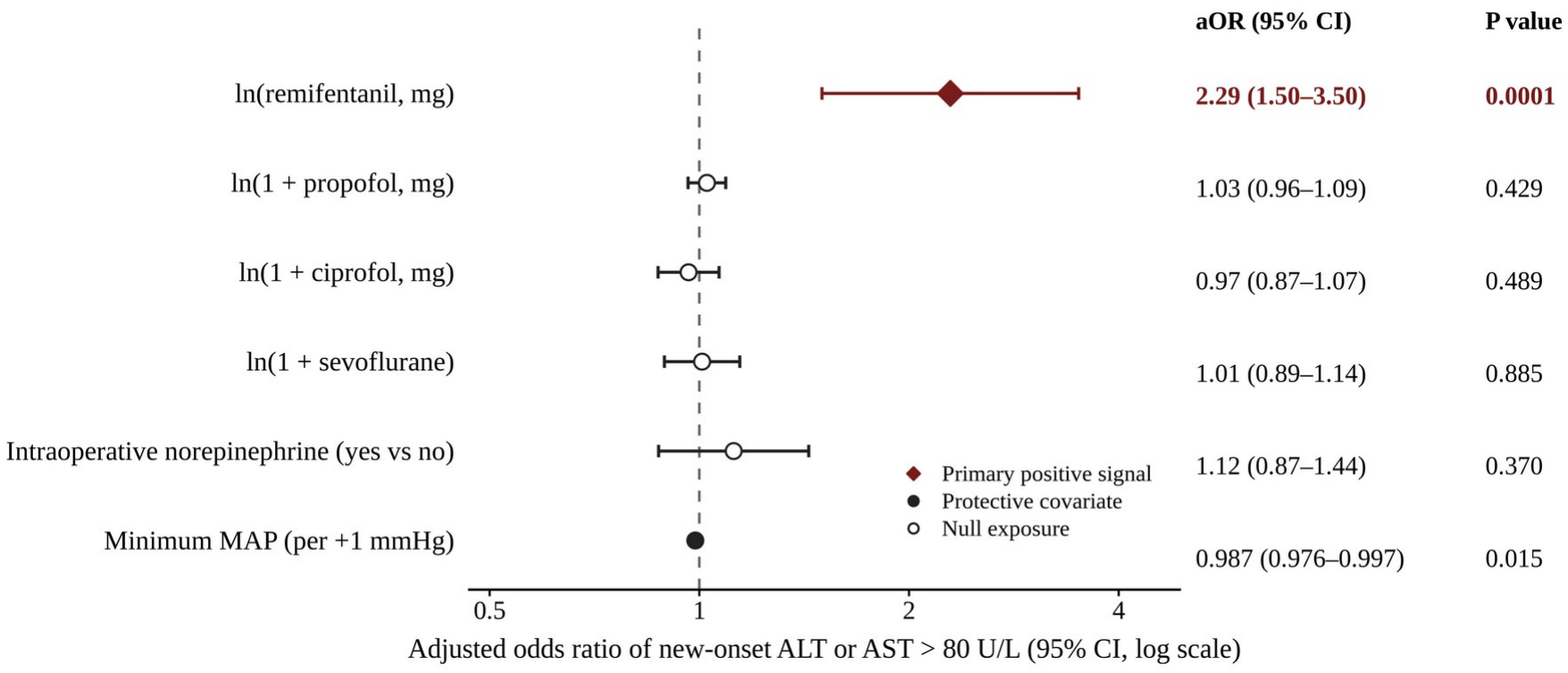
Joint multivariable evaluation of modifiable intraoperative anesthetic and hemodynamic exposures associated with pronounced postoperative alanine aminotransferase (ALT) or aspartate aminotransferase (AST) elevation (>80 U/L) within 72 h after anesthesia ended among 1,484 patients undergoing upper-abdominal surgery with left hepatic lobe retraction (498 events). Points denote adjusted odds ratios (aORs) and horizontal bars denote 95% confidence intervals (CIs) on a logarithmic axis from one multivariable logistic regression model adjusted for age, sex, body mass index, surgical duration, log-transformed preoperative ALT, and procedure category. Drug doses were natural-log transformed; norepinephrine exposure is binary (yes vs. no), and minimum mean arterial pressure (MAP) is modeled per 1 mmHg increase. Dark red diamond indicates primary positive signal, filled black circle indicates protective covariate, and open circles indicate null exposures.

**Fig. 2.**
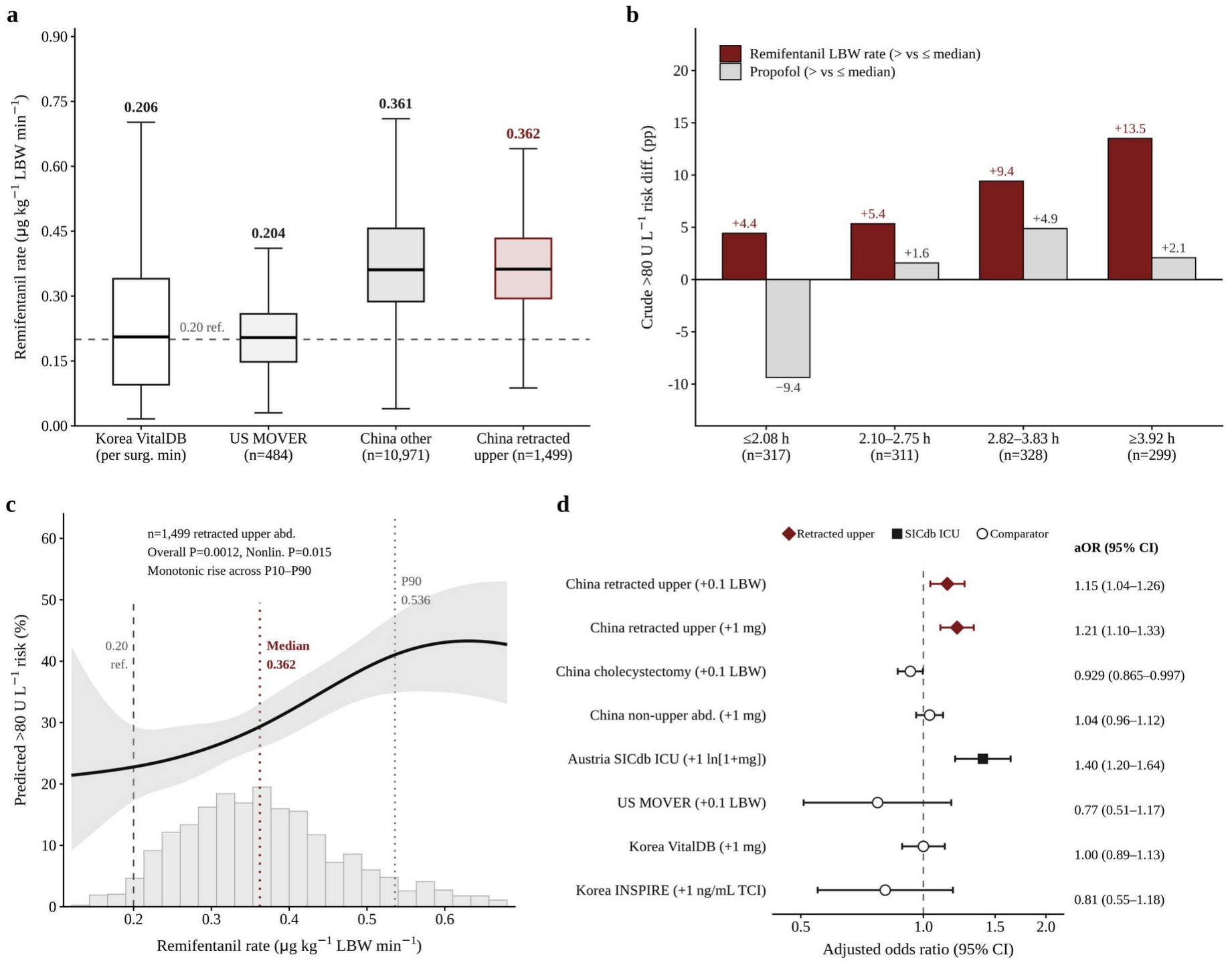
Lean-body-weight (LBW)-normalized remifentanil exposure and cohort-specific aminotransferase outcomes across surgical comparators and external databases. (a) Box-and-whisker plots (median, interquartile range, and whiskers) of LBW-normalized remifentanil exposure against a 0.20 μg/kg/min reference line across Korea VitalDB (per surgical minute, *n* = 586 patients), US MOVER (484 operations in 305 patients), China non-retracted comparators (*n* = 10,971 patients), and China upper-abdominal operations involving left-lobe retraction (*n* = 1,499 patients). (b) Crude risk differences (percentage points [pp]) for new-onset elevation >80 U/L comparing exposure above versus at or below stratum-specific medians for remifentanil LBW rate (dark red bars) and propofol (gray bars) across surgical-duration quartiles among 1,255 propofol-exposed patients undergoing upper-abdominal surgery with left-lobe retraction. (c) Adjusted restricted cubic spline (solid curve with shaded 95% CI band) across LBW infusion rates in 1,499 patients (histogram displays 1,455 patients within 0.12-0.68 μg/kg/min; overall *P* = 0.0012, nonlinearity *P* = 0.015; dashed lines mark 0.20 reference, median 0.362, and 90th percentile 0.536 μg/kg/min). (d) Adjusted odds ratios (aORs) with 95% CIs across local surgical cohorts, external surgical datasets (threshold exceedance >80 U/L), and Austria SICdb intensive care stays (new ALT >80 U/L; dark red diamonds indicate retracted upper abdomen, black square indicates SICdb ICU, open circles indicate comparators). ALT: alanine aminotransferase, CI: confidence interval, ICU: intensive care unit, TCI: target-controlled infusion.

### LBW dose-response relationship and cross-national exposure gap

Higher remifentanil exposure showed a monotonic dose-response with pronounced aminotransferase elevation (Table 1, Supplementary Table S3). Complete infusion timestamps were available in 1,499 patients, where each 0.1 μg/kg/min LBW-rate increase carried an aOR of 1.15 (95% CI 1.04-1.26, *P* = 0.0060). Substituting recorded infusion duration for surgical duration increased this aOR to 1.18 (95% CI 1.07-1.30, *P* = 0.0012). On the log_2_ scale, each doubling of LBW rate carried an aOR of 1.59 (95% CI 1.20-2.10, ΔAIC = −3.04). Cumulative dose carried an aOR of 1.21 per milligram across all 1,506 patients (95% CI 1.10-1.33, *P* < 0.0001). Whole-vial interval-midpoint refitting preserved the LBW-rate estimate (aOR 1.15, 95% CI 1.04-1.28, *P* = 0.0076). Probabilistic bias analyses and clinician-preference models gave concordant results (Supplementary Tables S2 and S3, Supplementary Fig. S1).

**Table 1.** Cohorts, Remifentanil Exposure, and Cohort-Specific Aminotransferase Outcomes.

| **Cohort** | **Descriptive / model *n*** | **Median exposure or model scale** | **Endpoint >80 U/L** | **Adjusted OR (95% CI)** |
|---|---|---|---|---|
| China upper abdomen with left-lobe retraction | 1,506 / 1,499 | 0.362 [0.295-0.433] | 33.6% | 1.145 (1.040-1.262) |
| China laparoscopic cholecystectomy | 3,130 / 3,119 | 0.389 [0.304-0.505] | 15.5% | 0.929 (0.865-0.997) |
| China non-upper-abdominal surgery | 7,868 / 7,852 | 0.352 [0.282-0.440] | 6.2% | 0.918 (0.839-1.004) |
| US MOVER | 484 / 445 | 0.204 [0.148-0.259] | 19.0% | 0.772 (0.508-1.171) |
| Korea VitalDB | 586 / 586 | 0.206 [0.095-0.340] | 16.9% | 1.000 (0.887-1.129) |
| Korea INSPIRE | 206 / 205 | Mean TCI setting | 38.3% | 0.806 (0.550-1.182) |
| Austria SICdb, intensive care | 1,311 / 1,311 | Log cumulative dose | 21.4% | 1.400 (1.197-1.638) |
| Switzerland HiRID, intensive care | 1,087 / 250 | Remifentanil vs. fentanyl | 56/250 (22.4%) | 3.087 (1.006-9.470) |

ALT: alanine aminotransferase, AST: aspartate aminotransferase, CI: confidence interval, LBW: lean body weight, OR: odds ratio, TCI: target-controlled infusion. Upper-abdominal operations with left-lobe retraction comprised sleeve gastrectomy (*n* = 695), laparoscopic gastrectomy (*n* = 558), open gastrectomy (*n* = 66), and laparoscopic hiatal repair (*n* = 187). Numeric medians are reported in μg/kg/min LBW [interquartile range]. Chinese cohorts used recorded administration start-to-stop duration (*n* = 1,499, 3,119, and 7,852 with valid timestamps); Korea VitalDB used surgical duration; US MOVER used recorded infusion rates (484 operations in 305 patients descriptively; 445 operations in 300 patients in the model). Adjusted ORs in Chinese cohorts and MOVER are per 0.1 μg/kg/min LBW (cumulative per 1 mg ORs: 1.210 [1.101-1.330], 0.960 [0.825-1.117], and 1.036 [0.960-1.118]); VitalDB is per 1 mg; INSPIRE is per 1 ng/mL TCI; SICdb is per unit of ln(1 + mg). Endpoint >80 U/L reports local new-onset ALT or AST >80 U/L, external surgical threshold exceedance >80 U/L regardless of baseline elevation, SICdb new ALT >80 U/L, and HiRID model-sample new ALT >80 U/L (56/250 [22.4%]; full estimates in Supplementary Table S8).

This positive association was specific to operations involving left-lobe retraction. Laparoscopic cholecystectomy showed no positive association (LBW-rate aOR 0.93, 95% CI 0.86-1.00, *n* = 3,119). Non-upper-abdominal surgery was similarly null (aOR 0.92, 95% CI 0.84-1.00, *n* = 7,852). Formal testing confirmed a significant retraction-by-exposure interaction on both LBW rate (*P* = 0.017) and cumulative dose (*P* < 0.0001, Table 1, Fig. 2d). In an exploratory non-upper-abdominal subgroup with BMI ≥30 kg/m^2^ (*n* = 1,322, 84 events), cumulative remifentanil showed a positive association (aOR 1.25, 95% CI 1.04-1.50, *P* = 0.020). Adjusted restricted cubic splines rose monotonically across the 10th to 90th LBW-rate percentiles (overall *P* = 0.0012, nonlinearity *P* = 0.015, Fig. 2c). Above versus at or below the 0.362 μg/kg/min median, overlap-weighted risks were 38.1% and 27.6%. The corresponding overlap-weighted aOR was 1.61 (95% CI 1.16-2.26, *P* = 0.0050), with maximum standardized mean difference below 0.001.

Cross-national benchmarking demonstrated a substantial exposure gap. In our local upper-abdominal cohort undergoing left-lobe retraction, median total body weight was 95.0 kg and estimated LBW was 53.8 kg. Median recorded remifentanil infusion duration was 185.0 min. The median LBW-normalized infusion rate reached 0.362 μg/kg/min, nearly 1.8-fold higher than the US MOVER median (0.204 μg/kg/min) and the Korean VitalDB surgical-minute median (0.206 μg/kg/min, Table 1, Fig. 2a).

### External cohorts and postoperative clinical outcomes

External intensive care cohorts showed directionally consistent associations with new-onset ALT elevation (Table 1, Supplementary Tables S4 and S8). In SICdb, cumulative remifentanil was associated with new-onset ALT above 80 U/L (aOR 1.40 per ln[1 + mg], 95% CI 1.20-1.64), driven by infusion duration. After excluding hepatobiliary surgery (*n* = 1,280 stays), this association was null below BMI 25 kg/m^2^ (*P* = 0.70). It peaked at BMI 25-30 kg/m^2^ (aOR 2.10, *P* < 0.0001) and remained positive at BMI ≥30 kg/m^2^ (aOR 1.38, *P* = 0.058). During concomitant norepinephrine infusion (*n* = 1,115), the LBW-normalized rate itself predicted new ALT elevation (aOR 1.32 per 0.1 μg/kg/min, *P* = 0.027). In cleaned HiRID, remifentanil versus fentanyl carried higher ALT elevation odds in the fully adjusted stop-anchored model (aOR 3.09, 95% CI 1.01-9.47, *P* = 0.049). The baseline-adjusted estimate crossed unity (aOR 1.03, 95% CI 0.39-2.69). The overlap-weighted interval also crossed unity (aOR 2.14, 95% CI 0.42-10.85, Supplementary Table S8).

External operating room databases rarely paired left-lobe retraction with high LBW-normalized remifentanil. Primary surgical models in MOVER, VitalDB, and INSPIRE were null (Table 1, Supplementary Table S4). Across 469 VitalDB laparoscopic and robotic upper-abdominal operations, 1-Hz Orchestra waveforms showed conservative dosing (median 0.113 μg/kg/min LBW, only 1.5% reaching 0.362 μg/kg/min, all *P* > 0.41). Cleaned MOVER records included only 1 of 40 operations with left-lobe retraction receiving remifentanil. In independent INSPIRE laparoscopic gastric operations (*n* = 1,238, 112 with TCI at median target 1.47 ng/mL), recorded TCI remifentanil showed a positive directional trend (aOR 1.57, 95% CI 0.97-2.55, *P* = 0.066). Across SICdb, MOVER, and INSPIRE, aminotransferase elevation above 80 U/L independently accompanied acute kidney injury, in-hospital mortality, and renal replacement therapy in SICdb (all *P* ≤ 0.0035, Supplementary Table S4).

Pronounced elevation above 80 U/L independently accompanied higher 7-day ICU admission in our local cohort (Table 2). Adjusted postoperative hospital stay did not differ significantly (+0.11 days, 95% CI −0.20 to +0.42, *P* = 0.498), with a median of 4.0 days in both groups. Total hospital stay was longer with elevation (11.0 vs. 10.0 days, adjusted difference +0.59 days, *P* = 0.044), alongside longer preoperative stay (7.0 vs. 6.0 days, +0.51 days, *P* = 0.041). Postoperative 7-day ICU admission was substantially higher with pronounced elevation: 379 of 506 (74.9%) versus 621 of 1,000 (62.1%, Fisher *P* = 6.4 × 10^−7^). The adjusted ICU odds ratio was 1.82 (95% CI 1.32-2.50, *P* = 0.0003). This association persisted after adding American Society of Anesthesiologists (ASA) physical status, norepinephrine, and minimum MAP (aOR 1.74, 95% CI 1.25-2.42, *P* = 0.0010). ICU stay among admitted patients remained similar (0.77 vs. 0.76 days, *P* = 0.203).

**Table 2.** Postoperative Clinical Outcomes by Pronounced New-Onset Aminotransferase Elevation Among 1,506 Patients Undergoing Upper-Abdominal Surgery with Left Hepatic Lobe Retraction.

| **Outcome** | **No elevation (*n* = 1,000)** | **Elevation >80 U/L (*n* = 506)** | **Unadjusted *P*** | **Adjusted difference or OR (95% CI); *P*** |
|---|---|---|---|---|
| Postoperative stay (days) | 4.0 (3.0-7.0) | 4.0 (3.0-7.0) | 0.037 | +0.11 (−0.20 to +0.42); *P* = 0.498 |
| Total hospital stay (days) | 10.0 (8.0-15.0) | 11.0 (9.0-16.0) | <0.001 | +0.59 (0.01 to 1.16); *P* = 0.044 |
| Preoperative stay (days) | 6.0 (5.0-8.0) | 7.0 (5.0-9.0) | <0.001 | +0.51 (0.02 to 0.99); *P* = 0.041 |
| Postoperative 7-day ICU admission, *n* (%) | 621 (62.1) | 379 (74.9) | <0.001 | aOR 1.82 (1.32-2.50); *P* = 0.0003 |
| ICU stay in admitted patients (days) | 0.76 (0.65-0.86) | 0.77 (0.66-0.87) | 0.203 | Not estimated |

ALT: alanine aminotransferase, aOR: adjusted odds ratio, ASA: American Society of Anesthesiologists, CI: confidence interval, ICU: intensive care unit, MAP: mean arterial pressure, OR: odds ratio. Values are median (interquartile range) unless indicated otherwise. Preoperative stay equals total hospital stay minus postoperative stay. ICU duration covers the 621 and 379 admitted patients. Unadjusted comparisons used the Mann-Whitney U test and Fisher exact test (ICU admission *P* = 6.4 × 10<sup>−7</sup>). Adjusted stay differences used HC3-robust linear regression and adjusted ICU admission used logistic regression, both controlling for age, sex, body mass index, surgical duration, ln(1 + preoperative ALT), and procedure category (ICU association persisted after adding ASA physical status, intraoperative norepinephrine, and minimum MAP: aOR 1.74, 95% CI 1.25-2.42; *P* = 0.0010).

### Human liver vascular target localization and pulsatile flow modeling

Human liver atlases localized calcium-channel and adrenergic targets rather than μ-opioid receptors in arterial smooth muscle (Fig. 3, Supplementary Table S6). Across 346,176 cells and nuclei from 108 healthy HLiCA donors, median donor *OPRM1* detection in vascular smooth muscle cells (VSMCs) was 0.09%. Zero of 4,333 Visium spots expressed *OPRM1*. Conversely, all 25 eligible VSMC donors expressed *CACNA1C* (median 39.5%) and *ADRA1A* (median 50.3%), with 21.7% median same-cell co-detection. Excluding two donors overlapping HLiCA gave a 27.8-fold portal-to-central spatial enrichment ratio for *CACNA1C*. Bulk liver and single-nucleus endothelial *KLF2* and *NOS3* shifts diverged across steatosis and reperfusion datasets. All 30 germline cis-expression Mendelian randomization confidence intervals crossed the null (unadjusted *P* = 0.226-0.963).

**Fig. 3.**
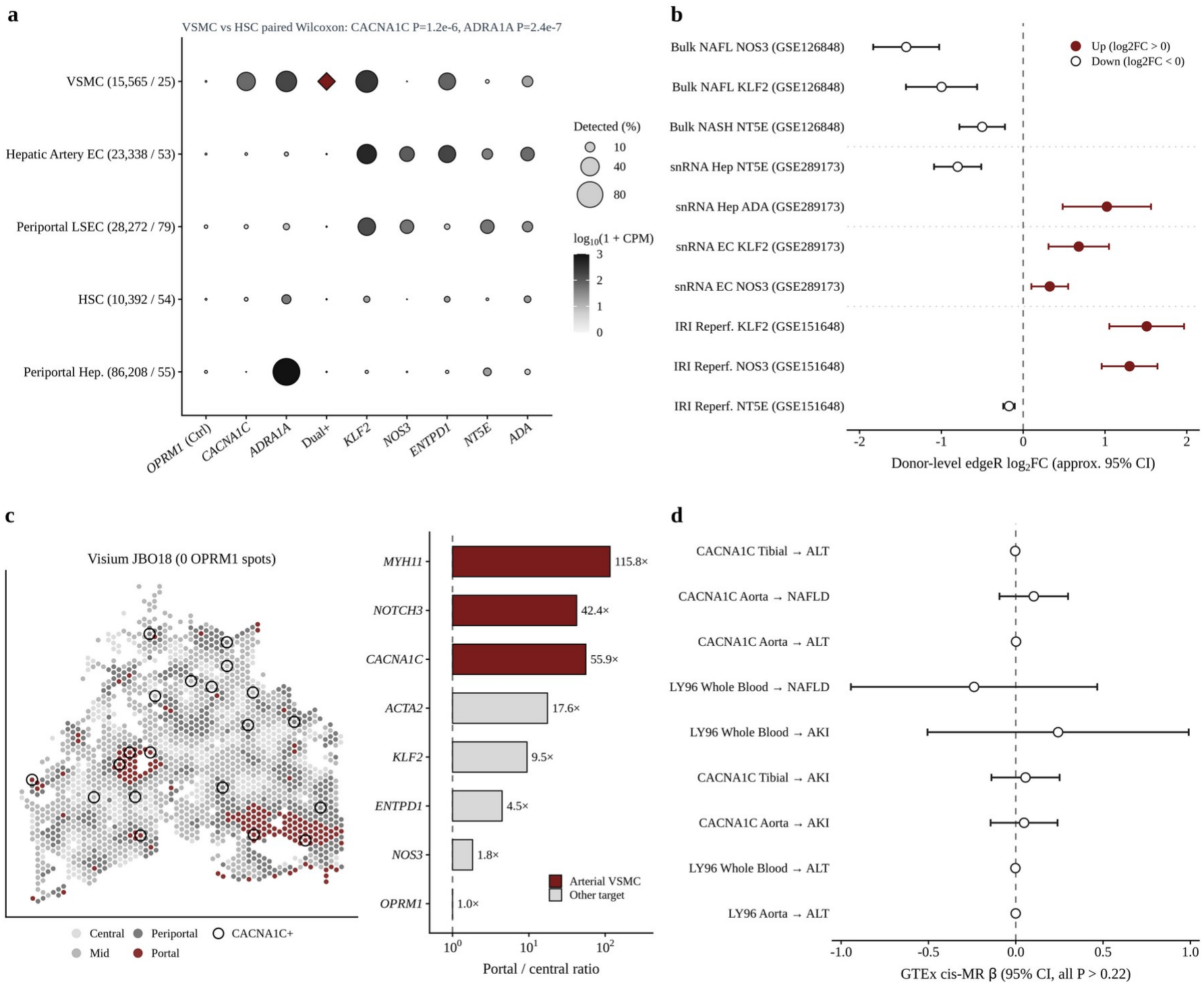
Human hepatic localization of candidate vascular targets across single-cell, spatial, disease, and germline datasets (independent human donors and patient cohorts). (a) Donor-level lineage dotplot from 346,176 cells and nuclei across 108 healthy HLiCA donors (circle color encodes log_10_[1 + counts per million (CPM)], circle size encodes median donor detection fraction, dark red diamond indicates same-cell *CACNA1C* and *ADRA1A* co-detection; cell and eligible donor counts appear on the y-axis). (b) Donor-level edgeR log_2_ fold changes with approximate 95% confidence intervals (CIs) across steatosis (GSE126848, *n* = 57 patients; GSE289173, *n* = 48 donors) and liver transplant ischemia-reperfusion injury (IRI) cohorts (GSE151648, 40 paired biopsies; dark red circles indicate upregulation, open circles indicate downregulation). (c) Representative Visium spatial section (JBO18 from 4,333 spots across 4 donors; zero *OPRM1* spots) and portal-to-central regularized expression ratios (*CACNA1C* 55.9-fold five-section ratio; 27.8-fold spot-weighted donor ratio excluding overlapping HLiCA donors; dark red bars indicate arterial vascular smooth muscle cell [VSMC] markers, gray bars indicate other targets). (d) GTEx germline cis-expression Mendelian randomization (MR) subset (β with 95% CIs; all 30 GTEx and OneK1K estimates had unadjusted *P* > 0.22). AKI: acute kidney injury, ALT: alanine aminotransferase, EC: endothelial cell, HSC: hepatic stellate cell, LSEC: liver sinusoidal endothelial cell, NAFL: nonalcoholic fatty liver, NAFLD: nonalcoholic fatty liver disease, NASH: nonalcoholic steatohepatitis.

Estimated unbound remifentanil concentrations overlapped published human Ca_V_1.2 channel inhibition windows (Fig. 4b, Supplementary Table S5). Under the Eleveld pharmacokinetic model (2017), local median and 90th-percentile regimens corresponded to unbound concentrations of 4.95 to 14.69 nM. Published human mesenteric arterial VSMC Ca_V_1.2 patch-clamp inhibition spans 1.21 to 19.4 nM, with a half-maximal inhibitory concentration (IC_50_) of 38.9 nM [11]. In coupled 3D-0D CFD simulations (Fig. 4a, c-e, Supplementary Table S7), pneumoperitoneum with 50% left-branch area loss lowered baseline LHA flow from 135.5 to 123.6 mL/min and RHA flow from 251.6 to 235.5 mL/min, creating a focal stenotic jet. Under fixed cardiac output and exhausted left-lobe reserve (*d* = 20%, *r* = 0), remifentanil vasodilation preserved RHA flow (−2.4%) while reducing LHA flow by 19.9% to 99.0 mL/min. The lumped 0D model predicted a 19.7% reduction at *d* = 20% and a 29.6% reduction at *d* = 30%.

**Fig. 4.**
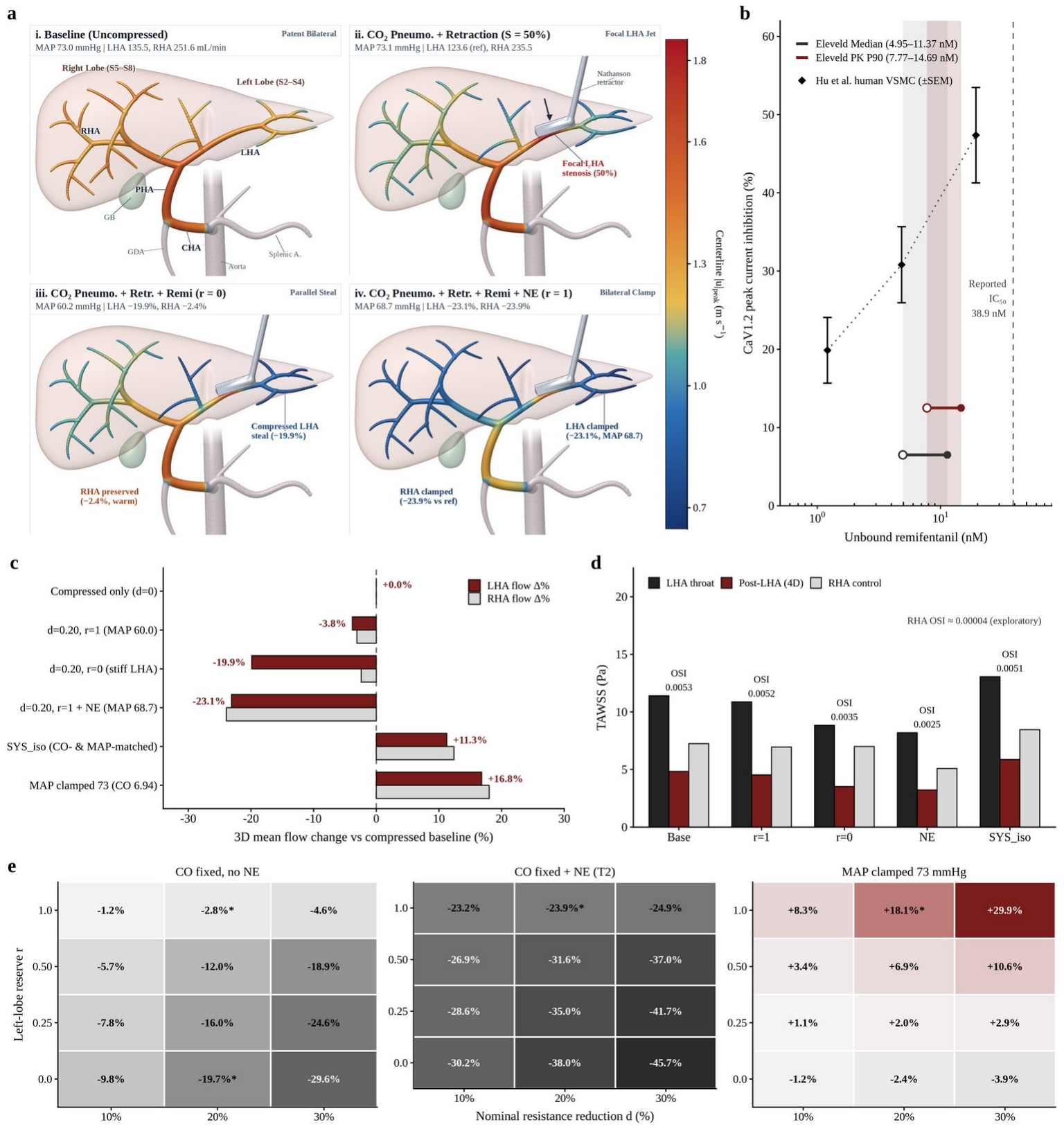
Unbound Eleveld pharmacokinetics and coupled three-dimensional/zero-dimensional (3D-0D) pulsatile computational fluid dynamics (CFD) simulations calibrated to human patient hepatic arterial hemodynamics. (a) Four-state anatomical schematic (Couinaud segments S2-S8; celiac-common hepatic [CHA]-gastroduodenal [GDA]-proper hepatic [PHA]-right/left hepatic artery [RHA/LHA] anatomy) colored by regional centerline peak-systolic velocity summaries from coupled 3D-0D lattice Boltzmann CFD simulations: (i) uncompressed patent baseline (*S* = 0%), (ii) CO_2_ pneumoperitoneum plus 50% left-branch retraction (*S* = 50%), (iii) addition of remifentanil vasodilation under exhausted left-lobe reserve (*d* = 20%, *r* = 0), and (iv) addition of remifentanil and norepinephrine under intact reserve (*d* = 20%, *r* = 1; MAP 68.7 mmHg). (b) Modeled unbound Eleveld remifentanil windows for local median (4.95-11.37 nM, dark gray bar) and 90th-percentile (7.77-14.69 nM, dark red bar) regimens overlaid on published human mesenteric arterial VSMC Ca_V_1.2 patch-clamp inhibition (black diamonds, mean ± standard error of the mean [SEM]; reported IC_50_ = 38.9 nM). (c) Cycle-averaged 3D branch flow changes relative to compressed baseline for LHA (dark red bars) and RHA (gray bars), including norepinephrine (*r* = 1), cardiac-output- and MAP-matched systemic control (SYS_iso_), and clamped MAP at 73 mmHg. (d) Time-averaged wall shear stress (TAWSS) and exploratory oscillatory shear index (OSI) at LHA throat (black), post-stenotic LHA (dark red), and RHA control (light gray). (e) Lumped 0D left-flow changes at 50% area loss across reserve states *r* and nominal resistance reductions *d* (asterisks denote paired direct 3D simulations). CO: cardiac output, GB: gallbladder, IC_50_: half-maximal inhibitory concentration, MAP: mean arterial pressure, NE: norepinephrine, VSMC: vascular smooth muscle cell.

Adding norepinephrine restored systemic arterial pressure without rescuing compressed left-lobe flow (Fig. 4a, c, e). Under intact reserve (*S* = 0.50, *d* = 20%, *r* = 1), norepinephrine increased MAP from 60.0 to 68.7 mmHg relative to the vasodilated no-norepinephrine run. However, bilateral hepatic vasoconstriction lowered LHA flow by 23.1% below compressed baseline (95.0 vs. 123.6 mL/min) and RHA flow by 23.9%. In the separate lumped exhausted-reserve run (*d* = 30%, *r* = 0), norepinephrine lowered LHA flow by 45.7% (Supplementary Table S7). In the control matched for cardiac output and MAP by systemic resistance alone, LHA flow rose 11.3% above compressed baseline to 137.5 mL/min. This represented a 42.5 mL/min perfusion gap relative to norepinephrine, accompanied by lower post-stenotic wall shear stress (Fig. 4c, d).

## Discussion

High LBW-normalized remifentanil exposure helps explain why routine retraction transaminitis escalates into pronounced injury in one-third of patients. Mild aminotransferase elevation is expected after mechanical left-lobe retraction, yet injury severity diverged widely across normotensive operations of comparable duration. In a joint multivariable evaluation adjusted for surgical duration and procedure category, remifentanil was the sole anesthetic associated with pronounced elevation above 80 U/L. This association displayed a monotonic LBW infusion-rate dose-response and independently accompanied higher 7-day ICU admission (74.9% vs. 62.1%, aOR 1.82), persisting after ASA, norepinephrine, and MAP adjustment (aOR 1.74). Integrating clinical, human transcriptomic, and calibrated flow-modeling data provides convergent indirect evidence for parallel-circuit hepatic arterial steal under focal left-lobe compression.

Cross-national comparison identifies dosing weight selection as a practical, modifiable driver of this exposure disparity. Our local median LBW-normalized remifentanil rate (0.362 μg/kg/min) was nearly 1.8-fold higher than US MOVER and Korean VitalDB medians. This gap fits total-body-weight dosing habits in obese patients when weight descriptors go unrecorded. Current remifentanil prescribing information specifies ideal-body-weight starting doses for patients exceeding 30% above ideal body weight [5]. Limited overlap with this high-adiposity, high-exposure window likely explains null primary estimates in MOVER, VitalDB, and INSPIRE. US and Korean centers favor longer-acting opioids or LBW-guided TCI near 0.20 μg/kg/min, route many bariatric cases along fast-track pathways without routine postoperative ALT panels, and treat predominantly normal-BMI upper-abdominal cohorts (VitalDB median BMI 22.9 kg/m^2^). Conversely, SICdb and fully adjusted HiRID ICU models aligned in direction, and elevation above 80 U/L across SICdb, MOVER, and INSPIRE accompanied acute kidney injury and mortality. Curbing prolonged high-rate single-agent remifentanil aligns with precision multimodal analgesia guidelines [30], combining regional blocks, dexmedetomidine [31], and titrated longer-acting opioids.

Published clinical series reinforce a two-hit interaction between focal hepatic compression and intraoperative pharmacology. Kinjo et al. [2] reported far more postoperative liver enzyme abnormalities after Nathanson-retracted laparoscopic gastrectomy than after colectomy. Silicone-disc cushions and intermittent retractor release blunted day-1 enzyme surges [32,33]. Without rigid hepatic retraction, remifentanil showed neutral hepatic profiles during thyroidectomy [34] and lower 7-day peak ALT than fentanyl in liver transplantation [35]. By contrast, propofol-remifentanil produced higher day-5 bilirubin than desflurane after living-donor right hepatectomy [36]. Two broader signals agree in direction: Zhong et al. [37] reported an aOR of 4.61 (95% CI 1.36-15.62) for continuous remifentanil infusion and early postoperative liver enzyme abnormalities across 3,720 surgical patients. The 1996 U.S. Food and Drug Administration (FDA) Medical Officer Review (Study 209) also recorded two patients without liver disease who developed 10-fold day-1 enzyme elevations [38]. No randomized trial has compared LBW-guided against total-weight-based remifentanil dosing during upper-abdominal surgery with left-lobe retraction.

Hemodynamic modeling explains how systemic vasodilation and vasopressor rescue can paradoxically worsen lobar ischemia (Supplementary Fig. S2). Carbon dioxide pneumoperitoneum reduces portal venous inflow, triggering adenosine-mediated HABR dilation that is constrained beneath a rigid retractor [13,39]. Because parallel branches share inlet pressure (*Q*_LHA_/*Q*_RHA_ = *R*_RHA_/*R*_LHA_), systemic and right-lobe vasodilation diverts flow from the compressed left branch. Isolated right-branch resistance reduction lowered left flow by 1.64% while raising right flow by 22.31%. Absolute left perfusion and its norepinephrine flow ratio obey:

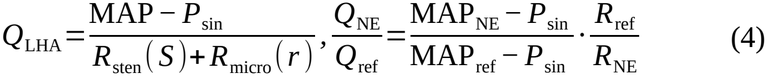

Here, *P*_sin_ is sinusoidal pressure, *R*_sten_(*S*) is stenotic resistance, and *R*_micro_(*r*) is microvascular resistance. When norepinephrine raises MAP, α_1_-mediated hepatic constriction can outweigh the driving-pressure gain (flow ratio 0.769 relative to compressed baseline). Relying solely on a systemic MAP target of 65 mmHg therefore cannot assure regional hepatic perfusion under focal arterial compression.

Multi-scale human datasets support this regional vascular mechanism over direct opioid hepatotoxicity. Across 108 HLiCA donors and four Visium donors, hepatic arterial VSMCs displayed negligible *OPRM1* alongside ubiquitous *CACNA1C* and *ADRA1A* co-detection in all 25 eligible donors. This pattern matches human umbilical and forearm arterial vasodilation physiology [9,40]. Anchoring unbound concentrations to human mesenteric Ca_V_1.2 patch-clamp data [11] and validating norepinephrine flow against live intraoperative human measurements (1.4% held-out error) [14] avoids rodent extrapolation. In addition, 30 null germline Mendelian randomization estimates provide no evidence of lifelong genetic confounding. Individual enzyme trajectories remain modulated by retraction mechanics, intraoperative MAP profiles, and underlying steatohepatitis, while direct remifentanil concentration-flow curves in the human proper hepatic artery remain unmeasured.

Three methodological limitations warrant consideration. First, the high-exposure cohort originates from a single center lacking minute-by-minute norepinephrine infusion rates and processed electroencephalography records. Nonetheless, whole-vial interval models, overlap weighting, and clinician-preference analyses produced consistent estimates. Second, our CFD geometry represents an idealized arterial bifurcation without direct human hepatic surface contact-pressure measurements beyond porcine 4.85 N benchmarks [41]. Third, laboratory follow-up beyond 72 h was limited despite a 6.4% incidence of enzymes exceeding 200 U/L. Collectively, high intraoperative LBW-normalized remifentanil exposure was associated with pronounced aminotransferase elevation beyond routine retraction transaminitis and with higher 7-day ICU admission after upper-abdominal surgery with left-lobe retraction. Multi-scale human transcriptomic and calibrated CFD data support parallel-circuit hepatic arterial steal as a plausible mechanism. Intraoperative hepatic arterial Doppler monitoring and prospective trials of LBW-guided dosing within multimodal opioid-sparing pathways alongside cushioned intermittent retraction are warranted before revising formal dosing guidance.

## Declarations

### Ethics Approval and Informed Consent

The Medical Ethics Committee of the People’s Hospital of Xinjiang Uygur Autonomous Region approved this retrospective analysis of de-identified clinical records and waived written informed consent. The study adhered to the Declaration of Helsinki and STROBE reporting guidelines.

### Clinical Trial Registration

Not applicable (retrospective observational cohort, secondary public-database, and hemodynamic modeling study).

### Author Contributions (CRediT)

Yutong Shi (Methodology; Data curation; Formal analysis; Writing - original draft); Yang Wang (Conceptualization; Data curation; Validation; Writing - review & editing); Guiping Xu (Clinical interpretation; Writing - review & editing; Supervision; Guarantor).

## Data Availability

Patient-level clinical records are restricted under institutional governance and source database agreements. Public multi-omics datasets and versions are documented in the Supplementary Material. Analysis code, hemodynamic simulation scripts, and frozen aggregate outputs are publicly available at https://github.com/maytaghshi-dev/remifentanil-hepatic-hemodynamics (commit 1cbca29; no patient-level data).

## Acknowledgements

The authors thank the perioperative electronic medical record team of the People’s Hospital of Xinjiang Uygur Autonomous Region and the investigators who made VitalDB, INSPIRE, MOVER, SICdb, HiRID, HLiCA, and Visium human liver atlases publicly available.

