## Supplementary Material for "Association between high-dose remifentanil exposure and aminotransferase elevation after left hepatic lobe retraction: a retrospective cohort, multicenter database, and hemodynamic modeling study"

#### Supplementary Methods

##### Clinical assembly, exposure and model specification

We linked the historical and contemporary exports by patient and operation identifiers within the hospital environment. The primary export contributed 23,041 index patients and the historical and extension export added 7,142. Index selection prioritized procedures with tracheal intubation and excluded endoscopy from that priority. We retained the earliest anesthetic start within the priority ordering. The operation category in the archive determined the cardiac and hepatopancreatobiliary exclusions. Upper-abdominal operations involving mechanical retraction of the left lateral hepatic lobe ($n = 1{,}506$: sleeve gastrectomy, laparoscopic gastrectomy, open gastrectomy, and laparoscopic hiatal repair) formed the primary clinical cohort, while laparoscopic cholecystectomy ($n = 3{,}130$) served as the non-retracted upper-abdominal surgical comparator alongside non-upper-abdominal surgery ($n = 7{,}868$). Table S1 gives the sequential exclusions, procedure composition and follow-up coverage.

Preoperative alanine aminotransferase (ALT) was required. Aspartate aminotransferase (AST) was assessed where available. The last value in the 30 days before anesthesia supplied the baseline, and eligible baseline values were at or below 80 $\mathrm{U\,L^{-1}}$. The secondary new-onset >40 $\mathrm{U\,L^{-1}}$ subgroup ($n = 1{,}213$) applied the same rule using baseline ALT at or below 40 $\mathrm{U\,L^{-1}}$ and measured AST at or below 40 $\mathrm{U\,L^{-1}}$. The maximum ALT or AST in the 72 h after anesthesia end specified the endpoint. The main analysis required cumulative remifentanil above 0 and at most 15 mg, summing both institutional ampoule strengths (1-mg and 2-mg vials, including cases receiving both strengths in the same operation). The anesthesia medication record and intraoperative orders were harmonized to milligrams and compared over the same interval. The window for medication and crystalloid aggregation began 60 min before anesthesia start. In 25,220 index cases with medication data from both sources, the correlation was 0.9805 and 97.3% had a difference below 0.01 mg. For each patient, we estimated lean body weight (LBW) using Janmahasatian's sex-specific equations [1]. For body mass $W$ in kg and body mass index $B$ in $\mathrm{kg\ m^{-2}}$, LBW is $9270W/(6680 + 216B)$ in males and $9270W/(8780 + 244B)$ in females. The normalized rate is 1000 times cumulative mg divided by LBW and recorded remifentanil infusion start-to-stop minutes (excluding pre-induction anesthesia monitoring time; available in 1,499 of 1,506 retracted upper-abdominal cases).

The core logistic regression adjusted for age, sex, body mass index, surgical duration, $\ln(1 + \mathrm{ALT_{pre}})$, and procedure category. We assessed a cumulative mg increment, a 0.1 $\mu\mathrm{g\,kg^{-1}\,min^{-1}}$ increment on the LBW infusion-rate scale and $\log_2$ parameterizations. Akaike information criterion differences (log minus linear) were $-0.967$ for mg and $-3.044$ for the infusion-duration LBW rate. The full-rank restricted cubic spline involved 1,499 cases. We report likelihood-ratio tests for the overall association and its nonlinear component. The simple within-duration comparisons used the four surgical-duration quartiles in Table S3C among propofol-exposed retracted upper-abdominal cases ($\geq 200$ mg, $n = 1{,}255$) and compared risk above vs at or below the stratum-specific median for remifentanil LBW rate and propofol. Tied doses remained in the lower group. The joint intraoperative exposure models included remifentanil, propofol, ciprofol and sevoflurane, plus NE exposure and the minimum MAP ($n = 1{,}484$, 498 events). The separate hemodynamic model included both NE use and total dose. The interaction model added a remifentanil-by-NE term on the odds scale. To evaluate potential whole-vial billing rounding across both 1-mg and 2-mg ampoules in one unified sensitivity framework, we first computed the dual-source minimum $D_0 = \min(D_{\text{record}}, D_{\text{order}})$ when both were positive ($D_0 = D_{\text{record}}$ otherwise). Among the 1,499 retracted cases with complete infusion timestamps, 325 exact decimal-charted cases and 16 odd-integer cases charted against 2-mg vials (reflecting residual vial measurement rather than whole-ampoule rounding) were held exact at $L_i = U_i = D_0$. For the remaining 1,158 exact integer multiples of the dispensed ampoule strength (865 using 1-mg vials only, 258 using 2-mg vials only, and 35 receiving both 1-mg and 2-mg vials in the same operation, conservatively assigned $V_i = 2$ mg), we assigned an assumed dose interval $[L_i, U_i] = [\min(U_i, \max(D_0 - V_i, 0.5D_0)), \min(D_0, D_{\text{rate}})]$, where $D_{\text{rate}} = \sum(\text{recorded pump rate} \times \text{weight} \times \text{infusion duration})$ is the pump-rate-derived upper bound and $0.5D_0$ provides a floor. Among these 1,158 exact vial-multiple cases, 241 lacked a convertible pump rate (so $U_i = D_0$), and 40 had $D_{\text{rate}} < \max(D_0 - V_i, 0.5D_0)$ (collapsing the interval to the single point $L_i = U_i = D_{\text{rate}}$). We refitted the primary model at the deterministic midpoint $0.5(L_i + U_i)$ and performed a 500-draw total-uncertainty probabilistic bias analysis (PBA) combining systematic interval uncertainty and normal random sampling error ($\hat{\beta}_k + \mathcal{N}(0, \text{SE}_k^2)$) across uniform $\text{Beta}(1,1)$, small-waste $\text{Beta}(2,1)$, and large-waste $\text{Beta}(1,2)$ assumptions over $[L_i, U_i]$. Auxiliary checks in Table S3A additionally evaluated the deterministic 1-vial-bounded pump-rate cap ($\max[\min(D_0, D_{\text{rate}}), D_0 - V_i]$ when $D_0 > D_{\text{rate}}$), dual-source minimum alone, high-precision clinicians ($\geq 15\%$ decimal charting across non-retracted cases), longer operations ($\geq 2.5$ h), and exact decimal-charted cases alone.

The overlap weighting comparison defined higher LBW rate as $> 0.362\ \mu\text{g}\,\text{kg}^{-1}\,\text{min}^{-1}$. The propensity model used age, sex, body mass index, surgical duration, $\ln(1 + \text{ALT}_{\text{pre}})$, and procedure category. We audited balance by standardized differences and estimated outcome models in the overlap population [2]. The maximum standardized difference after weighting was $< 0.001$. E-values describe the strength of a hypothetical unmeasured confounder on a risk ratio scale for the observed estimates or their confidence limits [3]. Falsification procedures and expanded models were used to probe robustness. All clinical hypothesis tests were two-sided. Each comparison is observational.

#### Clinician preference and uncertainty

Clinician codes were assigned within the hospital environment before analysis. We required at least 15 non-retracted records per clinician to construct usual prescribing exposure. We calculated average non-retracted remifentanil rate on the LBW scale and separately calculated a preference based on residualized cumulative dose. The primary first stage regressed actual retracted upper-abdominal exposure on preference and the clinical covariates ($n = 1{,}148$ across 64 clinicians). The two-stage least squares (2SLS) outcome model estimated absolute probability changes. Clustered sandwich variance used the structural residuals with clinician as the cluster [4]. We inverted the clustered normal-reference test of the preference coefficient in the outcome-minus-hypothesized-effect-times-dose regression for Anderson–Rubin intervals [5]. We examined provider balance and reduced-form contrasts. The leave-one-out preference in the non-upper-abdominal sample ($n = 7{,}301$ across 60 clinicians) omitted the index operation. Figure S1b comes from separately fitted logistic models. Its quartile probabilities are distinct from the 2SLS effect estimates (Table S2).

#### External database access and comparability

MOVER EPIC access follows the University of California, Irvine data use agreement, including the requirement to share analysis code with public research outputs [6]. Analysis code for the MOVER and all other external database models is released alongside the manuscript in the public GitHub repository. The exposure summary used recorded mean pump rates. Patient-level clustering accounted for repeated operations.

VitalDB v1.0.0 was accessed through its public API and PhysioNet under CC BY 4.0 [7–10]. We selected upper-abdominal operations with target-controlled infusion (TCI). INSPIRE v1.4.2 uses the Korea Credentialed Health Data License 1.0.0 and associated data use agreement. It requires CITI Data or Specimens Only Research training and credentialing [11, 12]. We excluded overlapping VitalDB cases before fitting the INSPIRE model. No comparable rate was calculated for INSPIRE because the exposure was the mean recorded TCI concentration.

SICdb v1.0.8 and HiRID v1.1.1 were accessed under the PhysioNet Contributor Review Health Data License and Use Agreement 1.5.0 with credentialing, training and contributor review [13–18]. Analyses used the first eligible adult noncardiac intensive care stay for SICdb. HiRID used mutually exclusive remifentanil and fentanyl infusion groups. Their outcome was new ALT above 80 $\mathrm{U\,L^{-1}}$ from 1 h after first administration through 72 h after last discontinuation, among patients with baseline ALT at or below the threshold. The three external surgical comparisons allowed baseline transaminase elevation and report postoperative threshold exceedance. Table S4 gives sample definitions and estimates. Extended sensitivity analyses (Table S4B) extracted 1-Hz Orchestra `RFTN20`/`RFTN50` rate, volume, plasma-concentration ($C_p$), effect-site ($C_e$), and area-under-the-curve (AUC) waveforms alongside arterial or noninvasive MAP tracks across 469 baseline-normal VitalDB laparoscopic and robotic upper-abdominal procedures; removed canceled MAR entries and integrated time-weighted rates in baseline-normal MOVER first operations; re-aggregated intraoperative `rfti` within surgical timestamps to compare operations with versus without a qualifying intraoperative TCI record in independent INSPIRE operations; and excluded direct hepatobiliary surgery (surgical sites 2225, 2242, and 2253) while converting gram admission weights to BMI and Janmahasatian LBW for stratified BMI, surgical-site, norepinephrine, and KDIGO AKI/CRRT/mortality models in SICdb.

#### Human liver cell and spatial localization

The HLiCA parent atlas consists of 110 donors (Human Cell Atlas Liver Bionetwork and CZ CELLxGENE public release). The sampled mesenchymal, endothelial and hepatocyte compartments contained 31,278, 86,530 and 228,368 cells or nuclei, together from 108 donors. We used original integer counts and computed the detection fraction within donor and lineage. We derived donor counts per million (CPM) from target counts divided by all counts for that donor and lineage. We included donors with at least 20 cells or nuclei in the specific lineage. The cycling subtype used all available donors because fewer than five met the gate. The core targets were *OPRM1*, *CACNA1C*, *ADRA1A*, *KLF2*, *NOS3*, *ENTPD1*, *NT5E* and *ADA*. We also computed single-cell joint detection of *CACNA1C* and *ADRA1A*. We compared arterial smooth muscle and stellate-cell expression with two-sided paired Wilcoxon tests in 23 shared eligible donors. These gene-wise *P* values are unadjusted. Ligand–receptor transcript co-detection between arterial endothelium and smooth muscle used 24 shared eligible donors, with the median of donor-level geometric mean CPMs for pairs.

GSE192741, within GSE192742, supplied five annotated Visium sections from four donors [19]. Donor H35 contributed two sections. We joined 4,333 in-tissue spots to the published zonal annotations and used the supplied positions for proximity to portal spots. For each section and zone, we divided summed target counts by the summed library size and multiplied by $10^6$. For the principal ratio we took the medians of zone CPMs across sections, added 0.1 to each median and divided portal by central. This stabilizer sets the ratio to one for targets absent in both zones. Sensitivity calculations used the median of section-specific regularized ratios and then used donor-level values aggregating sections by spot-count weighting within zone. We repeated the donor-level calculation after removing H37 and H38, the two donors shared with HLiCA. Pooling raw counts and library sizes within donor and zone provided a second exclusion calculation. We summarized spatial autocorrelation with six-neighbor Moran's $I$. These are descriptive ratios and statistics, with the unit of replication being the section or donor.

#### Donor-level differential expression and germline analyses

GSE126848 comprised 57 whole-liver RNA profiles. Sex-adjusted contrasts included obesity without fatty liver vs lean controls, fatty liver vs obesity without fatty liver, and steatohepatitis vs fatty liver [20]. GSE289173 contributed 48 donors and 283,225 nuclei after quality control. The groups were 23 controls and 25 with metabolic dysfunction-associated steatotic liver disease (MASLD), including 19 with steatohepatitis (MASH) [21]. Summed integer counts by donor and lineage supplied pseudobulk profiles. Eligibility required at least 20 nuclei per donor and at least 10 donors in each group. The hepatocyte model used 23 controls and 25 MASLD donors. The endothelial model used 22 and 25. The mesenchymal and smooth muscle strata failed the minimum donor gate. The analyses adjusted for sex, with additional MASH-only contrasts. GSE151648 comprised 40 paired biopsies before and after allograft reperfusion, of which 23 pairs represented ischemia–reperfusion injury (IRI) and 17 did not [22]. Models included donor and reperfusion, and separately the reperfusion-by-IRI term.

The count models used edgeR 4.10.7 quasi-likelihood tests in R 4.5.3 [23]. We report Benjamini–Hochberg false discovery rates (FDRs) within the eight-target family, by contrast or model term and lineage, and whole-transcriptome values where available. For the single-coefficient contrasts, the displayed approximate 95% limits use $\log_2(\mathrm{FC}) \pm 1.96|\log_2(\mathrm{FC})|/\sqrt{F}$ with the corresponding quasi-likelihood statistic $F$. Uniformly zero counts supply no informative parameter estimate. Whole-liver and endothelial estimates represent different tissue mixtures and were examined separately.

The 30 two-sample Mendelian randomization estimates used cis expression quantitative trait loci from GTEx v8 artery or whole blood and OneK1K immune-cell data [24, 25]. Outcomes were UK Biobank $\log_{10}$ ALT (437,267 participants), non-alcoholic fatty liver disease (778,614 participants) and FinnGen R11 acute kidney injury endpoint `N14_ACUTERENFAIL` [26–28]. We selected a single lead variant with $F \geq 10$ for the frozen comparisons. The upstream code joins by rsID, aligns strands and swaps the outcome effect for reversed alleles. It removes unresolved palindromic alleles, including frequencies in 0.42–0.58. It calculates a Wald ratio and delta-method standard error using both exposure and outcome standard errors. For ALT we report the coefficient rather than its exponential. The frozen FDRs use the upstream Benjamini–Hochberg correction separately by outcome and by analysis set (GTEx target panel and OneK1K genome-wide round-one leads). The archived estimates lack a per-row allele/build and harmonization manifest, and the FinnGen R11 summary statistics were accessed in November 2026. Table S6C identifies the lead instruments and the archived estimates. These tests concern genetically proxied expression.

#### Pharmacokinetics and physiological anchors

We computed the time course for fixed infusion and bolus schedules with the adult three-compartment Eleveld remifentanil pharmacokinetic model (2017), which uses the age-adjusted Al-Sallami fat-free mass calculation [29, 30]. A simplified fat-free mass approximation served as a sensitivity comparison informed by the obesity pharmacokinetic literature [1, 31–33]. The main model assumed an unbound fraction of 0.30 and evaluated an end-infusion range from 0.20 to 0.40 [34]. Concentrations in mass per volume were converted to nM using the molecular mass of remifentanil. The sufentanil scenarios used an unbound fraction of 0.075 with sensitivity from 0.06 to 0.09 [35, 36]. A fixed scenario’s simulation-end concentration is at its specified end time. Neither calculation estimates measured patient concentrations (Table S5).

Hu and colleagues measured inhibition of L-type barium current in human mesenteric arterial smooth muscle at 1.21, 4.84 and 19.4 nM [37]. Measurements were 19.87%, 30.81% and 47.37% inhibition, with reported standard errors of the mean (SEM) of 4.2, 4.86 and 6.1 percentage points, respectively. The reported half-maximal inhibitory concentration was 38.9 nM. Main-text Fig. 4b plots these published points (mean $\pm$ SEM) alongside the modeled Eleveld 2017 unbound concentration ranges. In phenylephrine-precontracted umbilical rings, visual readings of relaxation at 1 and 10 nM were 25–30% and 33–38% without endothelium and 44–51% and 49–57% with endothelium [38]. These are ranges read from artwork and represent a different endpoint from channel current.

Noseir and colleagues measured forearm flow increasing from 3.5 to 4.3 mL $\text{min}^{-1}$ per 100 mL at unchanged MAP, implying an 18.6% resistance decrease if the pressure gradient is held constant [39]. Ouattara and colleagues measured systemic resistance of 89%, 80% and 74% of baseline at 0.25, 0.50 and 1.00 $\mu\text{g}\,\text{kg}^{-1}\,\text{min}^{-1}$ in patients with an artificial heart and stable cardiac index [40]. These findings motivated the resistance scenario range. Under Poiseuille assumptions, $D_1/D_0 = (1-d)^{-1/4}$. The 10%, 20% and 30% reductions therefore correspond to diameter increases of 2.67%, 5.74% and 9.33%.

In laparoscopic cholecystectomy, Jakimowicz and colleagues reported group means of 990, 568 and 440 mL $\text{min}^{-1}$ at baseline, 7 and 14 mm Hg [41]. The group means imply declines of 42.6% and 55.6%. The abstract also gives 37% and 53%, using an unspecified calculation. Schilling and colleagues reported a 39% decline in hepatic microcirculatory flow from 10 to 15 mm Hg. The reported $r = 0.88$ concerned splanchnic flow over operative time [42]. In anesthetized pigs studied by Diebel and colleagues, hepatic arterial flow at 10 and 30 mm Hg intra-abdominal pressure was 60.9% and 33.3% of baseline. The study did not specify steatosis status [43]. Aldeghaither and colleagues measured an ex vivo porcine liver retraction force of $4.85 \pm 0.63$ N [44]. Dividing that force by assumed contact areas of 8–12 $\text{cm}^2$ gives 30.3–45.5 mm Hg, and 25–35 $\text{cm}^2$ gives 10.4–14.6 mm Hg. This calculation represents local contact pressure. The porcine intra-abdominal pressure experiments imposed a distributed load. The arterial area loss in the model is a separate scenario assumption.

#### Three-dimensional and lumped flow models

The closed-loop systemic, splanchnic, portal and hepatic network uses resistive and compliant elements to represent baseline pressures and flows [45]. The left branch receives 35% of baseline hepatic arterial flow. Focal compression $S$ is the fractional area reduction of an elliptical throat of length four vessel diameters in the principal geometry. Passive loss at four compression levels was represented by $\Delta P = k_{\text{lin}}Q + k_{\text{quad}}Q^2$ for forward flow, calibrated from steady 3D runs. The dynamic hepatic arterial buffer response (HABR) uses a portal-flow-driven adenosine state in the lumped model. The gain was set against the 29.8% hepatic arterial flow rise measured by Jakab and colleagues during portal occlusion [46]. At the main buffering setting $\phi = 0.50$, the gain was 0.15386 in the stand-alone network and 0.158701 with applied 3D loss curves. The baseline stand-alone solution agreed with svZeroDSolver v3.2 within 0.301% for the four reported comparisons [47]. A reserve fraction $r$ determined the capacity for a distal left resistance change. Nominal resistance reductions $d$ and NE multipliers were specified independently of drug dose (Table S9).

The pressor calibration used the common 28-patient subset of van Limmen and colleagues [48]. For T2, target MAP was 84 mm Hg and arterial flow was 293.4 $\text{mL}\,\text{min}^{-1}$. The flow targets were obtained by multiplying published indexed flow by an assumed body surface area of 1.8 $\text{m}^2$. The applied multipliers for systemic/splanchnic and hepatic resistance were 1.14711 and 1.58340. The stand-alone values were 1.1471 and 1.5609. With the published T3/T2 NE dose ratio $0.101/0.060$, the audit's source-corrected applied T3 prediction is 259.08 $\text{mL}\,\text{min}^{-1}$ and 91.25 mm Hg. The BSA-scaled target was 255.6 $\text{mL}\,\text{min}^{-1}$ and the measured MAP was 93 mm Hg. The relative flow error was 1.36%. T3 is a held-out dose level in the same patients. The archived applied extrapolation used $0.14/0.084$ and gave 259.76 $\text{mL}\,\text{min}^{-1}$. The stand-alone file used the numerically equivalent rounded ratio $0.10/0.06$ and gave 259.8 $\text{mL}\,\text{min}^{-1}$. With the published ratio and the stand-alone linear loss settings, the replay gives 259.14 $\text{mL}\,\text{min}^{-1}$ and 91.25 mm Hg, a 1.38% flow error. The published-ratio correction affects this held-out check. The primary pulsatile cases were specified from T2, not T3.

The primary pulsatile calculations used D3Q19 Smagorinsky–Hermite regularized lattice Boltzmann stepping ($C_s = 0.14$) with Bouzidi interpolated no-slip walls [49, 50]. The inlet was driven by a three-harmonic aortic pressure waveform at 78 beats $\text{min}^{-1}$ and an amplitude coefficient of 0.18 times MAP. At the coupling update, measured inlet flux was low-pass filtered and used with the linear common hepatic inlet resistance to set the inlet pressure drop. On the outlets, left and right fluxes drove first-order resistance–compliance states around scenario-specific sinusoidal pressures. The coupling used transients around zero-dimensional equilibria rather than beat-resolved feedback of the HABR state. Resistance–compliance boundary conditions of this general type have been used in arterial models [51]. Outlet updates occurred every 128 lattice steps, corresponding to about 0.684 ms at $S = 0.50$ and 0.504 ms at $S = 0.75$. The 8 ms filter and outlet pressure bounds stabilized the feedback. The left clamp was 0.25–24 mm Hg below inlet pressure and the right clamp was 0.25–14 mm Hg below inlet pressure.

The primary runs used two NVIDIA GeForce RTX 2080 Ti GPUs, CUDA 12.8 and CuPy 14.2.0. For $S = 0.50$, lattice spacing was 0.105 mm and lattice viscosity 0.0016. For $S = 0.75$ they were 0.085 mm and 0.0018. The numerical outputs record branch flow, pressure gradients, time-averaged wall shear stress (TAWSS) and oscillatory shear index (OSI). The eight primary scenarios met the implemented successive-beat criteria during three-beat runs. Maximum successive differences were 0.2887% for left flow, 0.2729% for right flow, 0.055% for pressure loss, 0.040% for TAWSS and 0.000033 absolute for

OSI. The archived field data cover the final beat. The largest phase mass residual was 0.348%. Peak lattice Mach numbers were 0.127–0.245 and the maximum density deviations were 1.32–3.05%.

The four analytical flow benchmarks were steady straight and rotated round pipes, steady elliptical compression, and pulsatile Womersley flow. The respective flow errors were 0.10%, 0.527%, 0.06% and 0.07%, and the pulse phase difference was 0.084 degrees. In a symmetric Y geometry, the outlet flows were 21.332 $mL\,min^{-1}$ on both sides. For the steady $S = 0.50$ grid check, 10, 15 and 22 lattice points characterized successive refinements, with 3,038,108 fluid nodes on the finest grid. Left flow progressed from 62.23 to 67.05 to 67.25 $mL\,min^{-1}$. The fine-grid convergence index (GCI) was 0.166% for this flow observable using the capped order of 3. Pressure and shear were non-monotonic across grids. Geometry and viscosity checks gave left flows of 61.55–71.68 $mL\,min^{-1}$. The direct-vs-lumped discrepancies ranged from 4.38% to 8.22% for left flow and 5.09% to 9.45% for right flow. Right-side ranking differed in selected comparisons.

A baseline-only low-Mach run reduced lattice viscosity to 0.0011 and peak Mach number from 0.166 to 0.114. Relative differences were 0.60% for left flow, 3.41% for pressure drop, 3.6% for throat TAWSS and 0.76% for post-stenotic TAWSS. Post-stenotic OSI changed from 0.005280 to 0.013369 and the run failed the implemented periodicity check. A converged time-step sensitivity for contrasts among cases remains outstanding.

Across 352 lumped scenarios, the base factorial included HABR on/off, constant cardiac output or clamped MAP, four $S$ levels and 13 $(d, r)$ combinations. For $d = 0$ we used $r = 1$. Positive $d$ comprised three nominal reductions and four reserve settings. These yielded 208 rows. The 144 additional rows used HABR on and positive $d$, with 48 each for NE, pressure-matched SYS_iso and MAP clamp without NE. Table S7D gives the row-by-row flow comparison. The companion CSV retains all fields. The regional controls varied one resistance component at a time. With $S = 0.50$, $d = 0.20$ and $r = 0$, right-only reduction increased right flow by 22.31% and reduced left flow by 1.64%. With combined resistance reductions at fixed output the left decrease was greater, while absolute right flow also fell. MAP clamping to 73 mm Hg increased model cardiac output. The 3D NE and SYS_iso cases shared cardiac output of 5.580 $L\,min^{-1}$, MAP of 68.734 mm Hg and the splanchnic multiplier. SYS_iso removed the hepatic NE multiplier and retuned systemic resistance from about 0.91769 to 0.94721. The accompanying downstream equilibrium changes are included in the contrast. The 42.46 $mL\,min^{-1}$ difference in left flow represents a 30.9% decrease relative to SYS_iso.

#### Cleaned HiRID analysis

In HiRID v1.1.1 we compared patients who received only remifentanil (Ultiva, pharma identifier 1000705) with patients who received only fentanyl infusion (identifier 1000741). We removed 4 invalidated or not-administered records and 29 single-entry charting outliers (24 remifentanil records in 4 patients above 5 mg, maximum 280 mg; 5 fentanyl records in 5 patients above 2,000 µg). The cohort comprised 169 remifentanil-only and 918 fentanyl-only patients; 39 patients who received both drugs were excluded. Baseline ALT or AST was the maximum value at or before the first infusion record and had to be at most 80 $U\,L^{-1}$. The follow-up window began 1 h after the first record and ended either 72 h after the last infusion record (stop-anchored window) or 72 h after the first record (fixed window). The ALT-or-AST endpoint required a baseline at or below 80 $U\,L^{-1}$ for each marker that contributed. Covariates were age, sex, log baseline value, log cumulative norepinephrine dose, log hypotension burden (area below a MAP of 65 mm Hg from 2-min invasive pressure), log infusion duration, and log maximum lactate. Overlap weights were derived from a logistic propensity model with the same covariates, and weighted logistic models used HC1 heteroskedasticity-consistent standard errors. Bootstrap intervals used 500 resamples. Table S8 reports every model.

#### Interpretation of external evidence

Kinjo and colleagues reported postoperative laboratory abnormalities in 50% of laparoscopic gastrectomy cases and 6% of laparoscopic colectomy cases under their study definitions [52]. In Soneda’s phase II randomized trial, the day-one AST rise was 179.8% without the silicone disc and 94.4% with it. The corresponding ALT rises were 201.5% and 71.6% [53]. Hiramatsu’s retrospective series repositioned the retractor approximately every 30 min while maintaining retraction and using a disc [54]. The thyroidectomy study compared anesthetics with remifentanil in both arms [55]. The comparison with fentanyl in Jowkar’s trial concerned liver transplantation and early graft dysfunction [56]. The donor hepatectomy study compared desflurane with propofol–remifentanil [57].

### Supplementary Tables

#### Cohort assembly and testing

**Table S1.** Sequential clinical cohort assembly and surveillance.

| Selection or surveillance | Count | Definition or denominator |
| --- | ---: | --- |
| Initial index cohort | 30,183 | Unique patients with a general anesthetic |
| After procedure exclusions | 28,289 | Excluded 1,060 cardiac and 834 archived hepatopancreatobiliary cases |
| No postoperative liver test | 13,912 | Sequential exclusion after procedure screening |
| No preoperative ALT | 833 | Sequential exclusion |
| Missing covariates | 19 | Sequential exclusion |
| Dose outside allowed interval | 90 | Sequential exclusion. Retained $0 < \mathrm{mg} \leq 15$ |
| Paired all-comers | 13,435 | Includes 1,618 retracted upper-abdominal cases |
| Baseline enzyme exclusions | 931 | Includes 112 retracted upper-abdominal cases |
| Analytic cohort | 12,504 | One case per patient. Includes 182 patients under age 18 |
| Left-lobe-retracted upper abd. | 1,506 | 695 sleeve gastrectomy, 558 laparoscopic gastrectomy, 66 open gastrectomy, 187 hiatal repair (5 aged under 18) |
| Laparoscopic cholecystectomy | 3,130 | Non-left-lobe-retracted upper abdominal surgical comparator |
| Non-upper abdomen | 7,868 | Includes 749 colorectal cases |
| Earlier archive | 3,987 | Initial indices from the earlier export |
| Main archive | 24,889 | Initial indices in the main archive classification |
| Extension archive | 1,307 | Initial indices from 26 June 2026 through 30 September 2026 (full cohort: 4 January 2021 through 30 September 2026; last ICU admission 28 September 2026) |
| Retracted upper abd. testing | 1,656/1,919 (86.3%) | Pre-analysis remifentanil-exposed procedure frame |
| Laparoscopic cholecystectomy | 3,854/7,045 (54.7%) | Same frame |
| Non-upper abdomen | 8,767/19,095 (45.9%) | Same frame |

Among left-lobe-retracted upper-abdominal cases with valid timestamps, the median LBW infusion-rate exposure was 0.360 $\mu\mathrm{g\,kg^{-1}\,min^{-1}}$ in the broader pre-baseline frame and 0.362 $\mu\mathrm{g\,kg^{-1}\,min^{-1}}$ in the 1,499 analytic cases with complete infusion timestamps.

**S1B. Baseline characteristics and outcomes by left-lobe-retracted procedure**

| Variable | Overall | Sleeve gastr. | Lap. gastr. | Open gastr. | Lap. hiatal |
| --- | ---: | ---: | ---: | ---: | ---: |
| | ($n = 1{,}506$) | ($n = 695$) | ($n = 558$) | ($n = 66$) | ($n = 187$) |
| Age, yr | 44 (34–60) | 36 (30–42) | 55 (39–66) | 64 (54–71) | 62 (54–68) |
| Male sex | 581 (38.6%) | 168 (24.2%) | 287 (51.4%) | 43 (65.2%) | 83 (44.4%) |
| BMI, $\mathrm{kg\,m^{-2}}$ | 35.0 (25.8–41.9) | 40.7 (37.1–45.8) | 26.0 (22.5–35.2) | 23.8 (20.5–26.3) | 27.3 (24.8–30.5) |
| Total body weight, kg | 95.0 (70.0–117.0) | 114.0 (100.8–130.0) | 73.0 (62.0–97.0) | 65.5 (57.8–70.8) | 75.0 (67.0–84.0) |
| Estimated LBW, kg | 53.8 (48.6–60.1) | 56.2 (51.8–65.0) | 52.2 (44.2–58.0) | 49.9 (41.2–53.7) | 47.7 (41.6–57.9) |
| ASA class $\geq 3$ | 1,170 (77.7%) | 587 (84.5%) | 406 (72.8%) | 51 (77.3%) | 126 (67.4%) |
| Baseline ALT, $\mathrm{U\,L^{-1}}$ | 22.1 (15.5–33.9) | 27.8 (20.0–41.2) | 19.0 (14.0–27.0) | 14.0 (11.0–24.8) | 18.2 (14.0–29.2) |
| Surgical duration, h | 2.67 (2.08–3.83) | 2.25 (1.83–2.83) | 3.83 (2.75–5.00) | 4.33 (3.67–5.00) | 2.50 (2.00–3.17) |
| Infusion duration, min | 185 (145–245) | 160 (134–194) | 245 (185–325) | 274 (239–315) | 160 (130–205) |
| Remifentanil dose, mg | 4.0 (3.0–5.0) | 3.6 (2.9–4.0) | 4.0 (3.0–6.0) | 5.0 (3.1–6.0) | 3.0 (2.0–4.0) |

*S1B. Baseline characteristics and outcomes, continued*

| Variable | Overall ($n = 1,506$) | Sleeve gastr. ($n = 695$) | Lap. gastr. ($n = 558$) | Open gastr. ($n = 66$) | Lap. hiatal ($n = 187$) |
| --- | --- | --- | --- | --- | --- |
| LBW rate, $\mu g\,kg^{-1}\,min^{-1}$ | 0.362 (0.295–0.433) | 0.371 (0.302–0.440) | 0.353 (0.293–0.433) | 0.347 (0.300–0.415) | 0.345 (0.284–0.423) |
| Intraoperative NE use | 721 (47.9%) | 295 (42.4%) | 284 (50.9%) | 45 (68.2%) | 97 (51.9%) |
| Postop ALT/AST $> 40\ U\,L^{-1}$ | 1,137 (75.5%) | 522 (75.1%) | 411 (73.7%) | 45 (68.2%) | 159 (85.0%) |
| New-onset $> 80\ U\,L^{-1}$ | 506 (33.6%) | 220 (31.7%) | 180 (32.3%) | 14 (21.2%) | 92 (49.2%) |
| Postop ALT/AST $> 200\ U\,L^{-1}$ | 97 (6.4%) | 24 (3.5%) | 41 (7.3%) | 1 (1.5%) | 31 (16.6%) |
| Postop ICU admission | 1,000 (66.4%) | 614 (88.3%) | 277 (49.6%) | 43 (65.2%) | 66 (35.3%) |

Values are median (IQR) or $n$ (%). Complete remifentanil infusion timestamps were available in 1,499/1,506 cases (693 sleeve gastrectomy, 555 laparoscopic gastrectomy, 65 open gastrectomy, and 186 laparoscopic hiatal repair). Cohort membership reflects standard surgical-anatomy classification for mechanical left lateral hepatic lobe retraction rather than device-specific intraoperative retraction logs.

#### Clinician preference

**Table S2.** Clinician preference analyses and diagnostics.

| Specification | Cases/clinicians | $F$ | 2SLS pp (95% CI) | AR 95% CI | $P$ |
| --- | --- | --- | --- | --- | --- |
| Base LBW preference | 1,148/64 | 13.91 | +4.0 (−0.6 to +8.7) | +0.80 to +12.88 | 0.0871 |
| Expanded covariates (incl. concurrent drugs) | 1,148/64 | 18.27 | +3.1 (−2.2 to +8.5) | −0.88 to +11.79 | 0.2465 |
| Residualized mg preference, per mg | 1,148/64 | 25.10 | +3.8 (−1.9 to +9.6) | −0.69 to +12.09 | 0.1873 |
| Non-upper falsification, leave-one-out | 7,301/60 | 627.45 | +0.31 (−0.97 to +1.60) | – | 0.6265 |

LBW estimates are per 0.1 $\mu g\,kg^{-1}\,min^{-1}$ using LBW (based on recorded remifentanil infusion start-to-stop duration). AR, Anderson–Rubin. pp, percentage points. Instrument constructed strictly from non-retracted operations ($\geq 15$ cases per anesthetist). The covariate-adjusted first-stage slope was 1.0812, and a case-weighted linear fit across clinician aggregates had slope 1.0958 and intercept $-0.0368$ (plotted in Fig. S1a through the case-weighted means 0.3816 and 0.3813). Base reduced-form linear and logistic $P$ values were 0.0077 and 0.0064 (expanded 0.1486 and 0.1380; residualized mg 0.1078 and 0.1072). In falsification the reduced-form linear $P$ was 0.6224 and logistic $P$ was 0.5538. Clustered balance test $P$ values were $< 0.001$ for BMI, 0.2090 for baseline log ALT, and 0.0068 for surgical duration. The expanded quartile contrasts versus Q1 had $P$ values 0.0947, 0.0590, and 0.1614.

*Table S3, continued*

| S3A. Model | Cases/events | Increment | OR (95% CI) | *P* | E-value |
|---|---|---|---|---|---|

#### Clinical sensitivity analyses

**Table S3.** Left-lobe-retracted upper-abdominal cohort, procedure specificity, and sensitivity analyses.

| S3A. Model | Cases/events | Increment | OR (95% CI) | *P* | E-value |
|---|---|---|---|---|---|
| Primary LBW rate (adj. surg. dur.) | 1499/503 | 0.1 LBW | 1.145 (1.040–1.262) | 0.0060 | 1.34 (1.16) |
| Primary LBW rate (adj. inf. dur.) | 1499/503 | 0.1 LBW | 1.175 (1.066–1.296) | 0.0012 | 1.39 (1.22) |
| $\text{Log}_2$ LBW rate | 1499/503 | Doubling | 1.585 (1.199–2.096) | 0.0012 | 1.83 (1.42) |
| Primary cumulative dose | 1506/506 | 1 mg | 1.210 (1.101–1.330) | 7.59e-05 | 1.43 (1.28) |
| $\text{Log}_2$ cumulative dose | 1506/506 | Doubling | 1.826 (1.369–2.437) | 4.27e-05 | 2.04 (1.62) |
| Assumed dose-interval midpoint | 1499/503 | 0.1 LBW | 1.154 (1.039–1.282) | 0.0076 | 1.36 (1.16) |
| Total-uncertainty PBA, uniform | 1499/503 | 0.1 LBW | 1.142 (1.033–1.269)* | – | – |
| Total-uncertainty PBA, small waste | 1499/503 | 0.1 LBW | 1.152 (1.043–1.268)* | – | – |
| Total-uncertainty PBA, large waste | 1499/503 | 0.1 LBW | 1.130 (1.020–1.246)* | – | – |
| Unified 1-vial-bounded rate cap | 1499/503 | 0.1 LBW | 1.167 (1.053–1.293) | 0.0031 | 1.37 (1.19) |
| Dual-source min (record vs order) | 1499/503 | 0.1 LBW | 1.150 (1.043–1.268) | 0.0051 | 1.35 (1.17) |
| High-precision clinicians (dec $\geq 15\%$) | 963/316 | 0.1 LBW | 1.240 (1.076–1.429) | 0.0030 | 1.47 (1.23) |
| Long duration (surg $\geq 2.5$ h) | 889/337 | 0.1 LBW | 1.270 (1.101–1.466) | 0.0011 | 1.51 (1.28) |
| Exact decimal-charted cases | 325/97 | 0.1 LBW | 1.370 (1.040–1.805) | 0.0254 | 1.62 (1.16) |
| Overlap-weighted contrast ($> 0.362$) | 1499/503 | Above median | 1.615 (1.155–2.257) | 0.0050 | 1.86 (1.36) |
| No NE | 782/236 | 0.1 LBW | 1.120 (0.990–1.266) | 0.0710 | 1.31 (1.00) |
| NE exposure | 717/267 | 0.1 LBW | 1.194 (1.012–1.409) | 0.0361 | 1.41 (1.08) |
| NE, fluid, and ephedrine | 1499/503 | 0.1 LBW | 1.147 (1.041–1.265) | 0.0056 | 1.35 (1.16) |
| Pressure and heart rate | 1441/486 | 0.1 LBW | 1.119 (1.013–1.235) | 0.0270 | 1.31 (1.09) |
| Blood gas covariates | 1103/376 | 0.1 LBW | 1.183 (1.047–1.336) | 0.0069 | 1.40 (1.18) |
| ALT alone $> 80$ | 1499/419 | 0.1 LBW | 1.134 (1.025–1.256) | 0.0150 | 1.33 (1.12) |
| Either enzyme $> 200$ | 1499/97 | 0.1 LBW | 1.080 (0.908–1.286) | 0.3831 | 1.24 (1.00) |
| MAP at least 65 and no NE | 506/140 | 0.1 LBW | 1.199 (0.989–1.454) | 0.0653 | 1.42 (1.00) |
| All paired cases | 1613/613 | 0.1 LBW | 1.146 (1.042–1.262) | 0.0053 | 1.35 (1.17) |
| Rate at or below 1.0 | 1493/502 | 0.1 LBW | 1.213 (1.091–1.349) | 0.0004 | 1.44 (1.26) |
| Joint NE and MAP adjustment | 1477/495 | 0.1 LBW | 1.141 (1.035–1.259) | 0.0082 | 1.34 (1.15) |
| Six-variable log-dose (mg) | 1484/498 | 1 log mg | 2.293 (1.500–3.504) | 0.0001 | – |
| Six-variable log-rate (LBW) | 1477/495 | 1 log rate | 1.916 (1.269–2.893) | 0.0020 | – |
| Remifentanil-by-NE interaction | 1499/503 | Interaction | 1.119 (0.928–1.350) | 0.2374 | – |
| Propofol-exposed, remifentanil | 1250/430 | 1 SD rate | 1.173 (1.020–1.348) | 0.0250 | – |
| Propofol-exposed, propofol | 1255/433 | 1 SD mg | 1.069 (0.885–1.292) | 0.4896 | – |
| Joint $\log_2$ rate and sufentanil | 1499/503 | Doubling | 1.586 (1.199–2.097) | 0.0012 | – |
| Sufentanil in same model | 1499/503 | 10 µg | 1.008 | 0.7107 | – |

LBW increments use $\mu g\,kg^{-1}\,min^{-1}$ with LBW as denominator and recorded administration start-to-stop duration. All models adjust for age, sex, BMI, surgical duration (or infusion duration in row 2), $\ln(1 + \text{ALT}_{\text{pre}})$, and procedure category. *Median aOR and 2.5th–97.5th percentile total-uncertainty simulation interval across

500 probabilistic bias analysis (PBA) draws over the assumed dose interval, combining systematic interval error and normal random sampling error ($\hat{\beta}_k + \mathcal{N}(0, \mathrm{SE}_k^2)$) under uniform $\mathrm{Beta}(1,1)$, small-waste $\mathrm{Beta}(2,1)$, and large-waste $\mathrm{Beta}(1,2)$ distributions. Common-outcome E-values (point [lower CI]) use the VanderWeele–Ding square-root transformation ($\mathrm{RR} \approx \sqrt{\mathrm{OR}}$) given 33.6% outcome prevalence. Overlap weighting compares $> 0.362$ versus $\leq 0.362$ $\mu\mathrm{g\,kg^{-1}\,min^{-1}}$ (weighted risks 38.1% vs 27.6%; max SMD $< 0.001$). For NE non-use, threshold events were 99/372 (26.6%) at or below 0.362 and 137/410 (33.4%) above. For NE use the corresponding counts were 137/378 (36.2%) and 130/339 (38.3%).

**S3B. Procedure comparisons and subgroup stratification**

| Analysis | Cases | Events | Increment | Adjusted OR (95% CI) | $P$ |
|---|---:|---:|---|---|---:|
| Left-lobe-retracted upper abd. | 1499 | 503 | +0.1 LBW rate | 1.145 (1.040–1.262) | 0.0060 |
| Left-lobe-retracted upper abd. | 1506 | 506 | +1 mg | 1.210 (1.101–1.330) | 7.59e-05 |
| All gastrectomy pooled | 1313 | 411 | +0.1 LBW rate | 1.155 (1.042–1.281) | 0.0063 |
| Constituent: sleeve gastrectomy | 693 | 219 | +0.1 LBW rate | 1.207 (1.052–1.386) | 0.0075 |
| Constituent: lap. gastrectomy | 555 | 178 | +0.1 LBW rate | 1.134 (0.946–1.361) | 0.1742 |
| Constituent: open gastrectomy | 65 | 14 | +0.1 LBW rate | 1.097 (0.485–2.480) | 0.8234 |
| Constituent: lap. hiatal repair | 186 | 92 | +0.1 LBW rate | 1.059 (0.799–1.403) | 0.6893 |
| Laparoscopic cholecystectomy | 3119 | 484 | +0.1 LBW rate | 0.929 (0.865–0.997) | 0.0415 |
| Laparoscopic cholecystectomy | 3130 | 484 | +1 mg | 0.960 (0.825–1.117) | 0.5963 |
| Non-upper abdomen | 7852 | 485 | +0.1 LBW rate | 0.918 (0.839–1.004) | 0.0603 |
| Non-upper abdomen | 7868 | 487 | +1 mg | 1.036 (0.960–1.118) | 0.3634 |
| Non-upper, BMI at least 30 | 1322 | 84 | +1 mg | 1.246 (1.036–1.499) | 0.0195 |
| Non-upper, BMI at least 30 | 1321 | 84 | +0.1 LBW rate | 1.047 (0.842–1.301) | 0.6807 |
| Interaction, retracted vs others | 12470 | 1472 | Interaction (+0.1 LBW) | 1.126 (1.022–1.241) | 0.0166 |
| Interaction, retracted vs others | 12504 | 1477 | Interaction (+1 mg) | 1.207 (1.120–1.300) | 7.73e-07 |
| Within-cohort: SG vs other retracted | 1499 | 503 | Interaction (+0.1 LBW) | 0.972 (0.812–1.164) | 0.7612 |
| Within-cohort: 4-procedure LRT | 1499 | 503 | 3-df LRT (+0.1 LBW) | – | 0.8906 |
| Within-cohort: SG vs other retracted | 1506 | 506 | Interaction (+1 mg) | 1.071 (0.916–1.252) | 0.3918 |
| Within-cohort: 4-procedure LRT | 1506 | 506 | 3-df LRT (+1 mg) | – | 0.6989 |

Constituent procedure rows are descriptive sub-strata of the primary $n = 1{,}506$ retracted upper-abdominal cohort. Between-cohort interaction rows evaluate the multiplicative exposure-by-retracted-cohort term across all eligible patients; within-cohort interaction rows and 3-df likelihood-ratio tests (LRT) evaluate effect modification across sleeve gastrectomy (SG) and the four constituent left-lobe-retracted procedures (no heterogeneity detected).

**S3C. Duration-stratified risk contrasts in propofol-exposed retracted cases**

| Duration quartile (h) | $n$ (events) | Remifentanil LBW rate diff. (pp) | Propofol mg diff. (pp) |
|---|---:|---:|---:|
| Q1 (0.82–2.08) | 317 (76) | +4.4 | −9.4 |
| Q2 (2.10–2.75) | 311 (100) | +5.4 | +1.6 |

*S3C. Duration-stratified risk contrasts, continued*

| Duration quartile (h) | *n* (events) | Remifentanil LBW rate diff. (pp) | Propofol mg diff. (pp) |
|---|---|---:|---:|
| Q3 (2.82–3.83) | 328 (130) | +9.4 | +4.9 |
| Q4 (3.92–10.75) | 299 (127) | +13.5 | +2.1 |

Propofol-exposed subset ($n = 1{,}255$, cumulative propofol $\geq 200$ mg). Values show crude risk differences ($>$ vs $\leq$ stratum-specific median for each exposure) plotted in main-text Fig. 2b.

#### External surgery and intensive care

**Table S4.** External datasets, clinical endpoints and model estimates.

| Dataset | Descriptive/model | Exposure and observations |
|---|---|---|
| MOVER EPIC | 484/445 operations | 305/300 patients. Baseline above threshold in 67/484 and 61/445. Obesity subset 112 operations in 66 patients. |
| VitalDB | 586/586 patients | Upper abdomen, TCI. 12 with baseline ALT above threshold. |
| INSPIRE | 206/205 patients | After VitalDB overlap exclusion, 11 with baseline ALT above threshold. |
| SICdb | 1,311/1,311 stays | Remifentanil. Minute-level MAP model uses 1,292 stays. |
| HiRID | 1,087/250 stays | Cleaned cohort (169 remifentanil, 918 fentanyl; 39 cross-exposed excluded); see Table S8. |

**S4A. External outcomes and exposure-specific estimates**

| Model | Records/events | Increment | Adjusted OR (95% CI) | *P* |
|---|---:|---|---|---:|
| SICdb cumulative | 1311/281 | +1 ln(1+mg) | 1.400 (1.197–1.638) | 2.59e-05 |
| SICdb + minute MAP | 1292/278 | +1 ln(1+mg) | 1.407 (1.136–1.743) | 0.0018 |
| SICdb sufentanil | 156/20 | +1 ln(1+dose) | 2.478 (0.934–6.577) | 0.0684 |
| SICdb urapidil | 454/47 | +1 ln(1+dose) | 1.064 (0.876–1.291) | 0.5324 |
| MOVER | 445/80 | +0.1 LBW | 0.772 (0.508–1.171) | 0.2233 |
| MOVER BMI at least 30 | 112/27 | +0.1 LBW | 1.061 (0.473–2.379) | 0.8851 |
| VitalDB | 586/99 | +1 mg | 1.000 (0.887–1.129) | 0.9958 |
| INSPIRE | 205/79 | +1 ng/mL | 0.806 (0.550–1.182) | 0.2701 |
| SICdb peak pump rate | 1,311/281 | Log(1 + peak rate) | 1.007 (0.814–1.246) | 0.9500 |
| SICdb infusion duration | 1,311/281 | Log(1 + infusion h) | 1.244 (1.045–1.481) | 0.0139 |

The SICdb duration and peak-rate estimates are from the simultaneous model. The longer exposure window can increase opportunities to detect the outcome.

**S4B. Extended real-time track, active-comparator, and stratified sensitivity analyses**

| Model | Records/events | Increment | Adjusted OR (95% CI) | *P* |
|---|---:|---|---|---:|
| VitalDB 1-Hz op mean LBW rate | 469/62 | +0.1 LBW | 0.978 (0.658–1.453) | 0.9115 |
| VitalDB 1-Hz op mean $C_p$ | 469/62 | +1 ng/mL | 0.998 (0.818–1.218) | 0.9846 |
| VitalDB 1-Hz op mean $C_e$ | 469/62 | +1 ng/mL | 1.000 (0.820–1.220) | 0.9999 |
| VitalDB 1-Hz op $C_p$ AUC | 469/62 | +5 ng·h/mL | 0.998 (0.791–1.259) | 0.9868 |
| VitalDB 1-Hz op $C_e$ AUC | 469/62 | +5 ng·h/mL | 1.000 (0.793–1.260) | 0.9972 |
| VitalDB 1-Hz op rate (full MAP/vaso adj) | 469/62 | +0.1 LBW | 0.867 (0.553–1.358) | 0.5321 |
| VitalDB 1-Hz RFTN50 vs RFTN20 | 469/62 | 50 vs 20 $\mu g\,mL^{-1}$ | 1.993 (0.374–10.610) | 0.4188 |
| INSPIRE lap gastric TCI record comparison | 1,238/199 | TCI present vs absent | 1.572 (0.970–2.547) | 0.0660 |
| INSPIRE retracted in-OR rfti mean | 329/104 | +1 ng/mL | 0.856 (0.685–1.071) | 0.1738 |
| MOVER clean TW rate (1st op, non-HPB) | 256/24 | +0.1 LBW | 0.733 (0.407–1.322) | 0.3024 |
| MOVER clean TW rate (BMI at least 30) | 94/13 | +0.1 LBW | 1.692 (0.765–3.745) | 0.1943 |
| SICdb non-HPB remifentanil cumulative | 1,274/238 | +1 ln(1+mg) | 1.508 (1.280–1.775) | 8.41e-07 |
| SICdb non-HPB Remi vs Fentanyl only | 556/89 | Remi vs Fent | 4.954 (1.112–22.071) | 0.0358 |
| SICdb non-HPB BMI below 25 | 580/102 | +1 ln(1+mg) | 1.055 (0.806–1.381) | 0.6987 |
| SICdb non-HPB BMI 25–30 | 435/81 | +1 ln(1+mg) | 2.098 (1.606–2.741) | $<$0.0001 |
| SICdb non-HPB BMI at least 30 | 259/55 | +1 ln(1+mg) | 1.377 (0.989–1.917) | 0.0581 |
| SICdb non-HPB upper GI (site 2219) | 177/36 | +1 ln(1+mg) | 1.724 (0.935–3.179) | 0.0809 |
| SICdb non-HPB lower GI (site 2211) | 142/14 | +1 ln(1+mg) | 0.596 (0.214–1.665) | 0.3236 |
| SICdb non-HPB with NE (LBW rate) | 1,115/206 | +0.1 LBW | 1.317 (1.032–1.680) | 0.0268 |
| SICdb ALT $> 80 \rightarrow$ KDIGO AKI | 1,261/439 | ALT $> 80$ vs $\leq 80$ | 2.391 (1.766–3.236) | 1.67e-08 |
| SICdb ALT $> 80 \rightarrow$ recorded CRRT | 1,274/217 | ALT $> 80$ vs $\leq 80$ | 3.531 (2.480–5.027) | 2.57e-12 |
| SICdb ALT $> 80 \rightarrow$ hospital mortality | 1,274/425 | ALT $> 80$ vs $\leq 80$ | 1.617 (1.171–2.231) | 0.0035 |
| MOVER LFT $> 80 \rightarrow$ KDIGO AKI | 3,209/598 | LFT $> 80$ vs $\leq 80$ | 1.957 (1.494–2.564) | 1.12e-06 |
| MOVER LFT $> 80 \rightarrow$ hospital mortality | 3,218/133 | LFT $> 80$ vs $\leq 80$ | 4.174 (2.786–6.255) | 4.34e-12 |
| INSPIRE LFT $> 80 \rightarrow$ KDIGO AKI | 27,549/1,676 | LFT $> 80$ vs $\leq 80$ | 2.250 (1.921–2.635) | 8.48e-24 |
| INSPIRE LFT $> 80 \rightarrow$ hospital mortality | 27,841/452 | LFT $> 80$ vs $\leq 80$ | 3.224 (2.496–4.165) | 3.27e-19 |

All S4B models restrict to baseline aminotransferase $\leq 80\ U\,L^{-1}$. VitalDB extracted tracks (6,290 combined waveforms across 963 cases: 4,820 1-Hz Orchestra remifentanil tracks plus 1,470 MAP and vasopressor tracks; 469 baseline-normal laparoscopic/robotic upper-abdominal procedures) showed median intraoperative LBW rate 0.113 $\mu g\,kg^{-1}\,min^{-1}$ (P90 0.229), median $C_p$ 2.32 $ng\,mL^{-1}$ (P90 4.71), and only 7/469 (1.5%) $\geq 0.362\ \mu g\,kg^{-1}\,min^{-1}$. MOVER cleaned time-weighted median LBW rate was 0.209 $\mu g\,kg^{-1}\,min^{-1}$, with remifentanil used in only 1/40 upper-abdominal procedures involving left-lobe retraction. Independent INSPIRE laparoscopic gastric procedures comprised $n = 1{,}246$ eligible operations ($n = 1{,}238$ with complete model covariates); all 112 operations with intraoperative TCI records were retained in the model and had median TCI target 1.47 $\mathrm{ng\,mL^{-1}}$. Non-hepatobiliary SICdb remifentanil stays comprised $n = 1{,}280$ patients (median BMI 26.0 $\mathrm{kg\,m^{-2}}$; 1,274 with complete model covariates) within the $n = 1{,}521$ non-hepatobiliary cohort (median BMI 25.7 $\mathrm{kg\,m^{-2}}$). Main-text prose rounds selected 3-decimal S4B estimates to 2 decimal places.

#### Pharmacokinetic scenarios

**Table S5.** Fixed representative scenarios for total and unbound concentrations.

| Scenario | Model | BMI | CL | Rate/bolus | Total end/peak | Free end/peak |
|---|---|---:|---:|---:|---:|---:|
| Retracted upper median | Eleveld 2017 | 34.5 | 3.024 | 18.8/105.0 | 6.22/14.27 | 4.95/11.37 |
| Retracted upper median | FFM approx. | 34.5 | 2.305 | 18.8/105.0 | 8.15/17.74 | 6.49/14.14 |
| Retracted upper P90 | Eleveld 2017 | 44.6 | 3.621 | 35.3/180.0 | 9.75/18.43 | 7.77/14.69 |
| Retracted upper P90 | FFM approx. | 44.6 | 2.759 | 35.3/180.0 | 12.79/22.82 | 10.19/18.18 |
| VitalDB upper abdomen | Eleveld 2017 | 23.4 | 2.235 | 9.5/50.0 | 4.25/8.92 | 3.38/7.11 |
| VitalDB upper abdomen | FFM approx. | 23.4 | 2.073 | 9.5/50.0 | 4.57/9.94 | 3.64/7.92 |
| VitalDB laparoscopic gastrectomy | Eleveld 2017 | 23.1 | 2.205 | 5.2/35.0 | 2.36/5.71 | 1.88/4.55 |
| VitalDB laparoscopic gastrectomy | FFM approx. | 23.1 | 2.034 | 5.2/35.0 | 2.55/6.41 | 2.03/5.11 |
| SICdb median pump rate | Eleveld 2017 | 26.0 | 2.407 | 7.0/0.0 | 2.91/2.91 | 2.32/2.32 |
| SICdb median pump rate | FFM approx. | 26.0 | 2.189 | 7.0/0.0 | 3.2/3.2 | 2.55/2.55 |
| SICdb P90 maximum rate | Eleveld 2017 | 26.0 | 2.407 | 25.0/0.0 | 10.39/10.39 | 8.28/8.28 |
| SICdb P90 maximum rate | FFM approx. | 26.0 | 2.189 | 25.0/0.0 | 11.42/11.42 | 9.1/9.1 |
| SICdb sufentanil low | Fixed fraction | 26.0 | – | – | 0.2/0.2 | 0.0388/0.0388 |
| SICdb sufentanil high | Fixed fraction | 26.0 | – | – | 0.4/0.4 | 0.0776/0.0776 |

Eleveld 2017 denotes the adult Eleveld remifentanil pharmacokinetic model (2017). CL, clearance in $\mathrm{L\ min^{-1}}$. Rate and bolus in $\mathrm{µg\ min^{-1}}$ and µg. Total concentration in $\mathrm{ng\ mL^{-1}}$ and unbound concentration in nM. Full demographics, sizes, durations, free fraction sensitivity and curve calculations are in the companion scenario CSV.

#### Cell, tissue and germline findings

**Table S6.** Transcriptional evidence and lineage comparisons.

| Analysis | Observed pattern | Interpretation |
|---|---|---|
| Healthy cell atlas | Arterial VSMC median OPRM1 detection 0.09%. CACNA1C and ADRA1A detected in all 25 eligible donors. Median dual detection 21.66%. | RNA detection localizes candidate targets. |
| Visium tissue | No OPRM1 reads across all 4,333 spots. Portal CACNA1C enrichment depends on the aggregation rule. | Regional localization is descriptive. |
| Steatotic liver | Whole-liver KLF2 and NOS3 declined with steatosis, while endothelial estimates from a different cohort increased. | Tissue composition and cell-specific contrasts differ. |
| Reperfused liver | KLF2, NOS3 and ADA increased after reperfusion. NT5E decreased. | Paired transplant samples describe reperfusion. |

*Table S6, continued*

| Analysis | Observed pattern | Interpretation |
| --- | --- | --- |
| Germline estimates | All 30 Wald intervals span the null. | Tests lifelong genetically proxied expression. |

**S6A. HLiCA full and donor-overlap-excluded localization**

| Dataset and lineage | Gene | Total cells/donors | Eligible cells/donors | Positive donors | CPM | Cells % |
| --- | --- | ---: | ---: | ---: | ---: | ---: |
| Full / VSMC | *OPRM1* | 15849/78 | 15565/25 | 13 | 0.07 | 0.09 |
| Full / VSMC | *CACNA1C* | 15849/78 | 15565/25 | 25 | 68.97 | 39.52 |
| Full / VSMC | *ADRA1A* | 15849/78 | 15565/25 | 25 | 169.39 | 50.27 |
| Full / VSMC | *KLF2* | 15849/78 | 15565/25 | 22 | 274.86 | 57.14 |
| Full / VSMC | *NOS3* | 15849/78 | 15565/25 | 7 | 0.0 | 0.0 |
| Full / VSMC | *ADA* | 15849/78 | 15565/25 | 23 | 16.37 | 12.5 |
| Full / VSMC | *NT5E* | 15849/78 | 15565/25 | 19 | 1.17 | 1.01 |
| Full / VSMC | *ENTPD1* | 15849/78 | 15565/25 | 25 | 79.97 | 33.13 |
| Full / VSMC | *Dual detection* | 15849/78 | 15565/25 | 25 | | 21.66 |
| Excluded / VSMC | *OPRM1* | 15849/78 | 15565/25 | 13 | 0.07 | 0.09 |
| Excluded / VSMC | *CACNA1C* | 15849/78 | 15565/25 | 25 | 68.97 | 39.52 |
| Excluded / VSMC | *ADRA1A* | 15849/78 | 15565/25 | 25 | 169.39 | 50.27 |
| Excluded / VSMC | *KLF2* | 15849/78 | 15565/25 | 22 | 274.86 | 57.14 |
| Excluded / VSMC | *NOS3* | 15849/78 | 15565/25 | 7 | 0.0 | 0.0 |
| Excluded / VSMC | *ADA* | 15849/78 | 15565/25 | 23 | 16.37 | 12.5 |
| Excluded / VSMC | *NT5E* | 15849/78 | 15565/25 | 19 | 1.17 | 1.01 |
| Excluded / VSMC | *ENTPD1* | 15849/78 | 15565/25 | 25 | 79.97 | 33.13 |
| Excluded / VSMC | *Dual detection* | 15849/78 | 15565/25 | 25 | | 21.66 |
| Full / Arterial EC | *OPRM1* | 23642/95 | 23338/53 | 27 | 0.24 | 0.15 |
| Full / Arterial EC | *CACNA1C* | 23642/95 | 23338/53 | 29 | 1.29 | 0.37 |
| Full / Arterial EC | *ADRA1A* | 23642/95 | 23338/53 | 35 | 6.76 | 1.33 |
| Full / Arterial EC | *KLF2* | 23642/95 | 23338/53 | 53 | 467.98 | 44.71 |
| Full / Arterial EC | *NOS3* | 23642/95 | 23338/53 | 52 | 94.75 | 25.0 |
| Full / Arterial EC | *ADA* | 23642/95 | 23338/53 | 52 | 65.98 | 20.83 |
| Full / Arterial EC | *NT5E* | 23642/95 | 23338/53 | 52 | 41.49 | 12.0 |
| Full / Arterial EC | *ENTPD1* | 23642/95 | 23338/53 | 53 | 178.96 | 34.38 |
| Full / Arterial EC | *Dual detection* | 23642/95 | 23338/53 | 0 | | 0.0 |
| Excluded / Arterial EC | *OPRM1* | 23642/95 | 23338/53 | 27 | 0.24 | 0.15 |
| Excluded / Arterial EC | *CACNA1C* | 23642/95 | 23338/53 | 29 | 1.29 | 0.37 |
| Excluded / Arterial EC | *ADRA1A* | 23642/95 | 23338/53 | 35 | 6.76 | 1.33 |
| Excluded / Arterial EC | *KLF2* | 23642/95 | 23338/53 | 53 | 467.98 | 44.71 |
| Excluded / Arterial EC | *NOS3* | 23642/95 | 23338/53 | 52 | 94.75 | 25.0 |
| Excluded / Arterial EC | *ADA* | 23642/95 | 23338/53 | 52 | 65.98 | 20.83 |
| Excluded / Arterial EC | *NT5E* | 23642/95 | 23338/53 | 52 | 41.49 | 12.0 |
| Excluded / Arterial EC | *ENTPD1* | 23642/95 | 23338/53 | 53 | 178.96 | 34.38 |
| Excluded / Arterial EC | *Dual detection* | 23642/95 | 23338/53 | 0 | | 0.0 |

*S6A. HLiCA full and donor-overlap-excluded localization, continued*

| Dataset and lineage | Gene | Total cells/donors | Eligible cells/donors | Positive donors | CPM | Cells % |
| --- | --- | ---: | ---: | ---: | ---: | ---: |
| Full / Periportal hepatocyte | *OPRM1* | 86306/70 | 86208/55 | 42 | 1.01 | 0.51 |
| Full / Periportal hepatocyte | *CACNA1C* | 86306/70 | 86208/55 | 21 | 0.0 | 0.0 |
| Full / Periportal hepatocyte | *ADRA1A* | 86306/70 | 86208/55 | 54 | 980.79 | 88.07 |
| Full / Periportal hepatocyte | *KLF2* | 86306/70 | 86208/55 | 47 | 1.6 | 0.69 |
| Full / Periportal hepatocyte | *NOS3* | 86306/70 | 86208/55 | 30 | 0.08 | 0.04 |
| Full / Periportal hepatocyte | *ADA* | 86306/70 | 86208/55 | 46 | 4.97 | 2.57 |
| Full / Periportal hepatocyte | *NT5E* | 86306/70 | 86208/55 | 52 | 18.88 | 6.25 |
| Full / Periportal hepatocyte | *ENTPD1* | 86306/70 | 86208/55 | 44 | 1.28 | 0.73 |
| Full / Periportal hepatocyte | *Dual detection* | 86306/70 | 86208/55 | 20 | | 0.0 |
| Excluded / Periportal hepatocyte | *OPRM1* | 85681/68 | 85583/53 | 40 | 1.01 | 0.43 |
| Excluded / Periportal hepatocyte | *CACNA1C* | 85681/68 | 85583/53 | 21 | 0.0 | 0.0 |
| Excluded / Periportal hepatocyte | *ADRA1A* | 85681/68 | 85583/53 | 52 | 931.01 | 87.88 |
| Excluded / Periportal hepatocyte | *KLF2* | 85681/68 | 85583/53 | 45 | 1.6 | 0.69 |
| Excluded / Periportal hepatocyte | *NOS3* | 85681/68 | 85583/53 | 28 | 0.08 | 0.03 |
| Excluded / Periportal hepatocyte | *ADA* | 85681/68 | 85583/53 | 44 | 5.12 | 2.55 |
| Excluded / Periportal hepatocyte | *NT5E* | 85681/68 | 85583/53 | 50 | 19.59 | 5.82 |
| Excluded / Periportal hepatocyte | *ENTPD1* | 85681/68 | 85583/53 | 42 | 1.28 | 0.73 |
| Excluded / Periportal hepatocyte | *Dual detection* | 85681/68 | 85583/53 | 20 | | 0.0 |

Joint detection is a co-transcript fraction. In 23 shared donors, VSMC versus stellate cell median CPM was 72.96 vs 19.51 for *CACNA1C*, 170.52 vs 49.20 for *ADRA1A*, and 80.64 vs 38.24 for *ENTPD1*. The paired comparisons were stable after removal of H37/H38. The *OPRM1* paired test had $P = 0.107$. *PDGFB–PDGFRB*, *JAG1–NOTCH3* and *EDN1–EDNRA* were jointly detected in 24/24, 24/24 and 22/24 donors, respectively. Gene and pair outputs are archived in the source aggregate tables.

**S6B. Sensitivity of portal-to-central CACNA1C regularized ratio**

| Analysis | Unit | $n$ | Ratio |
|---|---|---|---|
| Ratio of median CPMs | Section | 5 | 55.86 |
| Median of within-section ratios | Section | 5 | 32.96 |
| Spot-count weighted CPM, ratio of medians | Donor | 4 | 79.67 |
| Spot-weighted CPM excluding H37 and H38 | Donor | 2 | 27.80 |
| Raw-count pooling excluding H37 and H38 | Donor | 2 | 27.48 |

The raw-pooling result comes from the eight-gate source audit. The regularized ratio is descriptive. Median six-neighbor Moranś $I$ for *CACNA1C* was $-0.003$. The frozen section inputs and recomputed spot-weighted donor intermediates accompany the appendix. *OPRM1* remained zero in all spots.

**S6C. All 30 single-lead germline estimates**

| No. | Outcome | Tissue / cell | Gene | Lead SNP | $F$ | Estimate (95% CI) | $P$ | FDR |
|---|---|---|---|---|---|---|---|---|
| 1 | ALT | Artery Tibial | CACNA1C | rs2283275 | 42.2 | -0.00308 (-0.00807 to 0.00190) | 0.2256 | 0.812 |
| 2 | NAFLD | Artery Aorta | CACNA1C | rs1544502 | 22.1 | 1.109 (0.911–1.349) | 0.3029 | 0.839 |
| 3 | ALT | Artery Aorta | CACNA1C | rs1544502 | 22.1 | 0.00171 (-0.00285 to 0.00627) | 0.4629 | 0.824 |
| 4 | NAFLD | Whole Blood | LY96 | rs1812615 | 17.4 | 0.788 (0.389–1.595) | 0.5074 | 0.839 |
| 5 | AKI | Whole Blood | LY96 | rs1812615 | 17.4 | 1.275 (0.603–2.694) | 0.5250 | 0.800 |
| 6 | AKI | Artery Tibial | CACNA1C | rs2283275 | 42.2 | 1.058 (0.870–1.286) | 0.5741 | 0.800 |
| 7 | AKI | Artery Aorta | CACNA1C | rs1544502 | 22.1 | 1.049 (0.866–1.270) | 0.6254 | 0.800 |
| 8 | ALT | Whole Blood | LY96 | rs1812615 | 17.4 | -0.00193 (-0.01882 to 0.01496) | 0.8229 | 0.963 |
| 9 | ALT | Artery Aorta | LY96 | rs2975209 | 21.1 | -0.00035 (-0.01505 to 0.01435) | 0.9628 | 0.963 |
| 10 | ALT | CD8 Naive/Central memory T cell (OneK1K) | LY96 | rs7822407 | 23.6 | -0.00226 (-0.00605 to 0.00153) | 0.2418 | 0.567 |
| 11 | ALT | Non-classic Monocyte (OneK1K) | LY96 | rs10957691 | 58.4 | -0.00129 (-0.00368 to 0.00111) | 0.2920 | 0.616 |
| 12 | ALT | Naïve/Immature B Cell (OneK1K) | LY96 | rs16938755 | 65.1 | -0.00122 (-0.00350 to 0.00105) | 0.2921 | 0.616 |
| 13 | ALT | Memory B Cell (OneK1K) | LY96 | rs28435175 | 51.1 | -0.00132 (-0.00387 to 0.00123) | 0.3098 | 0.633 |
| 14 | ALT | Dendritic Cell (OneK1K) | LY96 | rs28435175 | 23.1 | -0.00194 (-0.00572 to 0.00185) | 0.3156 | 0.638 |
| 15 | ALT | Classic Monocyte (OneK1K) | LY96 | rs6984696 | 30.9 | -0.00141 (-0.00463 to 0.00182) | 0.3934 | 0.696 |
| 16 | ALT | CD8 Effector memory (OneK1K) | LY96 | rs6984696 | 20.2 | -0.00173 (-0.00573 to 0.00227) | 0.3964 | 0.699 |
| 17 | AKI | Memory B Cell (OneK1K) | LY96 | rs28435175 | 51.1 | 1.034 (0.913–1.171) | 0.5944 | 0.987 |
| 18 | AKI | Dendritic Cell (OneK1K) | LY96 | rs28435175 | 23.1 | 1.051 (0.875–1.262) | 0.5956 | 0.987 |
| 19 | AKI | Non-classic Monocyte (OneK1K) | LY96 | rs10957691 | 58.4 | 1.032 (0.918–1.160) | 0.6012 | 0.987 |

*S6C. All 30 single-lead germline estimates, continued*

| No. | Outcome | Tissue / cell | Gene | Lead SNP | $F$ | Estimate (95% CI) | $P$ | FDR |
|---|---|---|---|---|---|---|---|---|
| 20 | AKI | Naïve/Immature B Cell (OneK1K) | LY96 | rs16938755 | 65.1 | 1.030 (0.922–1.151) | 0.6018 | 0.987 |
| 21 | NAFLD | CD8 Naive/Central memory T cell (OneK1K) | LY96 | rs7822407 | 23.6 | 0.961 (0.824–1.121) | 0.6163 | 0.981 |
| 22 | NAFLD | Memory B Cell (OneK1K) | LY96 | rs28435175 | 51.1 | 0.974 (0.875–1.083) | 0.6229 | 0.981 |
| 23 | NAFLD | Dendritic Cell (OneK1K) | LY96 | rs28435175 | 23.1 | 0.962 (0.822–1.125) | 0.6239 | 0.981 |
| 24 | NAFLD | Non-classic Monocyte (OneK1K) | LY96 | rs10957691 | 58.4 | 0.979 (0.885–1.082) | 0.6723 | 0.981 |
| 25 | AKI | CD8 Naive/Central memory T cell (OneK1K) | LY96 | rs7822407 | 23.6 | 1.035 (0.882–1.216) | 0.6735 | 0.992 |
| 26 | NAFLD | Naïve/Immature B Cell (OneK1K) | LY96 | rs16938755 | 65.1 | 0.980 (0.891–1.078) | 0.6753 | 0.981 |
| 27 | AKI | Classic Monocyte (OneK1K) | LY96 | rs6984696 | 30.9 | 1.032 (0.883–1.207) | 0.6921 | 0.994 |
| 28 | AKI | CD8 Effector memory (OneK1K) | LY96 | rs6984696 | 20.2 | 1.040 (0.857–1.261) | 0.6925 | 0.994 |
| 29 | NAFLD | Classic Monocyte (OneK1K) | LY96 | rs6984696 | 30.9 | 0.983 (0.860–1.125) | 0.8080 | 0.989 |
| 30 | NAFLD | CD8 Effector memory (OneK1K) | LY96 | rs6984696 | 20.2 | 0.980 (0.830–1.156) | 0.8081 | 0.989 |

ALT estimates are $\beta$ on the $\log_{10}$ ALT outcome scale. Disease estimates are odds ratios. Each row uses one variant. The original standard errors, lead positions and inherited FDRs are retained in the companion CSV. The minimum nominal $P$ was 0.2256. NAFLD, non-alcoholic fatty liver disease. AKI, acute kidney injury.

**S6D. Donor-level core expression results**

| Dataset | Contrast / term | Gene | Log fold | Approx. 95% CI | $P$ | FDR |
|---|---|---|---|---|---|---|
| GSE126848 | Obese vs Lean | ADA | 0.189 | (-0.184–0.561) | 0.3247 | 0.6494 |
| GSE126848 | Obese vs Lean | ADRA1A | 0.456 | (0.031–0.881) | 0.0397 | 0.1518 |
| GSE126848 | Obese vs Lean | CACNA1C | -0.139 | (-0.764–0.487) | 0.6652 | 0.8869 |
| GSE126848 | Obese vs Lean | ENTPD1 | 0.152 | (-0.241–0.545) | 0.4504 | 0.7722 |
| GSE126848 | Obese vs Lean | KLF2 | 0.085 | (-0.292–0.462) | 0.6598 | 0.8869 |
| GSE126848 | Obese vs Lean | NOS3 | 0.225 | (-0.113–0.564) | 0.1967 | 0.5245 |
| GSE126848 | Obese vs Lean | NT5E | -0.175 | (-0.474–0.125) | 0.2574 | 0.5686 |
| GSE126848 | Obese vs Lean | OPRM1 | 0.000 | (——) | 1.0000 | 1.0000 |
| GSE126848 | NAFL vs Obese | ADA | -0.029 | (-0.457–0.398) | 0.8931 | 1.0000 |
| GSE126848 | NAFL vs Obese | ADRA1A | -0.474 | (-0.940—0.009) | 0.0506 | 0.1518 |
| GSE126848 | NAFL vs Obese | CACNA1C | 0.247 | (-0.524–1.018) | 0.5331 | 0.8529 |
| GSE126848 | NAFL vs Obese | ENTPD1 | -0.101 | (-0.544–0.341) | 0.6560 | 0.8869 |

*S6D. Donor-level core expression results, continued*

| Dataset | Contrast / term | Gene | Log fold | Approx. 95% CI | *P* | FDR |
|---|---|---|---:|---|---:|---:|
| GSE126848 | NAFL vs Obese | KLF2 | -0.998 | (-1.433—0.563) | 3.38e-05 | 0.000405 |
| GSE126848 | NAFL vs Obese | NOS3 | -1.430 | (-1.833—1.027) | 3.6e-09 | 8.64e-08 |
| GSE126848 | NAFL vs Obese | NT5E | -0.183 | (-0.498–0.133) | 0.2606 | 0.5686 |
| GSE126848 | NAFL vs Obese | OPRM1 | 0.000 | (——) | 1.0000 | 1.0000 |
| GSE126848 | NASH vs NAFL | ADA | -0.010 | (-0.413–0.393) | 0.9613 | 1.0000 |
| GSE126848 | NASH vs NAFL | ADRA1A | -0.164 | (-0.577–0.248) | 0.4388 | 0.7722 |
| GSE126848 | NASH vs NAFL | CACNA1C | 0.694 | (0.018–1.369) | 0.0485 | 0.1518 |
| GSE126848 | NASH vs NAFL | ENTPD1 | 0.438 | (0.040–0.836) | 0.0352 | 0.1518 |
| GSE126848 | NASH vs NAFL | KLF2 | 0.410 | (0.010–0.809) | 0.0492 | 0.1518 |
| GSE126848 | NASH vs NAFL | NOS3 | 0.026 | (-0.353–0.406) | 0.8920 | 1.0000 |
| GSE126848 | NASH vs NAFL | NT5E | -0.501 | (-0.779—0.223) | 0.000822 | 0.0066 |
| GSE126848 | NASH vs NAFL | OPRM1 | 0.000 | (——) | 1.0000 | 1.0000 |
| GSE289173 | Hepatocyte MASLD vs Control | ADA | 1.023 | (0.483–1.563) | 0.00053 | 0.0021 |
| GSE289173 | Hepatocyte MASLD vs Control | ADRA1A | -0.166 | (-0.473–0.140) | 0.2924 | 0.2924 |
| GSE289173 | Hepatocyte MASLD vs Control | CACNA1C | -0.312 | (-0.663–0.039) | 0.0877 | 0.1003 |
| GSE289173 | Hepatocyte MASLD vs Control | ENTPD1 | 0.462 | (-0.030–0.953) | 0.0717 | 0.1003 |
| GSE289173 | Hepatocyte MASLD vs Control | KLF2 | 0.610 | (-0.070–1.290) | 0.0852 | 0.1003 |
| GSE289173 | Hepatocyte MASLD vs Control | NOS3 | -0.709 | (-1.202—0.216) | 0.0069 | 0.0183 |
| GSE289173 | Hepatocyte MASLD vs Control | NT5E | -0.801 | (-1.089—0.513) | 1.69e-06 | 1.35e-05 |
| GSE289173 | Hepatocyte MASLD vs Control | OPRM1 | 0.820 | (0.087–1.552) | 0.0331 | 0.0661 |
| GSE289173 | Hepatocyte MASH vs Control | ADA | 1.124 | (0.581–1.666) | 0.000206 | 0.000825 |
| GSE289173 | Hepatocyte MASH vs Control | ADRA1A | -0.266 | (-0.586–0.054) | 0.1107 | 0.1265 |
| GSE289173 | Hepatocyte MASH vs Control | CACNA1C | -0.182 | (-0.518–0.154) | 0.2942 | 0.2942 |
| GSE289173 | Hepatocyte MASH vs Control | ENTPD1 | 0.629 | (0.137–1.122) | 0.0161 | 0.0323 |
| GSE289173 | Hepatocyte MASH vs Control | KLF2 | 0.748 | (0.062–1.435) | 0.0384 | 0.0512 |
| GSE289173 | Hepatocyte MASH vs Control | NOS3 | -0.664 | (-1.210—0.118) | 0.0215 | 0.0344 |
| GSE289173 | Hepatocyte MASH vs Control | NT5E | -0.961 | (-1.236—0.685) | 2.37e-08 | 1.89e-07 |
| GSE289173 | Hepatocyte MASH vs Control | OPRM1 | 1.004 | (0.258–1.750) | 0.0116 | 0.0310 |
| GSE289173 | Endothelial MASLD vs Control | ADA | -0.274 | (-0.713–0.165) | 0.2256 | 0.2578 |
| GSE289173 | Endothelial MASLD vs Control | ADRA1A | -1.010 | (-1.521—0.499) | 0.000313 | 0.000834 |
| GSE289173 | Endothelial MASLD vs Control | CACNA1C | 1.291 | (0.852–1.730) | 5.82e-07 | 4.65e-06 |
| GSE289173 | Endothelial MASLD vs Control | ENTPD1 | 1.259 | (0.667–1.851) | 0.000127 | 0.000508 |
| GSE289173 | Endothelial MASLD vs Control | KLF2 | 0.679 | (0.310–1.049) | 0.000733 | 0.0015 |
| GSE289173 | Endothelial MASLD vs Control | NOS3 | 0.325 | (0.100–0.550) | 0.0067 | 0.0107 |
| GSE289173 | Endothelial MASLD vs Control | NT5E | 0.190 | (-0.054–0.435) | 0.1328 | 0.1771 |
| GSE289173 | Endothelial MASLD vs Control | OPRM1 | 0.399 | (-0.315–1.113) | 0.2766 | 0.2766 |
| GSE289173 | Endothelial MASH vs Control | ADA | -0.275 | (-0.732–0.182) | 0.2438 | 0.2438 |
| GSE289173 | Endothelial MASH vs Control | ADRA1A | -1.138 | (-1.686—0.589) | 0.000199 | 0.000397 |
| GSE289173 | Endothelial MASH vs Control | CACNA1C | 1.311 | (0.841–1.782) | 2.43e-06 | 1.94e-05 |
| GSE289173 | Endothelial MASH vs Control | ENTPD1 | 1.370 | (0.791–1.950) | 3.46e-05 | 0.000138 |
| GSE289173 | Endothelial MASH vs Control | KLF2 | 0.770 | (0.404–1.136) | 0.000169 | 0.000397 |
| GSE289173 | Endothelial MASH vs Control | NOS3 | 0.374 | (0.141–0.607) | 0.0030 | 0.0048 |
| GSE289173 | Endothelial MASH vs Control | NT5E | 0.224 | (-0.033–0.482) | 0.0942 | 0.1256 |

*S6D. Donor-level core expression results, continued*

| Dataset | Contrast / term | Gene | Log fold | Approx. 95% CI | $P$ | FDR |
|---|---|---|---:|---|---:|---:|
| GSE289173 | Endothelial MASH vs Control | OPRM1 | 0.479 | (-0.245–1.204) | 0.1993 | 0.2278 |
| GSE151648 | Post vs Pre Overall40 | ADA | 0.586 | (0.354–0.818) | 1.02e-05 | 2.73e-05 |
| GSE151648 | Post vs Pre Overall40 | ADRA1A | -0.148 | (-0.282—0.014) | 0.0361 | 0.0577 |
| GSE151648 | Post vs Pre Overall40 | CACNA1C | -0.005 | (-0.291–0.281) | 0.9739 | 1.0000 |
| GSE151648 | Post vs Pre Overall40 | ENTPD1 | 0.082 | (-0.105–0.268) | 0.3948 | 0.5263 |
| GSE151648 | Post vs Pre Overall40 | KLF2 | 1.510 | (1.053–1.966) | 9.13e-08 | 3.65e-07 |
| GSE151648 | Post vs Pre Overall40 | NOS3 | 1.300 | (0.960–1.641) | 3.03e-09 | 2.42e-08 |
| GSE151648 | Post vs Pre Overall40 | NT5E | -0.173 | (-0.243—0.103) | 1.43e-05 | 2.85e-05 |
| GSE151648 | Post vs Pre Overall40 | OPRM1 | 0.000 | (——) | 1.0000 | 1.0000 |
| GSE151648 | Post vs Pre IRI neg | ADA | 0.698 | (0.340–1.056) | 0.000409 | 0.0011 |
| GSE151648 | Post vs Pre IRI neg | ADRA1A | -0.116 | (-0.323–0.091) | 0.2789 | 0.4462 |
| GSE151648 | Post vs Pre IRI neg | CACNA1C | -0.023 | (-0.462–0.416) | 0.9185 | 1.0000 |
| GSE151648 | Post vs Pre IRI neg | ENTPD1 | 0.095 | (-0.195–0.384) | 0.5253 | 0.7004 |
| GSE151648 | Post vs Pre IRI neg | KLF2 | 1.561 | (0.875–2.247) | 6.56e-05 | 0.000525 |
| GSE151648 | Post vs Pre IRI neg | NOS3 | 1.011 | (0.504–1.517) | 0.00034 | 0.0011 |
| GSE151648 | Post vs Pre IRI neg | NT5E | -0.128 | (-0.234—0.021) | 0.0237 | 0.0473 |
| GSE151648 | Post vs Pre IRI neg | OPRM1 | -0.000 | (——) | 1.0000 | 1.0000 |
| GSE151648 | Post x IRI pos Interaction | ADA | -0.193 | (-0.664–0.277) | 0.4245 | 1.0000 |
| GSE151648 | Post x IRI pos Interaction | ADRA1A | -0.055 | (-0.329–0.218) | 0.6935 | 1.0000 |
| GSE151648 | Post x IRI pos Interaction | CACNA1C | 0.033 | (-0.554–0.620) | 0.9128 | 1.0000 |
| GSE151648 | Post x IRI pos Interaction | ENTPD1 | -0.022 | (-0.402–0.357) | 0.9081 | 1.0000 |
| GSE151648 | Post x IRI pos Interaction | KLF2 | -0.094 | (-1.008–0.820) | 0.8414 | 1.0000 |
| GSE151648 | Post x IRI pos Interaction | NOS3 | 0.511 | (-0.159–1.181) | 0.1426 | 1.0000 |
| GSE151648 | Post x IRI pos Interaction | NT5E | -0.080 | (-0.221–0.061) | 0.2739 | 1.0000 |
| GSE151648 | Post x IRI pos Interaction | OPRM1 | 0.000 | (——) | 1.0000 | 1.0000 |

Whole-genome and additional lineage targets are in the companion count-model outputs. Zero-count *OPRM1* in both bulk datasets was uninformative. Median hepatocyte *OPRM1* CPM was 3.23 in controls, 8.80 in MASH and 7.83 in pooled MASLD. The eight GSE151648 interaction FDRs were 1.0.

#### Flow, solver verification and physiological scenarios

**Table S7.** Direct pulsatile results, model checks and all 352 lumped scenarios.

| S7A. Case | $S$ | CO | MAP | LHA flow | Change % | RHA flow | Change % |
|---|---:|---:|---:|---:|---:|---:|---:|
| Compressed only | 0.5 | 5.58 | 73.05 | 123.57 | 0.0 | 235.51 | 0.0 |
| Fixed output, reserve on | 0.5 | 5.58 | 59.99 | 118.86 | -3.81 | 228.23 | -3.09 |
| Fixed output, reserve off | 0.5 | 5.58 | 60.19 | 99.02 | -19.87 | 229.85 | -2.4 |
| Fixed output + NE | 0.5 | 5.58 | 68.73 | 95.03 | -23.1 | 179.21 | -23.91 |
| SYS_iso matched | 0.5 | 5.58 | 68.73 | 137.49 | 11.26 | 264.71 | 12.4 |
| MAP clamp | 0.5 | 6.941 | 73.0 | 144.36 | 16.82 | 277.96 | 18.02 |
| Severe compression only | 0.75 | 5.58 | 73.3 | 102.12 | 0.0 | 237.13 | 0.0 |

*Table S7, continued*

| S7A. Case | $S$ | CO | MAP | LHA flow | Change % | RHA flow | Change % |
|---|---|---|---|---|---|---|---|
| Severe, reserve off | 0.75 | 5.58 | 60.35 | 83.73 | -18.01 | 231.83 | -2.24 |

CO in L $min^{-1}$, MAP in mm Hg and flows in mL $min^{-1}$. Each percent change refers to the compressed baseline at the same $S$.

**S7B. Pulsatile wall, port and mass checks**

| Case | Throat drop | TAWSS throat/left/right | OSI left/right | Port % | Mass % |
|---|---|---|---|---|---|
| Compressed only | 4.105 | 11.408/4.837/7.247 | 0.00528/4e-05 | 0.031 | 0.2055 |
| Fixed output, reserve on | 3.881 | 10.875/4.538/6.954 | 0.005229/4.1e-05 | 0.029 | 0.2085 |
| Fixed output, reserve off | 2.883 | 8.838/3.525/6.997 | 0.003512/3.7e-05 | 0.028 | 0.2002 |
| Fixed output + NE | 2.846 | 8.196/3.228/5.089 | 0.002452/3.4e-05 | 0.028 | 0.2222 |
| SYS_iso matched | 4.757 | 13.06/5.872/8.462 | 0.005129/4.4e-05 | 0.032 | 0.1856 |
| MAP clamp | 5.111 | 13.92/6.498/9.043 | 0.00488/5e-05 | 0.03 | 0.1714 |
| Severe compression only | 14.952 | 16.248/4.786/7.269 | 0.009445/4.4e-05 | 0.267 | 0.2447 |
| Severe, reserve off | 10.528 | 13.055/3.354/7.023 | 0.017009/4.3e-05 | 0.037 | 0.1986 |

Pressure drop is static and in mm Hg. TAWSS is in Pa. The left wall region is post-stenotic and right is its homologue. Port and mass refer to fractional residuals. Inter-beat criteria were below 1% for the specified flow, pressure and TAWSS metrics and below 0.0005 absolute for left post-stenotic OSI.

**S7C. Single-region lumped perturbations**

| Perturbation | MAP | LHA flow | RHA flow | LHA change % | RHA change % |
|---|---|---|---|---|---|
| Systemic-only (-20%) | 61.72 | 110.23 | 212.09 | -15.47 | -15.98 |
| Splanchnic-only (-20%) | 71.47 | 125.27 | 241.85 | -3.93 | -4.19 |
| Hepatic-only equal (-20%) | 72.08 | 154.67 | 306.29 | 18.62 | 21.34 |
| Hepatic-only RHA (-20%, r=0) | 72.38 | 128.25 | 308.72 | -1.64 | 22.31 |
| Reversal control (LHA -20% only) | 72.74 | 157.2 | 250.41 | 20.56 | -0.8 |

**S7D. Full lumped scenario sweep**

| Row | HABR | Support | Pressor | $S$ | $d$ | $r$ | MAP | CO | LHA | RHA | $\Delta$L % | $\Delta$R % |
|---|---|---|---|---|---|---|---|---|---|---|---|---|
| 1 | On | CO | None | 0.0 | 0.0 | 1.0 | 73.0 | 5.58 | 135.45 | 251.55 | 0.0 | 0.0 |
| 2 | On | CO | None | 0.0 | 0.1 | 0.0 | 66.6 | 5.58 | 121.9 | 250.48 | -10.0 | -0.42 |
| 3 | On | CO | T2 | 0.0 | 0.1 | 0.0 | 76.47 | 5.58 | 92.8 | 189.72 | -31.48 | -24.58 |
| 4 | On | CO | SYS iso | 0.0 | 0.1 | 0.0 | 76.47 | 5.58 | 141.82 | 292.26 | 4.7 | 16.18 |
| 5 | On | CO | MAP clamp | 0.0 | 0.1 | 0.0 | 76.47 | 6.5 | 140.2 | 288.73 | 3.51 | 14.78 |
| 6 | On | CO | None | 0.0 | 0.1 | 0.25 | 66.57 | 5.58 | 124.77 | 250.27 | -7.89 | -0.51 |
| 7 | On | CO | T2 | 0.0 | 0.1 | 0.25 | 76.45 | 5.58 | 95.06 | 189.6 | -29.82 | -24.63 |

*S7D. Full lumped scenario sweep, continued*

| Row | HABR | Support | Pressor | $S$ | $d$ | $r$ | MAP | CO | LHA | RHA | ΔL % | ΔR % |
|---|---|---|---|---|---|---|---|---|---|---|---|---|
| 8 | On | CO | SYS iso | 0.0 | 0.1 | 0.25 | 76.45 | 5.58 | 145.16 | 292.03 | 7.17 | 16.09 |
| 9 | On | CO | MAP clamp | 0.0 | 0.1 | 0.25 | 76.45 | 6.5 | 143.5 | 288.51 | 5.94 | 14.69 |
| 10 | On | CO | None | 0.0 | 0.1 | 0.5 | 66.54 | 5.58 | 127.77 | 250.04 | -5.67 | -0.6 |
| 11 | On | CO | T2 | 0.0 | 0.1 | 0.5 | 76.42 | 5.58 | 97.44 | 189.47 | -28.07 | -24.68 |
| 12 | On | CO | SYS iso | 0.0 | 0.1 | 0.5 | 76.42 | 5.58 | 148.65 | 291.78 | 9.75 | 15.99 |
| 13 | On | CO | MAP clamp | 0.0 | 0.1 | 0.5 | 76.42 | 6.501 | 146.95 | 288.28 | 8.49 | 14.6 |
| 14 | On | CO | None | 0.0 | 0.1 | 1.0 | 66.47 | 5.58 | 134.22 | 249.55 | -0.91 | -0.8 |
| 15 | On | CO | T2 | 0.0 | 0.1 | 1.0 | 76.36 | 5.58 | 102.55 | 189.18 | -24.29 | -24.79 |
| 16 | On | CO | SYS iso | 0.0 | 0.1 | 1.0 | 76.36 | 5.58 | 156.16 | 291.26 | 15.29 | 15.78 |
| 17 | On | CO | MAP clamp | 0.0 | 0.1 | 1.0 | 76.36 | 6.502 | 154.36 | 287.78 | 13.96 | 14.4 |
| 18 | On | CO | None | 0.0 | 0.2 | 0.0 | 60.17 | 5.58 | 108.29 | 248.98 | -20.05 | -1.02 |
| 19 | On | CO | T2 | 0.0 | 0.2 | 0.0 | 68.92 | 5.58 | 82.41 | 188.98 | -39.16 | -24.87 |
| 20 | On | CO | SYS iso | 0.0 | 0.2 | 0.0 | 68.92 | 5.58 | 125.92 | 290.37 | -7.03 | 15.43 |
| 21 | On | CO | MAP clamp | 0.0 | 0.2 | 0.0 | 68.92 | 6.494 | 124.48 | 286.78 | -8.1 | 14.01 |
| 22 | On | CO | None | 0.0 | 0.2 | 0.25 | 60.12 | 5.58 | 113.52 | 248.58 | -16.19 | -1.18 |
| 23 | On | CO | T2 | 0.0 | 0.2 | 0.25 | 68.87 | 5.58 | 86.53 | 188.75 | -36.11 | -24.97 |
| 24 | On | CO | SYS iso | 0.0 | 0.2 | 0.25 | 68.87 | 5.58 | 132.01 | 289.93 | -2.54 | 15.26 |
| 25 | On | CO | MAP clamp | 0.0 | 0.2 | 0.25 | 68.87 | 6.495 | 130.5 | 286.37 | -3.66 | 13.84 |
| 26 | On | CO | None | 0.0 | 0.2 | 0.5 | 60.06 | 5.58 | 119.28 | 248.13 | -11.94 | -1.36 |
| 27 | On | CO | T2 | 0.0 | 0.2 | 0.5 | 68.83 | 5.58 | 91.09 | 188.49 | -32.75 | -25.07 |
| 28 | On | CO | SYS iso | 0.0 | 0.2 | 0.5 | 68.83 | 5.58 | 138.71 | 289.45 | 2.41 | 15.07 |
| 29 | On | CO | MAP clamp | 0.0 | 0.2 | 0.5 | 68.83 | 6.496 | 137.12 | 285.91 | 1.23 | 13.66 |
| 30 | On | CO | None | 0.0 | 0.2 | 1.0 | 59.94 | 5.58 | 132.71 | 247.09 | -2.03 | -1.77 |
| 31 | On | CO | T2 | 0.0 | 0.2 | 1.0 | 68.71 | 5.58 | 101.78 | 187.89 | -24.86 | -25.31 |
| 32 | On | CO | SYS iso | 0.0 | 0.2 | 1.0 | 68.71 | 5.58 | 154.33 | 288.32 | 13.94 | 14.62 |
| 33 | On | CO | MAP clamp | 0.0 | 0.2 | 1.0 | 68.71 | 6.499 | 152.54 | 284.84 | 12.61 | 13.24 |
| 34 | On | CO | None | 0.0 | 0.3 | 0.0 | 53.7 | 5.58 | 94.62 | 246.87 | -30.14 | -1.86 |
| 35 | On | CO | T2 | 0.0 | 0.3 | 0.0 | 61.33 | 5.58 | 71.99 | 187.92 | -46.85 | -25.29 |
| 36 | On | CO | SYS iso | 0.0 | 0.3 | 0.0 | 61.33 | 5.58 | 109.97 | 287.76 | -18.81 | 14.4 |
| 37 | On | CO | MAP clamp | 0.0 | 0.3 | 0.0 | 61.33 | 6.488 | 108.7 | 284.12 | -19.75 | 12.95 |
| 38 | On | CO | None | 0.0 | 0.3 | 0.25 | 53.64 | 5.58 | 101.68 | 246.31 | -24.93 | -2.08 |
| 39 | On | CO | T2 | 0.0 | 0.3 | 0.25 | 61.28 | 5.58 | 77.55 | 187.6 | -42.75 | -25.42 |
| 40 | On | CO | SYS iso | 0.0 | 0.3 | 0.25 | 61.28 | 5.58 | 118.18 | 287.15 | -12.75 | 14.15 |
| 41 | On | CO | MAP clamp | 0.0 | 0.3 | 0.25 | 61.28 | 6.489 | 116.81 | 283.55 | -13.76 | 12.72 |
| 42 | On | CO | None | 0.0 | 0.3 | 0.5 | 53.58 | 5.58 | 109.86 | 245.66 | -18.89 | -2.34 |
| 43 | On | CO | T2 | 0.0 | 0.3 | 0.5 | 61.22 | 5.58 | 84.02 | 187.22 | -37.97 | -25.57 |
| 44 | On | CO | SYS iso | 0.0 | 0.3 | 0.5 | 61.22 | 5.58 | 127.69 | 286.45 | -5.73 | 13.87 |
| 45 | On | CO | MAP clamp | 0.0 | 0.3 | 0.5 | 61.22 | 6.491 | 126.21 | 282.87 | -6.83 | 12.45 |
| 46 | On | CO | None | 0.0 | 0.3 | 1.0 | 53.41 | 5.58 | 130.82 | 243.99 | -3.42 | -3.01 |
| 47 | On | CO | T2 | 0.0 | 0.3 | 1.0 | 61.06 | 5.58 | 100.81 | 186.25 | -25.57 | -25.96 |
| 48 | On | CO | SYS iso | 0.0 | 0.3 | 1.0 | 61.06 | 5.58 | 152.03 | 284.64 | 12.24 | 13.15 |
| 49 | On | CO | MAP clamp | 0.0 | 0.3 | 1.0 | 61.06 | 6.495 | 150.25 | 281.15 | 10.93 | 11.77 |
| 50 | On | CO | None | 0.25 | 0.0 | 1.0 | 73.02 | 5.58 | 133.99 | 251.8 | 0.0 | 0.0 |

*S7D. Full lumped scenario sweep, continued*

| Row | HABR | Support | Pressor | $S$ | $d$ | $r$ | MAP | CO | LHA | RHA | ΔL % | ΔR % |
|---|---|---|---|---|---|---|---|---|---|---|---|---|
| 51 | On | CO | None | 0.25 | 0.1 | 0.0 | 66.61 | 5.58 | 120.69 | 250.73 | -9.92 | -0.42 |
| 52 | On | CO | T2 | 0.25 | 0.1 | 0.0 | 76.48 | 5.58 | 92.32 | 189.83 | -31.1 | -24.61 |
| 53 | On | CO | SYS iso | 0.25 | 0.1 | 0.0 | 76.48 | 5.58 | 140.22 | 292.53 | 4.65 | 16.17 |
| 54 | On | CO | MAP clamp | 0.25 | 0.1 | 0.0 | 76.48 | 6.499 | 138.65 | 288.99 | 3.48 | 14.77 |
| 55 | On | CO | None | 0.25 | 0.1 | 0.25 | 66.58 | 5.58 | 123.48 | 250.52 | -7.85 | -0.51 |
| 56 | On | CO | T2 | 0.25 | 0.1 | 0.25 | 76.45 | 5.58 | 94.55 | 189.7 | -29.44 | -24.66 |
| 57 | On | CO | SYS iso | 0.25 | 0.1 | 0.25 | 76.45 | 5.58 | 143.45 | 292.3 | 7.06 | 16.08 |
| 58 | On | CO | MAP clamp | 0.25 | 0.1 | 0.25 | 76.45 | 6.499 | 141.84 | 288.77 | 5.86 | 14.68 |
| 59 | On | CO | None | 0.25 | 0.1 | 0.5 | 66.55 | 5.58 | 126.39 | 250.3 | -5.67 | -0.6 |
| 60 | On | CO | T2 | 0.25 | 0.1 | 0.5 | 76.42 | 5.58 | 96.88 | 189.57 | -27.7 | -24.71 |
| 61 | On | CO | SYS iso | 0.25 | 0.1 | 0.5 | 76.42 | 5.58 | 146.83 | 292.06 | 9.58 | 15.99 |
| 62 | On | CO | MAP clamp | 0.25 | 0.1 | 0.5 | 76.42 | 6.5 | 145.18 | 288.55 | 8.35 | 14.59 |
| 63 | On | CO | None | 0.25 | 0.1 | 1.0 | 66.49 | 5.58 | 132.64 | 249.83 | -1.01 | -0.78 |
| 64 | On | CO | T2 | 0.25 | 0.1 | 1.0 | 76.36 | 5.58 | 101.91 | 189.3 | -23.94 | -24.82 |
| 65 | On | CO | SYS iso | 0.25 | 0.1 | 1.0 | 76.36 | 5.58 | 154.06 | 291.55 | 14.98 | 15.79 |
| 66 | On | CO | MAP clamp | 0.25 | 0.1 | 1.0 | 76.36 | 6.501 | 152.33 | 288.06 | 13.69 | 14.4 |
| 67 | On | CO | None | 0.25 | 0.2 | 0.0 | 60.17 | 5.58 | 107.31 | 249.23 | -19.91 | -1.02 |
| 68 | On | CO | T2 | 0.25 | 0.2 | 0.0 | 68.92 | 5.58 | 82.02 | 189.09 | -38.79 | -24.9 |
| 69 | On | CO | SYS iso | 0.25 | 0.2 | 0.0 | 68.92 | 5.58 | 124.63 | 290.64 | -6.98 | 15.43 |
| 70 | On | CO | MAP clamp | 0.25 | 0.2 | 0.0 | 68.92 | 6.493 | 123.23 | 287.05 | -8.03 | 14.0 |
| 71 | On | CO | None | 0.25 | 0.2 | 0.25 | 60.13 | 5.58 | 112.41 | 248.84 | -16.11 | -1.18 |
| 72 | On | CO | T2 | 0.25 | 0.2 | 0.25 | 68.88 | 5.58 | 86.09 | 188.86 | -35.75 | -25.0 |
| 73 | On | CO | SYS iso | 0.25 | 0.2 | 0.25 | 68.88 | 5.58 | 130.54 | 290.22 | -2.57 | 15.26 |
| 74 | On | CO | MAP clamp | 0.25 | 0.2 | 0.25 | 68.88 | 6.494 | 129.07 | 286.65 | -3.67 | 13.84 |
| 75 | On | CO | None | 0.25 | 0.2 | 0.5 | 60.07 | 5.58 | 118.0 | 248.4 | -11.93 | -1.35 |
| 76 | On | CO | T2 | 0.25 | 0.2 | 0.5 | 68.83 | 5.58 | 90.57 | 188.61 | -32.41 | -25.1 |
| 77 | On | CO | SYS iso | 0.25 | 0.2 | 0.5 | 68.83 | 5.58 | 137.02 | 289.75 | 2.26 | 15.07 |
| 78 | On | CO | MAP clamp | 0.25 | 0.2 | 0.5 | 68.83 | 6.495 | 135.48 | 286.2 | 1.11 | 13.66 |
| 79 | On | CO | None | 0.25 | 0.2 | 1.0 | 59.96 | 5.58 | 130.99 | 247.39 | -2.24 | -1.75 |
| 80 | On | CO | T2 | 0.25 | 0.2 | 1.0 | 68.72 | 5.58 | 101.08 | 188.02 | -24.56 | -25.33 |
| 81 | On | CO | SYS iso | 0.25 | 0.2 | 1.0 | 68.72 | 5.58 | 152.05 | 288.65 | 13.47 | 14.64 |
| 82 | On | CO | MAP clamp | 0.25 | 0.2 | 1.0 | 68.72 | 6.498 | 150.33 | 285.16 | 12.19 | 13.25 |
| 83 | On | CO | None | 0.25 | 0.3 | 0.0 | 53.7 | 5.58 | 93.85 | 247.13 | -29.96 | -1.85 |
| 84 | On | CO | T2 | 0.25 | 0.3 | 0.0 | 61.34 | 5.58 | 71.68 | 188.04 | -46.5 | -25.32 |
| 85 | On | CO | SYS iso | 0.25 | 0.3 | 0.0 | 61.34 | 5.58 | 108.96 | 288.05 | -18.68 | 14.4 |
| 86 | On | CO | MAP clamp | 0.25 | 0.3 | 0.0 | 61.34 | 6.488 | 107.72 | 284.41 | -19.61 | 12.95 |
| 87 | On | CO | None | 0.25 | 0.3 | 0.25 | 53.65 | 5.58 | 100.74 | 246.58 | -24.82 | -2.07 |
| 88 | On | CO | T2 | 0.25 | 0.3 | 0.25 | 61.29 | 5.58 | 77.17 | 187.72 | -42.41 | -25.45 |
| 89 | On | CO | SYS iso | 0.25 | 0.3 | 0.25 | 61.29 | 5.58 | 116.94 | 287.46 | -12.72 | 14.16 |
| 90 | On | CO | MAP clamp | 0.25 | 0.3 | 0.25 | 61.29 | 6.489 | 115.61 | 283.84 | -13.72 | 12.72 |
| 91 | On | CO | None | 0.25 | 0.3 | 0.5 | 53.58 | 5.58 | 108.7 | 245.94 | -18.88 | -2.33 |
| 92 | On | CO | T2 | 0.25 | 0.3 | 0.5 | 61.23 | 5.58 | 83.54 | 187.35 | -37.65 | -25.6 |
| 93 | On | CO | SYS iso | 0.25 | 0.3 | 0.5 | 61.23 | 5.58 | 126.16 | 286.77 | -5.85 | 13.89 |

*S7D. Full lumped scenario sweep, continued*

| Row | HABR | Support | Pressor | $S$ | $d$ | $r$ | MAP | CO | LHA | RHA | ΔL % | ΔR % |
|---|---|---|---|---|---|---|---|---|---|---|---|---|
| 94 | On | CO | MAP clamp | 0.25 | 0.3 | 0.5 | 61.23 | 6.49 | 124.72 | 283.18 | -6.92 | 12.46 |
| 95 | On | CO | None | 0.25 | 0.3 | 1.0 | 53.42 | 5.58 | 128.94 | 244.33 | -3.77 | -2.97 |
| 96 | On | CO | T2 | 0.25 | 0.3 | 1.0 | 61.07 | 5.58 | 100.03 | 186.39 | -25.35 | -25.98 |
| 97 | On | CO | SYS iso | 0.25 | 0.3 | 1.0 | 61.07 | 5.58 | 149.54 | 285.01 | 11.61 | 13.19 |
| 98 | On | CO | MAP clamp | 0.25 | 0.3 | 1.0 | 61.07 | 6.494 | 147.84 | 281.51 | 10.34 | 11.8 |
| 99 | On | CO | None | 0.5 | 0.0 | 1.0 | 73.05 | 5.58 | 130.4 | 252.42 | 0.0 | 0.0 |
| 100 | On | CO | None | 0.5 | 0.1 | 0.0 | 66.64 | 5.58 | 117.64 | 251.35 | -9.78 | -0.42 |
| 101 | On | CO | T2 | 0.5 | 0.1 | 0.0 | 76.49 | 5.58 | 90.98 | 190.09 | -30.22 | -24.69 |
| 102 | On | CO | SYS iso | 0.5 | 0.1 | 0.0 | 76.49 | 5.58 | 136.32 | 293.19 | 4.55 | 16.15 |
| 103 | On | CO | MAP clamp | 0.5 | 0.1 | 0.0 | 76.49 | 6.497 | 134.86 | 289.63 | 3.43 | 14.74 |
| 104 | On | CO | None | 0.5 | 0.1 | 0.25 | 66.61 | 5.58 | 120.24 | 251.15 | -7.79 | -0.5 |
| 105 | On | CO | T2 | 0.5 | 0.1 | 0.25 | 76.47 | 5.58 | 93.13 | 189.97 | -28.58 | -24.74 |
| 106 | On | CO | SYS iso | 0.5 | 0.1 | 0.25 | 76.47 | 5.58 | 139.32 | 292.98 | 6.84 | 16.07 |
| 107 | On | CO | MAP clamp | 0.5 | 0.1 | 0.25 | 76.47 | 6.497 | 137.83 | 289.42 | 5.7 | 14.66 |
| 108 | On | CO | None | 0.5 | 0.1 | 0.5 | 66.58 | 5.58 | 122.96 | 250.94 | -5.7 | -0.58 |
| 109 | On | CO | T2 | 0.5 | 0.1 | 0.5 | 76.44 | 5.58 | 95.37 | 189.84 | -26.86 | -24.79 |
| 110 | On | CO | SYS iso | 0.5 | 0.1 | 0.5 | 76.44 | 5.58 | 142.44 | 292.75 | 9.24 | 15.98 |
| 111 | On | CO | MAP clamp | 0.5 | 0.1 | 0.5 | 76.44 | 6.498 | 140.92 | 289.21 | 8.07 | 14.58 |
| 112 | On | CO | None | 0.5 | 0.1 | 1.0 | 66.52 | 5.58 | 128.76 | 250.5 | -1.25 | -0.76 |
| 113 | On | CO | T2 | 0.5 | 0.1 | 1.0 | 76.38 | 5.58 | 100.2 | 189.58 | -23.16 | -24.9 |
| 114 | On | CO | SYS iso | 0.5 | 0.1 | 1.0 | 76.38 | 5.58 | 149.11 | 292.27 | 14.35 | 15.79 |
| 115 | On | CO | MAP clamp | 0.5 | 0.1 | 1.0 | 76.38 | 6.499 | 147.52 | 288.75 | 13.13 | 14.39 |
| 116 | On | CO | None | 0.5 | 0.2 | 0.0 | 60.19 | 5.58 | 104.76 | 249.86 | -19.66 | -1.01 |
| 117 | On | CO | T2 | 0.5 | 0.2 | 0.0 | 68.93 | 5.58 | 80.9 | 189.36 | -37.96 | -24.98 |
| 118 | On | CO | SYS iso | 0.5 | 0.2 | 0.0 | 68.93 | 5.58 | 121.39 | 291.33 | -6.9 | 15.42 |
| 119 | On | CO | MAP clamp | 0.5 | 0.2 | 0.0 | 68.93 | 6.492 | 120.08 | 287.71 | -7.91 | 13.98 |
| 120 | On | CO | None | 0.5 | 0.2 | 0.25 | 60.15 | 5.58 | 109.54 | 249.48 | -15.99 | -1.16 |
| 121 | On | CO | T2 | 0.5 | 0.2 | 0.25 | 68.89 | 5.58 | 84.82 | 189.14 | -34.95 | -25.07 |
| 122 | On | CO | SYS iso | 0.5 | 0.2 | 0.25 | 68.89 | 5.58 | 126.9 | 290.92 | -2.68 | 15.26 |
| 123 | On | CO | MAP clamp | 0.5 | 0.2 | 0.25 | 68.89 | 6.493 | 125.53 | 287.33 | -3.73 | 13.83 |
| 124 | On | CO | None | 0.5 | 0.2 | 0.5 | 60.1 | 5.58 | 114.77 | 249.07 | -11.99 | -1.32 |
| 125 | On | CO | T2 | 0.5 | 0.2 | 0.5 | 68.84 | 5.58 | 89.14 | 188.9 | -31.64 | -25.16 |
| 126 | On | CO | SYS iso | 0.5 | 0.2 | 0.5 | 68.84 | 5.58 | 132.91 | 290.48 | 1.93 | 15.08 |
| 127 | On | CO | MAP clamp | 0.5 | 0.2 | 0.5 | 68.84 | 6.494 | 131.48 | 286.9 | 0.83 | 13.66 |
| 128 | On | CO | None | 0.5 | 0.2 | 1.0 | 59.99 | 5.58 | 126.79 | 248.14 | -2.77 | -1.69 |
| 129 | On | CO | T2 | 0.5 | 0.2 | 1.0 | 68.73 | 5.58 | 99.19 | 188.33 | -23.93 | -25.39 |
| 130 | On | CO | SYS iso | 0.5 | 0.2 | 1.0 | 68.73 | 5.58 | 146.69 | 289.45 | 12.5 | 14.67 |
| 131 | On | CO | MAP clamp | 0.5 | 0.2 | 1.0 | 68.73 | 6.495 | 145.13 | 285.93 | 11.3 | 13.28 |
| 132 | On | CO | None | 0.5 | 0.3 | 0.0 | 53.72 | 5.58 | 91.76 | 247.77 | -29.63 | -1.84 |
| 133 | On | CO | T2 | 0.5 | 0.3 | 0.0 | 61.34 | 5.58 | 70.76 | 188.33 | -45.73 | -25.39 |
| 134 | On | CO | SYS iso | 0.5 | 0.3 | 0.0 | 61.34 | 5.58 | 106.33 | 288.77 | -18.46 | 14.4 |
| 135 | On | CO | MAP clamp | 0.5 | 0.3 | 0.0 | 61.34 | 6.486 | 105.16 | 285.1 | -19.35 | 12.95 |
| 136 | On | CO | None | 0.5 | 0.3 | 0.25 | 53.66 | 5.58 | 98.26 | 247.25 | -24.65 | -2.05 |

*S7D. Full lumped scenario sweep, continued*

| Row | HABR | Support | Pressor | $S$ | $d$ | $r$ | MAP | CO | LHA | RHA | ΔL % | ΔR % |
|---|---|---|---|---|---|---|---|---|---|---|---|---|
| 137 | On | CO | T2 | 0.5 | 0.3 | 0.25 | 61.29 | 5.58 | 76.07 | 188.02 | -41.67 | -25.51 |
| 138 | On | CO | SYS iso | 0.5 | 0.3 | 0.25 | 61.29 | 5.58 | 113.8 | 288.2 | -12.72 | 14.18 |
| 139 | On | CO | MAP clamp | 0.5 | 0.3 | 0.25 | 61.29 | 6.488 | 112.56 | 284.56 | -13.68 | 12.73 |
| 140 | On | CO | None | 0.5 | 0.3 | 0.5 | 53.6 | 5.58 | 105.7 | 246.66 | -18.94 | -2.28 |
| 141 | On | CO | T2 | 0.5 | 0.3 | 0.5 | 61.24 | 5.58 | 82.21 | 187.66 | -36.96 | -25.65 |
| 142 | On | CO | SYS iso | 0.5 | 0.3 | 0.5 | 61.24 | 5.58 | 122.36 | 287.55 | -6.16 | 13.92 |
| 143 | On | CO | MAP clamp | 0.5 | 0.3 | 0.5 | 61.24 | 6.489 | 121.03 | 283.94 | -7.18 | 12.49 |
| 144 | On | CO | None | 0.5 | 0.3 | 1.0 | 53.46 | 5.58 | 124.35 | 245.16 | -4.64 | -2.87 |
| 145 | On | CO | T2 | 0.5 | 0.3 | 1.0 | 61.09 | 5.58 | 97.94 | 186.75 | -24.89 | -26.02 |
| 146 | On | CO | SYS iso | 0.5 | 0.3 | 1.0 | 61.09 | 5.58 | 143.72 | 285.91 | 10.22 | 13.27 |
| 147 | On | CO | MAP clamp | 0.5 | 0.3 | 1.0 | 61.09 | 6.491 | 142.18 | 282.37 | 9.04 | 11.87 |
| 148 | On | CO | None | 0.75 | 0.0 | 1.0 | 73.3 | 5.58 | 110.51 | 252.05 | 0.0 | 0.0 |
| 149 | On | CO | None | 0.75 | 0.1 | 0.0 | 66.84 | 5.58 | 100.51 | 250.62 | -9.05 | -0.57 |
| 150 | On | CO | T2 | 0.75 | 0.1 | 0.0 | 76.61 | 5.58 | 82.62 | 189.64 | -25.24 | -24.76 |
| 151 | On | CO | SYS iso | 0.75 | 0.1 | 0.0 | 76.61 | 5.58 | 114.96 | 291.82 | 4.02 | 15.78 |
| 152 | On | CO | MAP clamp | 0.75 | 0.1 | 0.0 | 76.61 | 6.485 | 113.99 | 288.25 | 3.15 | 14.36 |
| 153 | On | CO | None | 0.75 | 0.1 | 0.25 | 66.82 | 5.58 | 102.26 | 250.49 | -7.47 | -0.62 |
| 154 | On | CO | T2 | 0.75 | 0.1 | 0.25 | 76.59 | 5.58 | 84.29 | 189.55 | -23.73 | -24.8 |
| 155 | On | CO | SYS iso | 0.75 | 0.1 | 0.25 | 76.59 | 5.58 | 116.89 | 291.67 | 5.77 | 15.72 |
| 156 | On | CO | MAP clamp | 0.75 | 0.1 | 0.25 | 76.59 | 6.485 | 115.92 | 288.11 | 4.89 | 14.3 |
| 157 | On | CO | None | 0.75 | 0.1 | 0.5 | 66.8 | 5.58 | 104.05 | 250.36 | -5.84 | -0.67 |
| 158 | On | CO | T2 | 0.75 | 0.1 | 0.5 | 76.56 | 5.58 | 86.03 | 189.45 | -22.15 | -24.84 |
| 159 | On | CO | SYS iso | 0.75 | 0.1 | 0.5 | 76.56 | 5.58 | 118.88 | 291.51 | 7.57 | 15.66 |
| 160 | On | CO | MAP clamp | 0.75 | 0.1 | 0.5 | 76.56 | 6.485 | 117.91 | 287.96 | 6.69 | 14.24 |
| 161 | On | CO | None | 0.75 | 0.1 | 1.0 | 66.76 | 5.58 | 107.82 | 250.07 | -2.44 | -0.79 |
| 162 | On | CO | T2 | 0.75 | 0.1 | 1.0 | 76.52 | 5.58 | 89.71 | 189.25 | -18.82 | -24.92 |
| 163 | On | CO | SYS iso | 0.75 | 0.1 | 1.0 | 76.52 | 5.58 | 123.05 | 291.18 | 11.34 | 15.52 |
| 164 | On | CO | MAP clamp | 0.75 | 0.1 | 1.0 | 76.52 | 6.485 | 122.05 | 287.64 | 10.44 | 14.12 |
| 165 | On | CO | None | 0.75 | 0.2 | 0.0 | 60.35 | 5.58 | 90.28 | 248.74 | -18.31 | -1.31 |
| 166 | On | CO | T2 | 0.75 | 0.2 | 0.0 | 69.02 | 5.58 | 73.86 | 188.75 | -33.16 | -25.11 |
| 167 | On | CO | SYS iso | 0.75 | 0.2 | 0.0 | 69.02 | 5.58 | 103.36 | 289.54 | -6.48 | 14.87 |
| 168 | On | CO | MAP clamp | 0.75 | 0.2 | 0.0 | 69.02 | 6.481 | 102.46 | 285.93 | -7.28 | 13.44 |
| 169 | On | CO | None | 0.75 | 0.2 | 0.25 | 60.32 | 5.58 | 93.54 | 248.49 | -15.36 | -1.41 |
| 170 | On | CO | T2 | 0.75 | 0.2 | 0.25 | 68.99 | 5.58 | 76.96 | 188.58 | -30.36 | -25.18 |
| 171 | On | CO | SYS iso | 0.75 | 0.2 | 0.25 | 68.99 | 5.58 | 106.98 | 289.25 | -3.19 | 14.76 |
| 172 | On | CO | MAP clamp | 0.75 | 0.2 | 0.25 | 68.99 | 6.481 | 106.07 | 285.66 | -4.02 | 13.33 |
| 173 | On | CO | None | 0.75 | 0.2 | 0.5 | 60.29 | 5.58 | 97.01 | 248.22 | -12.22 | -1.52 |
| 174 | On | CO | T2 | 0.75 | 0.2 | 0.5 | 68.95 | 5.58 | 80.31 | 188.39 | -27.33 | -25.26 |
| 175 | On | CO | SYS iso | 0.75 | 0.2 | 0.5 | 68.95 | 5.58 | 110.84 | 288.94 | 0.29 | 14.63 |
| 176 | On | CO | MAP clamp | 0.75 | 0.2 | 0.5 | 68.95 | 6.481 | 109.91 | 285.36 | -0.54 | 13.21 |
| 177 | On | CO | None | 0.75 | 0.2 | 1.0 | 60.21 | 5.58 | 104.69 | 247.63 | -5.27 | -1.76 |
| 178 | On | CO | T2 | 0.75 | 0.2 | 1.0 | 68.87 | 5.58 | 87.89 | 187.96 | -20.47 | -25.43 |
| 179 | On | CO | SYS iso | 0.75 | 0.2 | 1.0 | 68.87 | 5.58 | 119.31 | 288.25 | 7.96 | 14.36 |

*S7D. Full lumped scenario sweep, continued*

| Row | HABR | Support | Pressor | $S$ | $d$ | $r$ | MAP | CO | LHA | RHA | ΔL % | ΔR % |
|---|---|---|---|---|---|---|---|---|---|---|---|---|
| 180 | On | CO | MAP clamp | 0.75 | 0.2 | 1.0 | 68.87 | 6.481 | 118.36 | 284.7 | 7.1 | 12.95 |
| 181 | On | CO | None | 0.75 | 0.3 | 0.0 | 53.83 | 5.58 | 79.79 | 246.22 | -27.8 | -2.31 |
| 182 | On | CO | T2 | 0.75 | 0.3 | 0.0 | 61.41 | 5.58 | 64.97 | 187.52 | -41.21 | -25.6 |
| 183 | On | CO | SYS iso | 0.75 | 0.3 | 0.0 | 61.41 | 5.58 | 91.45 | 286.5 | -17.25 | 13.67 |
| 184 | On | CO | MAP clamp | 0.75 | 0.3 | 0.0 | 61.41 | 6.477 | 90.63 | 282.87 | -18.0 | 12.22 |
| 185 | On | CO | None | 0.75 | 0.3 | 0.25 | 53.8 | 5.58 | 84.3 | 245.87 | -23.72 | -2.45 |
| 186 | On | CO | T2 | 0.75 | 0.3 | 0.25 | 61.37 | 5.58 | 69.21 | 187.28 | -37.37 | -25.7 |
| 187 | On | CO | SYS iso | 0.75 | 0.3 | 0.25 | 61.37 | 5.58 | 96.48 | 286.09 | -12.7 | 13.51 |
| 188 | On | CO | MAP clamp | 0.75 | 0.3 | 0.25 | 61.37 | 6.477 | 95.63 | 282.48 | -13.46 | 12.07 |
| 189 | On | CO | None | 0.75 | 0.3 | 0.5 | 53.76 | 5.58 | 89.29 | 245.47 | -19.21 | -2.61 |
| 190 | On | CO | T2 | 0.75 | 0.3 | 0.5 | 61.32 | 5.58 | 74.0 | 187.0 | -33.04 | -25.81 |
| 191 | On | CO | SYS iso | 0.75 | 0.3 | 0.5 | 61.32 | 5.58 | 102.02 | 285.64 | -7.68 | 13.33 |
| 192 | On | CO | MAP clamp | 0.75 | 0.3 | 0.5 | 61.32 | 6.477 | 101.15 | 282.04 | -8.47 | 11.9 |
| 193 | On | CO | None | 0.75 | 0.3 | 1.0 | 53.66 | 5.58 | 100.98 | 244.55 | -8.62 | -2.98 |
| 194 | On | CO | T2 | 0.75 | 0.3 | 1.0 | 61.21 | 5.58 | 85.68 | 186.33 | -22.47 | -26.08 |
| 195 | On | CO | SYS iso | 0.75 | 0.3 | 1.0 | 61.21 | 5.58 | 114.93 | 284.56 | 3.99 | 12.9 |
| 196 | On | CO | MAP clamp | 0.75 | 0.3 | 1.0 | 61.21 | 6.477 | 114.01 | 281.0 | 3.17 | 11.49 |
| 197 | On | MAP | None | 0.0 | 0.0 | 1.0 | 73.0 | 5.58 | 135.45 | 251.55 | 0.0 | 0.0 |
| 198 | On | MAP | None | 0.0 | 0.1 | 0.0 | 73.0 | 6.176 | 133.79 | 275.32 | -1.22 | 9.45 |
| 199 | On | MAP | None | 0.0 | 0.1 | 0.25 | 73.0 | 6.179 | 136.99 | 275.21 | 1.14 | 9.41 |
| 200 | On | MAP | None | 0.0 | 0.1 | 0.5 | 73.0 | 6.182 | 140.35 | 275.1 | 3.61 | 9.36 |
| 201 | On | MAP | None | 0.0 | 0.1 | 1.0 | 73.0 | 6.189 | 147.56 | 274.85 | 8.94 | 9.26 |
| 202 | On | MAP | None | 0.0 | 0.2 | 0.0 | 73.0 | 6.92 | 131.96 | 304.28 | -2.58 | 20.96 |
| 203 | On | MAP | None | 0.0 | 0.2 | 0.25 | 73.0 | 6.926 | 138.42 | 304.04 | 2.19 | 20.87 |
| 204 | On | MAP | None | 0.0 | 0.2 | 0.5 | 73.0 | 6.933 | 145.52 | 303.78 | 7.44 | 20.76 |
| 205 | On | MAP | None | 0.0 | 0.2 | 1.0 | 73.0 | 6.948 | 162.13 | 303.18 | 19.7 | 20.52 |
| 206 | On | MAP | None | 0.0 | 0.3 | 0.0 | 73.0 | 7.874 | 129.89 | 340.37 | -4.1 | 35.31 |
| 207 | On | MAP | None | 0.0 | 0.3 | 0.25 | 73.0 | 7.883 | 139.66 | 339.99 | 3.11 | 35.16 |
| 208 | On | MAP | None | 0.0 | 0.3 | 0.5 | 73.0 | 7.894 | 150.98 | 339.55 | 11.46 | 34.99 |
| 209 | On | MAP | None | 0.0 | 0.3 | 1.0 | 73.0 | 7.921 | 179.99 | 338.44 | 32.88 | 34.54 |
| 210 | On | MAP | None | 0.25 | 0.0 | 1.0 | 73.0 | 5.579 | 133.96 | 251.75 | 0.0 | 0.0 |
| 211 | On | MAP | None | 0.25 | 0.1 | 0.0 | 73.0 | 6.175 | 132.36 | 275.55 | -1.2 | 9.46 |
| 212 | On | MAP | None | 0.25 | 0.1 | 0.25 | 73.0 | 6.178 | 135.46 | 275.45 | 1.11 | 9.41 |
| 213 | On | MAP | None | 0.25 | 0.1 | 0.5 | 73.0 | 6.181 | 138.7 | 275.33 | 3.54 | 9.37 |
| 214 | On | MAP | None | 0.25 | 0.1 | 1.0 | 73.0 | 6.188 | 145.67 | 275.09 | 8.74 | 9.27 |
| 215 | On | MAP | None | 0.25 | 0.2 | 0.0 | 73.0 | 6.919 | 130.57 | 304.55 | -2.53 | 20.97 |
| 216 | On | MAP | None | 0.25 | 0.2 | 0.25 | 73.0 | 6.925 | 136.83 | 304.32 | 2.14 | 20.88 |
| 217 | On | MAP | None | 0.25 | 0.2 | 0.5 | 73.0 | 6.931 | 143.7 | 304.07 | 7.27 | 20.78 |
| 218 | On | MAP | None | 0.25 | 0.2 | 1.0 | 73.0 | 6.946 | 159.66 | 303.49 | 19.18 | 20.55 |
| 219 | On | MAP | None | 0.25 | 0.3 | 0.0 | 73.0 | 7.873 | 128.56 | 340.7 | -4.04 | 35.33 |
| 220 | On | MAP | None | 0.25 | 0.3 | 0.25 | 73.0 | 7.882 | 138.02 | 340.33 | 3.03 | 35.19 |
| 221 | On | MAP | None | 0.25 | 0.3 | 0.5 | 73.0 | 7.892 | 148.95 | 339.91 | 11.18 | 35.02 |
| 222 | On | MAP | None | 0.25 | 0.3 | 1.0 | 73.0 | 7.918 | 176.68 | 338.84 | 31.89 | 34.59 |

*S7D. Full lumped scenario sweep, continued*

| Row | HABR | Support | Pressor | $S$ | $d$ | $r$ | MAP | CO | LHA | RHA | ΔL % | ΔR % |
|---|---|---|---|---|---|---|---|---|---|---|---|---|
| 223 | On | MAP | None | 0.5 | 0.0 | 1.0 | 73.0 | 5.576 | 130.3 | 252.23 | 0.0 | 0.0 |
| 224 | On | MAP | None | 0.5 | 0.1 | 0.0 | 73.0 | 6.172 | 128.8 | 276.11 | -1.16 | 9.47 |
| 225 | On | MAP | None | 0.5 | 0.1 | 0.25 | 73.0 | 6.175 | 131.68 | 276.01 | 1.06 | 9.43 |
| 226 | On | MAP | None | 0.5 | 0.1 | 0.5 | 73.0 | 6.178 | 134.7 | 275.9 | 3.37 | 9.39 |
| 227 | On | MAP | None | 0.5 | 0.1 | 1.0 | 73.0 | 6.184 | 141.14 | 275.68 | 8.31 | 9.3 |
| 228 | On | MAP | None | 0.5 | 0.2 | 0.0 | 73.0 | 6.916 | 127.12 | 305.21 | -2.44 | 21.0 |
| 229 | On | MAP | None | 0.5 | 0.2 | 0.25 | 73.0 | 6.922 | 132.95 | 304.99 | 2.03 | 20.92 |
| 230 | On | MAP | None | 0.5 | 0.2 | 0.5 | 73.0 | 6.928 | 139.31 | 304.76 | 6.91 | 20.83 |
| 231 | On | MAP | None | 0.5 | 0.2 | 1.0 | 73.0 | 6.941 | 153.93 | 304.22 | 18.13 | 20.61 |
| 232 | On | MAP | None | 0.5 | 0.3 | 0.0 | 73.0 | 7.871 | 125.23 | 341.49 | -3.89 | 35.39 |
| 233 | On | MAP | None | 0.5 | 0.3 | 0.25 | 73.0 | 7.879 | 134.04 | 341.15 | 2.87 | 35.25 |
| 234 | On | MAP | None | 0.5 | 0.3 | 0.5 | 73.0 | 7.888 | 144.12 | 340.76 | 10.6 | 35.1 |
| 235 | On | MAP | None | 0.5 | 0.3 | 1.0 | 73.0 | 7.912 | 169.26 | 339.78 | 29.89 | 34.71 |
| 236 | On | MAP | None | 0.75 | 0.0 | 1.0 | 73.0 | 5.555 | 110.09 | 250.98 | 0.0 | 0.0 |
| 237 | On | MAP | None | 0.75 | 0.1 | 0.0 | 73.0 | 6.151 | 109.07 | 274.41 | -0.92 | 9.34 |
| 238 | On | MAP | None | 0.75 | 0.1 | 0.25 | 73.0 | 6.153 | 110.96 | 274.35 | 0.79 | 9.31 |
| 239 | On | MAP | None | 0.75 | 0.1 | 0.5 | 73.0 | 6.155 | 112.91 | 274.28 | 2.56 | 9.28 |
| 240 | On | MAP | None | 0.75 | 0.1 | 1.0 | 73.0 | 6.158 | 116.98 | 274.14 | 6.26 | 9.23 |
| 241 | On | MAP | None | 0.75 | 0.2 | 0.0 | 73.0 | 6.895 | 107.93 | 302.87 | -1.97 | 20.68 |
| 242 | On | MAP | None | 0.75 | 0.2 | 0.25 | 73.0 | 6.899 | 111.74 | 302.73 | 1.5 | 20.62 |
| 243 | On | MAP | None | 0.75 | 0.2 | 0.5 | 73.0 | 6.902 | 115.79 | 302.59 | 5.18 | 20.56 |
| 244 | On | MAP | None | 0.75 | 0.2 | 1.0 | 73.0 | 6.911 | 124.71 | 302.26 | 13.28 | 20.43 |
| 245 | On | MAP | None | 0.75 | 0.3 | 0.0 | 73.0 | 7.849 | 106.61 | 338.23 | -3.16 | 34.76 |
| 246 | On | MAP | None | 0.75 | 0.3 | 0.25 | 73.0 | 7.855 | 112.38 | 338.0 | 2.08 | 34.67 |
| 247 | On | MAP | None | 0.75 | 0.3 | 0.5 | 73.0 | 7.861 | 118.72 | 337.76 | 7.84 | 34.58 |
| 248 | On | MAP | None | 0.75 | 0.3 | 1.0 | 73.0 | 7.874 | 133.4 | 337.2 | 21.17 | 34.35 |
| 249 | Off | CO | None | 0.0 | 0.0 | 1.0 | 73.0 | 5.58 | 135.45 | 251.55 | 0.0 | 0.0 |
| 250 | Off | CO | None | 0.0 | 0.1 | 0.0 | 66.6 | 5.58 | 122.06 | 250.27 | -9.88 | -0.51 |
| 251 | Off | CO | None | 0.0 | 0.1 | 0.25 | 66.57 | 5.58 | 124.89 | 250.08 | -7.8 | -0.58 |
| 252 | Off | CO | None | 0.0 | 0.1 | 0.5 | 66.54 | 5.58 | 127.84 | 249.89 | -5.62 | -0.66 |
| 253 | Off | CO | None | 0.0 | 0.1 | 1.0 | 66.47 | 5.58 | 134.18 | 249.48 | -0.93 | -0.82 |
| 254 | Off | CO | None | 0.0 | 0.2 | 0.0 | 60.17 | 5.58 | 108.57 | 248.54 | -19.85 | -1.2 |
| 255 | Off | CO | None | 0.0 | 0.2 | 0.25 | 60.12 | 5.58 | 113.74 | 248.2 | -16.03 | -1.33 |
| 256 | Off | CO | None | 0.0 | 0.2 | 0.5 | 60.07 | 5.58 | 119.42 | 247.82 | -11.83 | -1.48 |
| 257 | Off | CO | None | 0.0 | 0.2 | 1.0 | 59.94 | 5.58 | 132.64 | 246.94 | -2.08 | -1.83 |
| 258 | Off | CO | None | 0.0 | 0.3 | 0.0 | 53.7 | 5.58 | 94.97 | 246.2 | -29.88 | -2.13 |
| 259 | Off | CO | None | 0.0 | 0.3 | 0.25 | 53.65 | 5.58 | 101.97 | 245.72 | -24.72 | -2.32 |
| 260 | Off | CO | None | 0.0 | 0.3 | 0.5 | 53.58 | 5.58 | 110.05 | 245.16 | -18.75 | -2.54 |
| 261 | Off | CO | None | 0.0 | 0.3 | 1.0 | 53.41 | 5.58 | 130.7 | 243.74 | -3.5 | -3.1 |
| 262 | Off | CO | None | 0.25 | 0.0 | 1.0 | 73.01 | 5.58 | 134.02 | 251.78 | 0.0 | 0.0 |
| 263 | Off | CO | None | 0.25 | 0.1 | 0.0 | 66.61 | 5.58 | 120.87 | 250.5 | -9.81 | -0.51 |
| 264 | Off | CO | None | 0.25 | 0.1 | 0.25 | 66.58 | 5.58 | 123.62 | 250.32 | -7.76 | -0.58 |
| 265 | Off | CO | None | 0.25 | 0.1 | 0.5 | 66.55 | 5.58 | 126.49 | 250.14 | -5.62 | -0.65 |

*S7D. Full lumped scenario sweep, continued*

| Row | HABR | Support | Pressor | $S$ | $d$ | $r$ | MAP | CO | LHA | RHA | ΔL % | ΔR % |
|---|---|---|---|---|---|---|---|---|---|---|---|---|
| 266 | Off | CO | None | 0.25 | 0.1 | 1.0 | 66.49 | 5.58 | 132.63 | 249.74 | -1.03 | -0.81 |
| 267 | Off | CO | None | 0.25 | 0.2 | 0.0 | 60.17 | 5.58 | 107.6 | 248.78 | -19.71 | -1.19 |
| 268 | Off | CO | None | 0.25 | 0.2 | 0.25 | 60.13 | 5.58 | 112.64 | 248.44 | -15.95 | -1.33 |
| 269 | Off | CO | None | 0.25 | 0.2 | 0.5 | 60.08 | 5.58 | 118.16 | 248.08 | -11.83 | -1.47 |
| 270 | Off | CO | None | 0.25 | 0.2 | 1.0 | 59.96 | 5.58 | 130.95 | 247.22 | -2.29 | -1.81 |
| 271 | Off | CO | None | 0.25 | 0.3 | 0.0 | 53.71 | 5.58 | 94.2 | 246.44 | -29.71 | -2.12 |
| 272 | Off | CO | None | 0.25 | 0.3 | 0.25 | 53.65 | 5.58 | 101.03 | 245.97 | -24.61 | -2.31 |
| 273 | Off | CO | None | 0.25 | 0.3 | 0.5 | 53.59 | 5.58 | 108.9 | 245.43 | -18.74 | -2.52 |
| 274 | Off | CO | None | 0.25 | 0.3 | 1.0 | 53.43 | 5.58 | 128.86 | 244.06 | -3.85 | -3.07 |
| 275 | Off | CO | None | 0.5 | 0.0 | 1.0 | 73.05 | 5.58 | 130.48 | 252.35 | 0.0 | 0.0 |
| 276 | Off | CO | None | 0.5 | 0.1 | 0.0 | 66.64 | 5.58 | 117.85 | 251.07 | -9.68 | -0.51 |
| 277 | Off | CO | None | 0.5 | 0.1 | 0.25 | 66.61 | 5.58 | 120.42 | 250.9 | -7.71 | -0.57 |
| 278 | Off | CO | None | 0.5 | 0.1 | 0.5 | 66.58 | 5.58 | 123.1 | 250.73 | -5.65 | -0.64 |
| 279 | Off | CO | None | 0.5 | 0.1 | 1.0 | 66.52 | 5.58 | 128.82 | 250.36 | -1.27 | -0.79 |
| 280 | Off | CO | None | 0.5 | 0.2 | 0.0 | 60.19 | 5.58 | 105.06 | 249.36 | -19.48 | -1.18 |
| 281 | Off | CO | None | 0.5 | 0.2 | 0.25 | 60.15 | 5.58 | 109.8 | 249.05 | -15.85 | -1.31 |
| 282 | Off | CO | None | 0.5 | 0.2 | 0.5 | 60.1 | 5.58 | 114.96 | 248.7 | -11.89 | -1.44 |
| 283 | Off | CO | None | 0.5 | 0.2 | 1.0 | 59.99 | 5.58 | 126.82 | 247.91 | -2.81 | -1.76 |
| 284 | Off | CO | None | 0.5 | 0.3 | 0.0 | 53.72 | 5.58 | 92.12 | 247.05 | -29.39 | -2.1 |
| 285 | Off | CO | None | 0.5 | 0.3 | 0.25 | 53.67 | 5.58 | 98.56 | 246.61 | -24.46 | -2.27 |
| 286 | Off | CO | None | 0.5 | 0.3 | 0.5 | 53.61 | 5.58 | 105.93 | 246.1 | -18.82 | -2.48 |
| 287 | Off | CO | None | 0.5 | 0.3 | 1.0 | 53.46 | 5.58 | 124.35 | 244.83 | -4.7 | -2.98 |
| 288 | Off | CO | None | 0.75 | 0.0 | 1.0 | 73.31 | 5.58 | 110.76 | 251.77 | 0.0 | 0.0 |
| 289 | Off | CO | None | 0.75 | 0.1 | 0.0 | 66.84 | 5.58 | 100.81 | 250.18 | -8.99 | -0.63 |
| 290 | Off | CO | None | 0.75 | 0.1 | 0.25 | 66.82 | 5.58 | 102.54 | 250.07 | -7.43 | -0.68 |
| 291 | Off | CO | None | 0.75 | 0.1 | 0.5 | 66.8 | 5.58 | 104.32 | 249.95 | -5.82 | -0.72 |
| 292 | Off | CO | None | 0.75 | 0.1 | 1.0 | 66.76 | 5.58 | 108.05 | 249.71 | -2.45 | -0.82 |
| 293 | Off | CO | None | 0.75 | 0.2 | 0.0 | 60.35 | 5.58 | 90.6 | 248.12 | -18.2 | -1.45 |
| 294 | Off | CO | None | 0.75 | 0.2 | 0.25 | 60.32 | 5.58 | 93.84 | 247.91 | -15.28 | -1.54 |
| 295 | Off | CO | None | 0.75 | 0.2 | 0.5 | 60.29 | 5.58 | 97.29 | 247.68 | -12.16 | -1.63 |
| 296 | Off | CO | None | 0.75 | 0.2 | 1.0 | 60.22 | 5.58 | 104.9 | 247.18 | -5.29 | -1.83 |
| 297 | Off | CO | None | 0.75 | 0.3 | 0.0 | 53.84 | 5.58 | 80.13 | 245.42 | -27.66 | -2.53 |
| 298 | Off | CO | None | 0.75 | 0.3 | 0.25 | 53.8 | 5.58 | 84.61 | 245.11 | -23.61 | -2.65 |
| 299 | Off | CO | None | 0.75 | 0.3 | 0.5 | 53.76 | 5.58 | 89.57 | 244.77 | -19.14 | -2.78 |
| 300 | Off | CO | None | 0.75 | 0.3 | 1.0 | 53.67 | 5.58 | 101.17 | 243.99 | -8.66 | -3.09 |
| 301 | Off | MAP | None | 0.0 | 0.0 | 1.0 | 73.0 | 5.58 | 135.45 | 251.55 | 0.0 | 0.0 |
| 302 | Off | MAP | None | 0.0 | 0.1 | 0.0 | 73.0 | 6.179 | 134.95 | 277.15 | -0.37 | 10.18 |
| 303 | Off | MAP | None | 0.0 | 0.1 | 0.25 | 73.0 | 6.182 | 138.13 | 277.08 | 1.98 | 10.15 |
| 304 | Off | MAP | None | 0.0 | 0.1 | 0.5 | 73.0 | 6.185 | 141.46 | 277.02 | 4.44 | 10.12 |
| 305 | Off | MAP | None | 0.0 | 0.1 | 1.0 | 73.0 | 6.192 | 148.62 | 276.87 | 9.72 | 10.07 |
| 306 | Off | MAP | None | 0.0 | 0.2 | 0.0 | 73.0 | 6.926 | 134.34 | 308.54 | -0.82 | 22.66 |
| 307 | Off | MAP | None | 0.0 | 0.2 | 0.25 | 73.0 | 6.933 | 140.82 | 308.4 | 3.97 | 22.6 |
| 308 | Off | MAP | None | 0.0 | 0.2 | 0.5 | 73.0 | 6.939 | 147.95 | 308.24 | 9.23 | 22.53 |

*S7D. Full lumped scenario sweep, continued*

| Row | HABR | Support | Pressor | $S$ | $d$ | $r$ | MAP | CO | LHA | RHA | ΔL % | ΔR % |
|---|---|---|---|---|---|---|---|---|---|---|---|---|
| 309 | Off | MAP | None | 0.0 | 0.2 | 1.0 | 73.0 | 6.955 | 164.54 | 307.86 | 21.48 | 22.38 |
| 310 | Off | MAP | None | 0.0 | 0.3 | 0.0 | 73.0 | 7.885 | 133.57 | 347.95 | -1.39 | 38.32 |
| 311 | Off | MAP | None | 0.0 | 0.3 | 0.25 | 73.0 | 7.895 | 143.47 | 347.7 | 5.92 | 38.22 |
| 312 | Off | MAP | None | 0.0 | 0.3 | 0.5 | 73.0 | 7.905 | 154.92 | 347.4 | 14.38 | 38.1 |
| 313 | Off | MAP | None | 0.0 | 0.3 | 1.0 | 73.0 | 7.933 | 184.16 | 346.65 | 35.96 | 37.81 |
| 314 | Off | MAP | None | 0.25 | 0.0 | 1.0 | 73.0 | 5.579 | 133.99 | 251.72 | 0.0 | 0.0 |
| 315 | Off | MAP | None | 0.25 | 0.1 | 0.0 | 73.0 | 6.178 | 133.5 | 277.36 | -0.36 | 10.18 |
| 316 | Off | MAP | None | 0.25 | 0.1 | 0.25 | 73.0 | 6.181 | 136.58 | 277.3 | 1.94 | 10.16 |
| 317 | Off | MAP | None | 0.25 | 0.1 | 0.5 | 73.0 | 6.184 | 139.81 | 277.23 | 4.34 | 10.13 |
| 318 | Off | MAP | None | 0.25 | 0.1 | 1.0 | 73.0 | 6.191 | 146.72 | 277.09 | 9.5 | 10.08 |
| 319 | Off | MAP | None | 0.25 | 0.2 | 0.0 | 73.0 | 6.925 | 132.9 | 308.8 | -0.81 | 22.67 |
| 320 | Off | MAP | None | 0.25 | 0.2 | 0.25 | 73.0 | 6.931 | 139.18 | 308.66 | 3.87 | 22.62 |
| 321 | Off | MAP | None | 0.25 | 0.2 | 0.5 | 73.0 | 6.938 | 146.06 | 308.5 | 9.01 | 22.55 |
| 322 | Off | MAP | None | 0.25 | 0.2 | 1.0 | 73.0 | 6.953 | 162.01 | 308.14 | 20.91 | 22.41 |
| 323 | Off | MAP | None | 0.25 | 0.3 | 0.0 | 73.0 | 7.884 | 132.14 | 348.27 | -1.38 | 38.35 |
| 324 | Off | MAP | None | 0.25 | 0.3 | 0.25 | 73.0 | 7.893 | 141.73 | 348.02 | 5.78 | 38.26 |
| 325 | Off | MAP | None | 0.25 | 0.3 | 0.5 | 73.0 | 7.904 | 152.77 | 347.74 | 14.02 | 38.14 |
| 326 | Off | MAP | None | 0.25 | 0.3 | 1.0 | 73.0 | 7.93 | 180.68 | 347.02 | 34.85 | 37.86 |
| 327 | Off | MAP | None | 0.5 | 0.0 | 1.0 | 73.0 | 5.576 | 130.38 | 252.15 | 0.0 | 0.0 |
| 328 | Off | MAP | None | 0.5 | 0.1 | 0.0 | 73.0 | 6.175 | 129.91 | 277.87 | -0.36 | 10.2 |
| 329 | Off | MAP | None | 0.5 | 0.1 | 0.25 | 73.0 | 6.178 | 132.78 | 277.81 | 1.84 | 10.18 |
| 330 | Off | MAP | None | 0.5 | 0.1 | 0.5 | 73.0 | 6.18 | 135.77 | 277.75 | 4.14 | 10.15 |
| 331 | Off | MAP | None | 0.5 | 0.1 | 1.0 | 73.0 | 6.187 | 142.16 | 277.62 | 9.04 | 10.1 |
| 332 | Off | MAP | None | 0.5 | 0.2 | 0.0 | 73.0 | 6.922 | 129.33 | 309.42 | -0.8 | 22.71 |
| 333 | Off | MAP | None | 0.5 | 0.2 | 0.25 | 73.0 | 6.928 | 135.17 | 309.29 | 3.68 | 22.66 |
| 334 | Off | MAP | None | 0.5 | 0.2 | 0.5 | 73.0 | 6.934 | 141.54 | 309.14 | 8.56 | 22.6 |
| 335 | Off | MAP | None | 0.5 | 0.2 | 1.0 | 73.0 | 6.948 | 156.14 | 308.81 | 19.76 | 22.47 |
| 336 | Off | MAP | None | 0.5 | 0.3 | 0.0 | 73.0 | 7.881 | 128.61 | 349.05 | -1.36 | 38.43 |
| 337 | Off | MAP | None | 0.5 | 0.3 | 0.25 | 73.0 | 7.89 | 137.51 | 348.82 | 5.47 | 38.34 |
| 338 | Off | MAP | None | 0.5 | 0.3 | 0.5 | 73.0 | 7.9 | 147.68 | 348.56 | 13.27 | 38.24 |
| 339 | Off | MAP | None | 0.5 | 0.3 | 1.0 | 73.0 | 7.924 | 172.92 | 347.91 | 32.63 | 37.98 |
| 340 | Off | MAP | None | 0.75 | 0.0 | 1.0 | 73.0 | 5.554 | 110.31 | 250.62 | 0.0 | 0.0 |
| 341 | Off | MAP | None | 0.75 | 0.1 | 0.0 | 73.0 | 6.153 | 109.95 | 275.87 | -0.33 | 10.08 |
| 342 | Off | MAP | None | 0.75 | 0.1 | 0.25 | 73.0 | 6.155 | 111.83 | 275.84 | 1.38 | 10.06 |
| 343 | Off | MAP | None | 0.75 | 0.1 | 0.5 | 73.0 | 6.157 | 113.76 | 275.8 | 3.13 | 10.05 |
| 344 | Off | MAP | None | 0.75 | 0.1 | 1.0 | 73.0 | 6.161 | 117.81 | 275.72 | 6.8 | 10.01 |
| 345 | Off | MAP | None | 0.75 | 0.2 | 0.0 | 73.0 | 6.9 | 109.51 | 306.76 | -0.73 | 22.4 |
| 346 | Off | MAP | None | 0.75 | 0.2 | 0.25 | 73.0 | 6.904 | 113.31 | 306.68 | 2.72 | 22.37 |
| 347 | Off | MAP | None | 0.75 | 0.2 | 0.5 | 73.0 | 6.908 | 117.34 | 306.59 | 6.38 | 22.33 |
| 348 | Off | MAP | None | 0.75 | 0.2 | 1.0 | 73.0 | 6.916 | 126.21 | 306.39 | 14.41 | 22.25 |
| 349 | Off | MAP | None | 0.75 | 0.3 | 0.0 | 73.0 | 7.859 | 108.95 | 345.38 | -1.24 | 37.81 |
| 350 | Off | MAP | None | 0.75 | 0.3 | 0.25 | 73.0 | 7.864 | 114.71 | 345.24 | 3.99 | 37.76 |
| 351 | Off | MAP | None | 0.75 | 0.3 | 0.5 | 73.0 | 7.87 | 121.03 | 345.08 | 9.72 | 37.69 |

*S7D. Full lumped scenario sweep, continued*

| Row | HABR | Support | Pressor | $S$ | $d$ | $r$ | MAP | CO | LHA | RHA | ΔL % | ΔR % |
|---:|---|---|---|---:|---:|---:|---:|---:|---:|---:|---:|---:|
| 352 | Off | MAP | None | 0.75 | 0.3 | 1.0 | 73.0 | 7.884 | 135.62 | 344.71 | 22.94 | 37.54 |

The original row order is preserved. The CSV also records portal and combined flows, effective resistances and outlet pressures. Here Δ compares each flow with the corresponding compressed-only baseline.

**S7E. Resistance-to-diameter conversion for a cylindrical tube**

| Nominal resistance change % | Resistance ratio | Diameter ratio | Diameter increase % |
|---:|---:|---:|---:|
| 4.0 | 0.96 | 1.01026 | 1.03 |
| 10.0 | 0.9 | 1.02669 | 2.67 |
| 11.0 | 0.89 | 1.02956 | 2.96 |
| 18.6 | 0.814 | 1.05281 | 5.28 |
| 20.0 | 0.8 | 1.05737 | 5.74 |
| 23.0 | 0.77 | 1.06752 | 6.75 |
| 26.0 | 0.74 | 1.07818 | 7.82 |
| 29.0 | 0.71 | 1.0894 | 8.94 |
| 30.0 | 0.7 | 1.09327 | 9.33 |

**S7F. Illustrative local contact pressures**

| Contact area ($cm^2$) | Pressure (mm Hg) | At force −1 SD | At force +1 SD |
|---:|---:|---:|---:|
| 8 | 45.5 | 39.6 | 51.4 |
| 10 | 36.4 | 31.7 | 41.1 |
| 12 | 30.3 | 26.4 | 34.3 |
| 25 | 14.6 | 12.7 | 16.4 |
| 30 | 12.1 | 10.6 | 13.7 |
| 35 | 10.4 | 9.0 | 11.7 |

Contact areas are assumptions. The ex vivo retraction force is from porcine tissue. Distributed abdominal pressure and local contact pressure are different loading conditions.

#### Cleaned HiRID sensitivity analysis

**Table S8.** Cleaned HiRID analysis: remifentanil-only versus fentanyl-infusion-only patients and new-onset aminotransferase elevation.

| Endpoint | Window | Model | $n$ remi/fent | Events remi/fent | Mortality, % remi/fent | Adjusted OR (95% CI) | $P$ |
|---|---|---|---|---|---|---|---|
| ALT | Stop-anchored | Baseline-adjusted (age, sex, baseline, norepinephrine, hypotension) | 41/213 | 7/49 | 9.8/32.4 | 1.026 (0.392–2.686) | 0.958 |
| ALT | Stop-anchored | Full adjustment (adds infusion duration, lactate) | 37/213 | 7/49 | 10.8/32.4 | 3.087 (1.006–9.470) | 0.049 |
| ALT | Stop-anchored | Overlap-weighted | 37/213 | 7/49 | 10.8/32.4 | 2.136 (0.421–10.850) | 0.360 |
| ALT | Stop-anchored | Full adjustment, lactate $\leq 3$ | 32/156 | 7/34 | 12.5/25.0 | 4.410 (1.262–15.411) | 0.020 |
| ALT | Stop-anchored | Full adjustment, lactate $\leq 3$ and infusion $\leq 48$ h | 27/60 | 5/4 | 11.1/21.7 | 5.140 (0.701–37.714) | 0.107 |
| ALT | Stop-anchored | Within remifentanil, per $\ln(1+\mathrm{mg})$, unadjusted | 41/0 | 7 | – | 1.401 (0.718–2.730) | 0.323 |
| ALT | Stop-anchored | Within remifentanil, adjusted for age and baseline | 41/0 | 7 | – | 1.473 (0.707–3.072) | 0.301 |
| ALT | Stop-anchored | Within remifentanil, adds infusion duration | 41/0 | 7 | – | 0.254 (0.033–1.959) | 0.189 |
| ALT | Fixed 72 h | Baseline-adjusted (age, sex, baseline, norepinephrine, hypotension) | 38/205 | 5/24 | 7.9/32.2 | 1.973 (0.598–6.509) | 0.265 |
| ALT | Fixed 72 h | Full adjustment (adds infusion duration, lactate) | 34/205 | 5/24 | 8.8/32.2 | 3.705 (0.961–14.286) | 0.057 |
| ALT | Fixed 72 h | Overlap-weighted | 34/205 | 5/24 | 8.8/32.2 | 2.248 (0.299–16.881) | 0.431 |
| ALT | Fixed 72 h | Full adjustment, lactate $\leq 3$ | 29/150 | 5/15 | 10.3/24.7 | 6.331 (1.214–33.018) | 0.029 |
| ALT | Fixed 72 h | Full adjustment, lactate $\leq 3$ and infusion $\leq 48$ h | 26/59 | 4/3 | 11.5/22.0 | unstable fit (non-convergent) | – |
| ALT | Fixed 72 h | Within remifentanil, per $\ln(1+\mathrm{mg})$, unadjusted | 38/0 | 5 | – | 1.492 (0.636–3.497) | 0.357 |
| ALT | Fixed 72 h | Within remifentanil, adjusted for age and baseline | 38/0 | 5 | – | 3.085 (0.614–15.507) | 0.171 |
| ALT | Fixed 72 h | Within remifentanil, adds infusion duration | 38/0 | 5 | – | 3.445 (0.160–74.215) | 0.430 |
| ALT or AST | Stop-anchored | Baseline-adjusted (age, sex, baseline, norepinephrine, hypotension) | 43/222 | 9/68 | 9.3/32.9 | 0.960 (0.404–2.279) | 0.925 |
| ALT or AST | Stop-anchored | Full adjustment (adds infusion duration, lactate) | 39/222 | 9/68 | 10.3/32.9 | 2.296 (0.855–6.161) | 0.099 |
| ALT or AST | Stop-anchored | Overlap-weighted | 39/222 | 9/68 | 10.3/32.9 | 1.725 (0.448–6.643) | 0.428 |

*Table S8, continued*

| Endpoint | Window | Model | *n* remi/fent | Events remi/fent | Mortality, % remi/fent | Adjusted OR (95% CI) | *P* |
|---|---|---|---|---|---|---|---|
| ALT or AST | Stop-anchored | Full adjustment, lactate $\leq 3$ | 34/164 | 9/44 | 11.8/26.2 | 3.462 (1.165–10.290) | 0.025 |
| ALT or AST | Stop-anchored | Full adjustment, lactate $\leq 3$ and infusion $\leq 48$ h | 28/63 | 5/9 | 10.7/22.2 | 1.613 (0.414–6.293) | 0.491 |
| ALT or AST | Stop-anchored | Within remifentanil, per $\ln(1+\text{mg})$, unadjusted | 43/0 | 9 | – | 2.156 (1.090–4.266) | 0.027 |
| ALT or AST | Stop-anchored | Within remifentanil, adjusted for age and baseline | 43/0 | 9 | – | 2.219 (1.092–4.508) | 0.028 |
| ALT or AST | Stop-anchored | Within remifentanil, adds infusion duration | 43/0 | 9 | – | 0.771 (0.186–3.205) | 0.721 |
| ALT or AST | Fixed 72 h | Baseline-adjusted (age, sex, baseline, norepinephrine, hypotension) | 40/214 | 6/37 | 7.5/32.7 | 1.266 (0.447–3.580) | 0.657 |
| ALT or AST | Fixed 72 h | Full adjustment (adds infusion duration, lactate) | 36/214 | 6/37 | 8.3/32.7 | 1.996 (0.635–6.276) | 0.237 |
| ALT or AST | Fixed 72 h | Overlap-weighted | 36/214 | 6/37 | 8.3/32.7 | 1.388 (0.279–6.895) | 0.689 |
| ALT or AST | Fixed 72 h | Full adjustment, lactate $\leq 3$ | 31/158 | 6/20 | 9.7/25.9 | 3.177 (0.858–11.759) | 0.083 |
| ALT or AST | Fixed 72 h | Full adjustment, lactate $\leq 3$ and infusion $\leq 48$ h | 27/62 | 4/7 | 11.1/22.6 | 1.247 (0.258–6.017) | 0.783 |
| ALT or AST | Fixed 72 h | Within remifentanil, per $\ln(1+\text{mg})$, unadjusted | 40/0 | 6 | – | 1.777 (0.797–3.962) | 0.160 |
| ALT or AST | Fixed 72 h | Within remifentanil, adjusted for age and baseline | 40/0 | 6 | – | 1.772 (0.727–4.319) | 0.208 |
| ALT or AST | Fixed 72 h | Within remifentanil, adds infusion duration | 40/0 | 6 | – | 0.746 (0.106–5.248) | 0.768 |

Models with endpoint ALT use baseline ALT at most 80 $\text{U L}^{-1}$; the ALT-or-AST endpoint requires at most 80 $\text{U L}^{-1}$ for each contributing marker. Mortality is crude hospital mortality in the model sample. After overlap weighting, weighted mortality was 13.3% versus 27.1% (ALT, stop-anchored), 10.5% versus 27.1% (ALT, fixed), 12.7% versus 26.7% (ALT or AST, stop-anchored) and 9.9% versus 26.7% (ALT or AST, fixed) for remifentanil versus fentanyl. Bootstrap 95% intervals for the overlap-weighted estimates were 0.56–6.77 (ALT, stop-anchored), 0.45–8.71 (ALT, fixed), 0.57–4.32 (ALT or AST, stop-anchored) and 0.34–4.38 (ALT or AST, fixed). Within-remifentanil rows have 5 to 9 events; adding infusion duration moves the estimate below 1 in three of the four endpoint and window combinations. ALT, alanine aminotransferase; AST, aspartate aminotransferase; OR, odds ratio.

**S8B. Standardized mean differences (remifentanil minus fentanyl), ALT endpoint**

| | Stop-anchored before | Stop-anchored after | Fixed before | Fixed after |
|---|---:|---:|---:|---:|
| Age | 0.38 | -0.00 | 0.37 | -0.00 |
| Male sex | -0.02 | -0.00 | -0.01 | -0.00 |
| Log baseline value | 0.28 | -0.00 | 0.28 | -0.00 |
| Log norepinephrine dose | -0.49 | -0.00 | -0.51 | -0.00 |
| Log hypotension burden | -0.85 | -0.00 | -0.88 | -0.00 |
| Log infusion duration | -1.40 | -0.00 | -1.57 | -0.00 |
| Log maximum lactate | -0.70 | 0.00 | -0.71 | 0.00 |
| Maximum lactate (raw) | -0.61 | -0.06 | -0.61 | -0.07 |
| Infusion duration (raw) | -1.02 | -0.06 | -1.06 | -0.08 |
| Hospital death (excluded from propensity model) | -0.54 | -0.35 | -0.60 | -0.44 |

Weights balance the seven modeled covariates; raw lactate and infusion duration remain imbalanced after weighting, and hospital death was not part of the weights.

#### Parameter provenance and evidence grades

**Table S9.** Parameters, sources, evidence grades, and extrapolation limits for the pharmacokinetic and flow models.

| Parameter | Value | Source | Grade | Limit |
|---|---|---|---|---|
| Remifentanil free fraction | 0.30 | ULTIVA label (about 70% protein bound) | B | Label value, not measured in this cohort |
| Clinical free concentration | 4.95 and 11.37 nM (median), 7.77 and 14.69 nM (90th percentile), infusion end and bolus peak | Eleveld remifentanil pharmacokinetic model (2017) applied to local infusion regimens | E | Model prediction, no plasma measurements |
| Smooth muscle CaV1.2 inhibition | 1.21, 4.84, 19.4 nM inhibit 19.87%, 30.81%, 47.37%; $IC_{50}$ 38.9 nM | Hu 2008, isolated human mesenteric arterial cells | C | Mesenteric, not hepatic, artery |
| Systemic resistance fall $d$ | 10% to 30% | Ouattara 2004 (total artificial heart; 4% to 26% fall at 0.10–1.00 $\mu g\,kg^{-1}\,min^{-1}$, 29% in 7 patients without norepinephrine); Noseir 2003 (forearm, derived 18.6%); Unlugenc 2007 (umbilical arterial rings, approximate from figure) | B/C | Derived from systemic/peripheral human vasodilation studies; no direct hepatic arterial dose–resistance curve exists |
| Resistance fall and diameter | $d$ = 10%, 20%, 30% gives diameter +2.7%, +5.7%, +9.3% | Poiseuille relation $R \propto D^{-4}$ | Theory | Rigid circular tube |
| Intra-abdominal pressure and hepatic arterial flow | 10, 20, 30, 40 mm Hg gives 60.9%, 45.4%, 33.3%, 30.1% of baseline | Diebel 1992, anesthetized pigs ($n = 5$) | D | Steatosis status unreported |
| Pneumoperitoneum and portal flow | 990 to 568 and 440 $mL\,min^{-1}$ | Jakimowicz 1998, human laparoscopic cholecystectomy, abstract data | A/B | Abstract reports falls of 37% and 53%; group means imply 42.6% and 55.6% |
| Pneumoperitoneum and hepatic microcirculation | 39% fall from 10 to 15 mm Hg | Schilling 1997, humans ($n = 18$), abstract | A/B | Abstract only |
| Retractor force | $4.85 \pm 0.63$ N | Aldeghaither 2016, ex vivo porcine gallbladder exposure | D | Order of magnitude only; contact area assumed; no fitted map from $S$ to pressure |
| Arterial buffer response gain | +29.8% hepatic artery flow after portal occlusion | Jakab 1996, human intraoperative | A | Steady state; no within-cycle adenosine dynamics |
| Norepinephrine vasoconstriction | Fitted to step T2 (MAP 84 mm Hg, hepatic artery 293.4 $mL\,min^{-1}$) | van Limmen 2022 (28 patients) | A | Absolute flow assumes body surface area 1.8 $m^2$ |
| Held-out validation | Step T3 dose ratio 0.101/0.060: predicted 259.08 versus measured 255.6 $mL\,min^{-1}$ (1.36%) | van Limmen 2022 | A | Same cohort, different dose step |

*Table S9, continued*

| Parameter | Value | Source | Grade | Limit |
| --- | --- | --- | --- | --- |
| Baseline anchors | MAP 73 mm Hg, cardiac output 5.58 L $min^{-1}$, hepatic artery 387 and portal vein 599 mL $min^{-1}$ | van Limmen 2022, step T1 | A | – |
| Three-dimensional geometry | Proper hepatic artery 2.93, left 2.35, right 2.92 mm; planar 90-degree Y; area loss $S$ 0 to 0.75 | Anatomically representative | E | Not patient-specific; rigid wall |
| Numerical verification | Poiseuille maximum flow error 0.527%; finest grid 3,038,108 nodes, left flow GCI 0.166% | This study | – | GCI applies to flow; pressure drop and shear vary by 1.5% to 3.1% across grids |
| SimVascular cross-check | svZeroDSolver v3.2 against the lumped network: maximum relative difference 0.301% | This study | – | Zero-dimensional network only |
| Lumped scenario sweep | 352 scenarios: left flow below the compressed baseline in 209, above in 127, unchanged in 16 | This study | E | Scenario results, not drug effects |

Evidence grade: A, direct human measurement in the same organ and setting; B, human, other vascular bed; C, isolated human tissue; D, animal; E, assumed scenario. GCI, grid convergence index; MAP, mean arterial pressure.

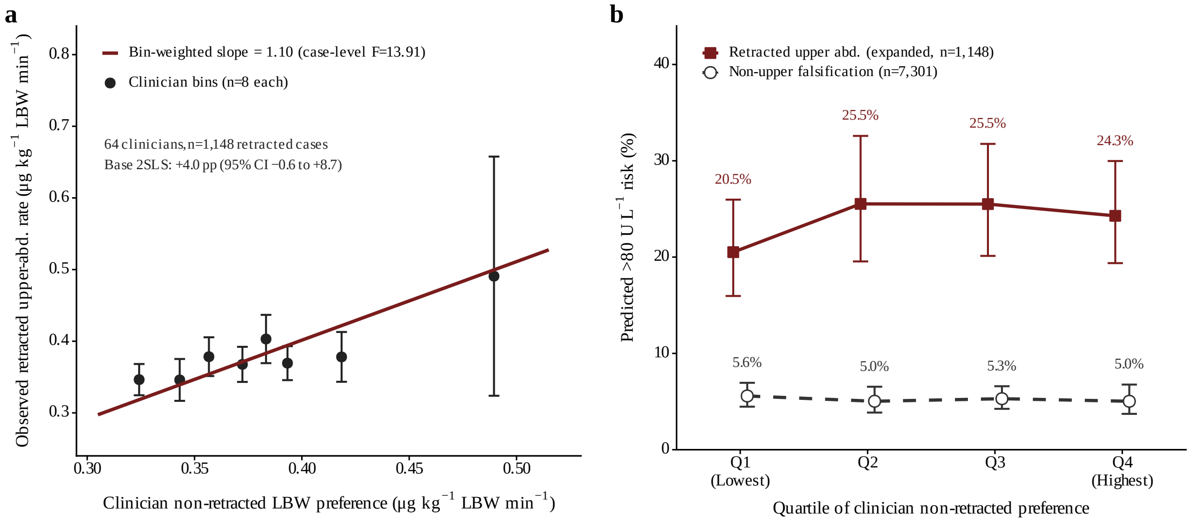


**Fig. S1.** Clinician prescribing preference and case-level infusion-rate exposure across 64 anesthetists ($n = 1{,}148$ retracted upper-abdominal patients). **a** Mean non-retracted exposure plotted against observed retracted upper-abdominal infusion rate across eight bins, with the case-weighted bin-fit slope (1.10; patient-level covariate-adjusted first-stage slope 1.0812, $F = 13.91$) and base two-stage least squares estimate per 0.1 $\mu g\,kg^{-1}\,min^{-1}$ on the LBW scale. **b** Predicted risk by preference quartile from separate logistic models in retracted upper-abdominal surgery and the non-upper-abdominal falsification cohort ($n = 7{,}301$). Error bars are clinician-clustered 95% confidence intervals. LBW, lean body weight; pp, percentage points.

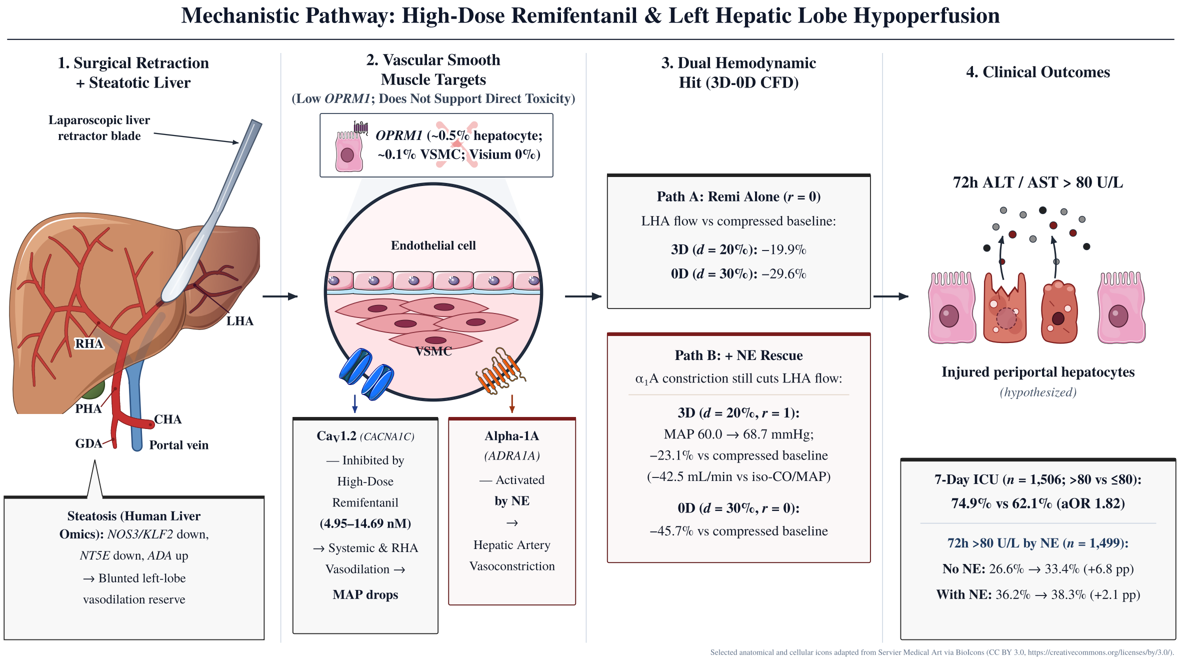



**Fig. S2.** Proposed conditional sequence linking upper-abdominal left-lobe retraction, high lean-body-weight-normalized remifentanil exposure, parallel-circuit flow steal, and left lobe hypoperfusion. Observed 7-day ICU comparisons cover all $n = 1{,}506$ retracted upper-abdominal cases, whereas norepinephrine-stratified crude 72 h enzyme incidence rates ($\leq 0.362$ to $>0.362\ \mu g\,kg^{-1}\,min^{-1}$ LBW; interaction $P = 0.237$) reflect the $n = 1{,}499$ cases with complete infusion duration. Regional flow reductions are shown separately for the 3D ($d = 20\%$) and lumped 0D ($d = 30\%$) calibrated scenarios relative to the compressed baseline (plus the flow difference relative to the matched iso-CO/MAP control in 3D), and periportal hepatocyte injury represents the hypothesized downstream step. ALT, alanine aminotransferase; AST, aspartate aminotransferase; CHA, common hepatic artery; CO, cardiac output; GDA, gastroduodenal artery; LBW, lean body weight; LHA and RHA, left and right hepatic arteries; MAP, mean arterial pressure; NE, norepinephrine; PHA, proper hepatic artery; PV, portal vein; VSMC, vascular smooth muscle cell. Selected anatomical and cellular icons (`liver`, `cell-1`, `epithelium-squamos`, `channel-membrane-blue`, and `7helix-receptor-membrane`) were adapted from Servier Medical Art through BioIcons under CC BY 3.0 (`https://creativecommons.org/licenses/by/3.0/`).
